# A Single High Dose of Psilocybin Increased Opioid Abstinence but Not Buprenorphine Adherence in Patients With Opioid Use Disorder: A Bayesian Sequential, Double-Blind Randomized Controlled Trial

**DOI:** 10.64898/2026.12.18.26370893

**Authors:** Sandeep M. Nayak, Bilal A. Bari, Julianna Smith, Elena Kilby, Matthew Nielsen, Nathan D. Sepeda, Timur Suhail-Sindhu, Andrew Gaddis, Kristy Arthur, Tess A. Richardson, David B. Yaden, Frederick S. Barrett

## Abstract

**Importance:** Opioid use disorder (OUD) affects an estimated 4.8 million people in the US. Buprenorphine is effective, adherence is poor, and outcomes after discontinuation are poor. Whether psilocybin as an adjunct to buprenorphine can promote opioid abstinence is unknown.

**Objective:** To determine whether a single 30 mg dose of psilocybin, compared with 1 mg control, as an adjunct to buprenorphine treatment increases opioid abstinence at 8 weeks after blinded intervention (prespecified hypothesis: 30 mg will be superior to 1 mg).

**Design, Setting, and Participants:** A double-blind randomized clinical trial with a Bayesian sequential design (efficacy threshold, Bayes factor [BF_10_] > 6; first analysis at 20 participants and every 10 thereafter to max 90) was conducted at a single academic medical center (Johns Hopkins) from 8 February 2024 to 10 November 2026. Participants were adults with OUD newly initiated on outpatient buprenorphine (mean age, 45.4 years; 30% women; 50% White; 55% income <$20,000; 95% fentanyl use). Of 1,002 contacted, 127 consented, 48 enrolled, and 22 were randomized; 20 reached week 8 and per the Bayesian sequential design, these participants were analyzed.

**Interventions:** One psilocybin session (30 mg or 1 mg), each with identical preparation and support.

**Main Outcomes and Measures:** The main outcomes were abstinence from non-buprenorphine opioids in weeks 5–8 after blinded intervention, verified by urine toxicology and timeline followback (missing data counted as not abstinent), and buprenorphine adherence.

**Results:** The trial reached the stopping criteria for efficacy at the first planned interim analysis. Of 20 participants analyzed (11 at 30 mg, 9 at 1 mg), 6 of 11 (55%) in the 30 mg group and 1 of 9 (11%) in the 1 mg group were abstinent at 8 weeks post-intervention (posterior difference, 36 percentage points; 89% credible interval [CrI], 9 to 63; posterior probability of benefit, 97%; BF_10_ = 6.9) There was evidence that 30 mg did not increase buprenorphine adherence (18% vs 33%; difference, −13 percentage points; 89% CrI, −41 to 16; BF_10_ = 0.28). Sixty percent guessed their allocation correctly. No serious adverse events were attributed to the intervention.

**Conclusions and Relevance:** In this small randomized clinical trial, a single dose of 30 mg psilocybin after initiation of buprenorphine produced greater opioid abstinence at 8 weeks post-intervention than 1 mg. Limitations include small size and a wide credible interval. However, the posterior probability of benefit justifies a larger trial.

**Trial Registration:** ClinicalTrials.gov Identifier: NCT06067737

## Introduction

Opioid Use Disorder (OUD) affects an estimated 4.8 million Americans aged 12 or older (Substance Abuse and Mental Health Services Administration, 2025) in 2024, and opioids were involved in nearly 80,000 of the 105,000 US drug overdose deaths in 2023 (Garnett & Miniño, 2024). Although provisional data show deaths declining to about 45,000 opioid-involved deaths in 2025, this remains well above pre-epidemic levels (National Center for Health Statistics, 2026). The most effective pharmacologic treatments for OUD are the opioid agonist treatments methadone and buprenorphine. They reduce relapse, craving and overdose, and improve health and social outcomes (Mattick et al., 2014; Wakeman et al., 2020). Despite its efficacy, many patients taking buprenorphine want to stop it (Gryczynski et al., 2014; Stein et al., 2019; Wyse et al., 2023), most discontinue by 6 months (Chambers et al., 2023; Kennedy et al., 2022), and outcomes after discontinuation are poor, with high rates of relapse, overdose, and emergency department visits (Williams et al., 2020). Moreover, half of patients seeking OUD treatment are not interested in medications to treat it (Bailey et al., 2013; Stein et al., 2015).

Fentanyl has further complicated treatment with buprenorphine, due to its potency and long persistence in tissue (Martinez et al., 2025). Of 251 patients treated with buprenorphine, only 47% (119/251) were demonstrably abstinent at 3 months and 30% (75/251) at 6 months, and abstinence rates were even lower in patients positive for fentanyl: 19% (9/48) at 3 months and 13% (6/48) at 6 months (Wakeman et al., 2019). In a randomized trial of buprenorphine for OUD, patients with baseline fentanyl use receiving sublingual buprenorphine-naloxone only had opioid-negative urine samples at 20–30% of weekly visits during the first 3 months of treatment (Nunes et al., 2024). Use of other drugs is common during treatment (Sullivan et al., 2010). Notably, cocaine positive urine toxicology at baseline has predicted earlier dropout in buprenorphine treatment studies (Gryczynski et al., 2014).

Psilocybin has shown promise across a range of psychiatric conditions, including depression (Goodwin et al., 2022; Raison et al., 2023; Rotz et al., 2023; Singleton et al., 2026) and substance use disorders. Randomized trials of psilocybin therapy in alcohol use disorder found reductions in drinking (Bogenschutz et al., 2022; Luquiens et al., 2025) (though see Rieser et al. (2025) for counter-evidence), an open-label randomized trial of psilocybin versus nicotine replacement found enduring improvements in tobacco abstinence at 12 months (Johnson et al., 2017), and a randomized trial in cocaine use disorder found more abstinent days and a greater likelihood of complete abstinence after treatment with psilocybin than with active placebo (Hendricks et al., 2026). Earlier studies of the related psychedelic LSD appeared to show benefit for alcohol use disorder, albeit with substantial methodological variability (Krebs & Johansen, 2012).

To our knowledge, no randomized trial of psilocybin for OUD has been reported. Nicholas et al. (2023) dosed two adults stabilized on buprenorphine for at least 6 months with two psilocybin sessions (25 mg, then 25 or 50 mg), with no major adverse events nor evidence that buprenorphine interfered with psilocybin.

Savage et al. (1973) randomized 74 incarcerated “narcotic (heroin) addicts”, paroled on the condition that they take part in an LSD study, to a single high dose of LSD (300 to 450 mcg) plus roughly 24 hours of preparatory psychotherapy within a five-week residential program, or to treatment as usual in an outpatient program. Abstinence in the LSD group was 32% at 6 months versus 8% in the control group, and 25% at 12 months versus 5.5%.

Psilocybin’s efficacy in OUD, particularly in the setting of treatment with buprenorphine, is unknown, complicating the design of a fixed-sample size frequentist study. We therefore used a Bayesian sequential design with an open-ended sample size (20–90) and interim analyses for efficacy and futility. Such a design is efficient, allowing earlier stopping when effects are large, continued enrollment when results are uncertain (Moerbeek, 2021; Wagenmakers et al., 2012), and stopping for futility, while still allowing adequate error control. The design is consistent with FDA’s January 2026 draft guidance on Bayesian methodology (U.S. Food and Drug Administration, 2026), including prior selection, stopping rules and success criteria at each interim analysis, and evaluation of operating characteristics, including type I error, by simulation. Bayesian sequential designs allow smaller sample sizes on average than fixed-sample frequentist designs while maintaining comparable error rates (Schönbrodt et al., 2017; Schönbrodt & Wagenmakers, 2018).

We present here the first controlled trial of a psychedelic for OUD in a half century.

## Methods

### Trial design

This was a single-site, randomized, double-blind trial comparing a single dose of 30 mg psilocybin with 1 mg psilocybin, as an adjunct to outpatient treatment with buprenorphine, in adults with opioid use disorder (ClinicalTrials.gov NCT06067737). Participants who met initial eligibility criteria during a phone pre-screen were invited to an in-person consent and screening visit. Those not already taking buprenorphine started induction 1–2 weeks after screening. Participants then attended 2–4 preparation sessions with two facilitators, at least one a licensed mental health practitioner; the baseline visit was the first preparation session. Participants were randomized 1:1 after the final preparation session and received a single dose of psilocybin (30 mg or 1 mg) in a monitored dosing session lasting 6 hours, consistent with best practices for research administration of psychedelics (Johnson et al., 2008). Participants could not drive afterward and were discharged with a trusted contact or by ride-share. Follow-up visits, with urine drug testing and questionnaires, took place on day 1 and at weeks 1, 2, 4, 6 and 8, and again at 3, 6 and 12 months post-dosing. Participants also met with facilitators on day 1, and weeks 1, 2 and 4 post-dosing to discuss content from the session. All participants received identical psychological support with buprenorphine-specific counseling, including psychoeducation about buprenorphine and OUD, across preparation and follow-up visits. The primary outcome of non-buprenorphine opioid abstinence as verified by urine toxicology was assessed at week 8. Participants were required to be stably maintained on buprenorphine in order to proceed to psilocybin dosing; afterward they were encouraged to continue buprenorphine treatment but could choose to discontinue.

### Participants

Participants were aged 21–70 years, met DSM-5 criteria for OUD, and newly initiated on buprenorphine (started within the past 3 weeks) or willing to start it. A later amendment also allowed people taking buprenorphine for any duration with ongoing illicit opioid use (one participant was enrolled under this eligibility criterion). Exclusions included lack of stable housing; significant cardiovascular disease; blood pressure >160 mm Hg systolic or 100 mm Hg diastolic; epilepsy; current antipsychotic, MAO inhibitor, methadone, or naltrexone use; antidepressants other than SSRIs, SNRIs, or bupropion (one participant was maintained on an SNRI); a personal history of psychotic disorder or bipolar I or II disorder, or a first-degree relative with psychosis or bipolar I disorder; and clinically significant laboratory abnormalities (see supplementary protocol). Participants were recruited by word of mouth, physical flyers, social media posts, clinic referrals, and snowball sampling (enrolled participants were paid $50 for each successfully enrolled referral).

### Measures

Outcomes and analyses were defined before study initiation (see supplementary protocols, first and last versions) and were preregistered at ClinicalTrials.gov (NCT06067737).

### Primary outcome

Following guidance from the FDA on outcome selection, the primary outcome measure was non-buprenorphine opioid abstinence as verified by urine toxicology at each visit and Timeline Followback (TLFB) from weeks 5–8 after dosing (U.S. Food and Drug Administration, 2020). We refer to this as the “week 8 timepoint” throughout. Missing or conflicting values (i.e., self-reported abstinence but positive toxicology) were presumed positive (Ren et al., 2023). We used abstinence as the outcome of choice for interim analyses and the stopping rule (see below).

Co-primary outcomes were buprenorphine adherence, defined as buprenorphine-positive urine toxicology at every follow-up visit (day 1 and weeks 1, 2, 4, 6 and 8) and buprenorphine taken on every day from the day after dosing to week 8 on the TLFB; the number of days of illicit opioid use over the 8 weeks after dosing from TLFB self-report; and the number of urine toxicologies negative for opioids (opiates, fentanyl and oxycodone) at the visits from the day after dosing through week 8. TLFB days with no data were counted as days of use. For buprenorphine adherence, a missing urine or TLFB day counted as not adherent; a shorter window (weeks 5 to 8) is reported in Supplementary Table S2.

### Secondary outcomes

Secondary outcomes included measures of well-being, sleep quality, opioid craving, and abstinence outcomes equivalent to the primary outcomes (abstinence, days of use, and negative urines weeks 5-8 post-dosing) for other drugs, including benzodiazepines and cocaine (assessed with TLFB and urine toxicology), alcohol, and nicotine (assessed with TLFB). Wellbeing was measured using the World Health Organization Quality of Life-BREF (WHOQOL-BREF). This 26 item scale assesses several domains of life quality including social, physical, financial domains and is the most commonly used measure to assess quality of life in individuals with substance use disorders (Group et al., 1998). The WHOQOL-BREF was assessed at baseline and weeks 1-8 post-dose visits. Opioid craving was assessed using the Opioid Craving Scale. This is a brief 3-item questionnaire that assesses craving for opioids and predicts opioid use (McHugh et al., 2014). It was administered from final preparation visit through 8 weeks after dosing. Sleep was assessed using the Pittsburgh Sleep Quality Index (PSQI). The PSQI measures sleep quality in clinical populations and is widely used in clinical research (Buysse et al., 1989). Its 19 self-rated items are combined into seven component scores that sum to a global score from 0 to 21, with higher scores indicating worse sleep. The PSQI was administered at final preparation visit and 4-, 6, and 8-week post-dose visits. Daily buprenorphine dose (mg) was recorded on the TLFB, with Zubsolv doses converted to generic buprenorphine equivalents (Zubsolv 5.7 mg = 8 mg).

### Acute effects measures

Three standardized self-report questionnaires were administered 6 hours after psilocybin administration to characterize common psychedelic-related acute subjective effects encountered during the dosing session. The Mystical Experience Questionnaire (MEQ-30) is a 30-item scale characterizing four dimensions of potentially unique subjective effects of psychedelics including as feelings of unity (non-differentiation between self and other), positive affect, a breakdown of a typical linear sense of time and space, and ineffability (Barrett et al., 2015; MacLean et al., 2012). The Challenging Experience Questionnaire (CEQ) is a 26-item instrument assessing challenging emotional, psychological, and physiological effects that can occur during altered states of consciousness, in seven subscales (fear, grief, physical distress, insanity, isolation, death and paranoia) (Barrett et al., 2016). The Psychological Insight Questionnaire (PIQ) is a 23-item instrument assessing psychological insights experienced during a psychedelic session, with higher total scores indicating more insight (Davis et al., 2021). Items in each measure were rated for maximum intensity encountered during the dosing session on a unipolar Likert-type scale from 0 (none, not at all) to 5 (extreme, more than ever before in my life and stronger than 4). MEQ-30 and CEQ total scores were expressed as a percentage of the maximum possible score. PIQ scores were expressed as the mean item score (range 0 to 5).

### Expectancy and blind assessment

Before and after dosing, participants rated their expected improvement with two items derived from the Credibility and Expectancy Questionnaire (Devilly & Borkovec, 2000). Each asked how much improvement in their opioid use disorder they thought would occur if they received psilocybin and buprenorphine during the study (separate questions for high vs low psilocybin) on a 0 to 100 visual analog scale (VAS). Expectancy questions were completed at baseline (initial preparation) visit. At the end of the dosing session, participants guessed whether they had received a ‘high dose’, ‘low dose’, or ‘don’t know’, and confidence on a VAS ranging from - 50 (sure low dose) to +50 (sure high dose). At the next-day integration visit after dosing, participants rated how much improvement they thought would occur as a result of the intervention they received using a 0 to 100 VAS.

### Participant compensation

Participants were paid $30 each for screening and baseline visits, and $150 for the dosing session. Participants were also paid for each urine sample, with payment increasing consecutively: $25 for the first, $30 for the second, $35 for the third, $40 for the fourth, and $100 for each of the later samples (up to $330). Payment did not depend on the result. The study also paid for transportation, and buprenorphine costs. Participants who referred a participant who was subsequently enrolled were paid $50

### Statistical analysis

The trial used a Bayesian sequential design (Schönbrodt et al., 2017). Primary and secondary outcomes of abstinence at 8 weeks were analyzed with a Bayesian logistic regression of the following form:

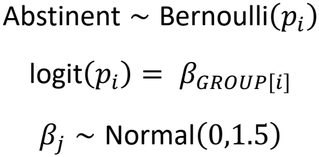

Power analysis and prior simulations were performed separately by author SMN using the *rethinking* package (McElreath, 2020) and by author BAB using the *brms* package (Bürkner, 2018), both wrappers for the probabilistic programming language Stan, and compared to confirm results. See supplement for details of power analysis and justification of the priors, including prior predictive simulations (Supplementary Figure S3) and sensitivity of the result to the prior (Supplementary Table S1).

Count outcomes (days of use per 30 days, negative urines out of 6, heavy drinking days and cigarettes per day) are summarized as medians with interquartile ranges, and the difference between groups (30 mg minus 1 mg) as a mean difference with a percentile bootstrap 95% confidence interval (10,000 resamples). Abstinence from other substances used the same Bayesian logistic model as the primary outcome, among participants who reported use of the substance.

Questionnaire totals (MEQ-30, CEQ and PIQ) are summarized as means with standard deviations, and the difference between groups (30 mg minus 1 mg) as a mean difference with a Welch 95% confidence interval and as Cohen’s d (pooled standard deviation) with an approximate 95% confidence interval.

### Hypothesis testing and Sequential Bayes Factor design

We used Bayesian methods to assess the evidence for the hypothesis that high-dose psilocybin (30 mg) is more effective than low dose (1 mg) in terms of abstinence rates. Bayesian hypothesis testing using Bayes factors (BF) allows us to quantify the degree of support for one hypothesis (H_1_, the “experimental” hypothesis) relative to an opposing hypothesis (H_0_, the “null” hypothesis). This approach has the advantage of being able to distinguish between true null results and underpowered studies, which is not possible using frequentist p-values alone.

In this case, our experimental hypothesis is that psilocybin is superior to placebo in terms of abstinence rates, while the null hypothesis is that there is no difference between the two treatments. This can be expressed mathematically as follows:

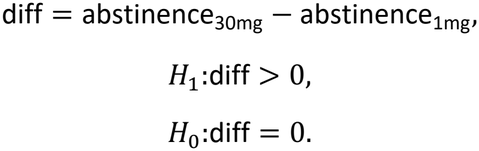

To evaluate the strength of the evidence for each hypothesis, we use the Bayes factor (BF_10_). This is calculated using the following formula:

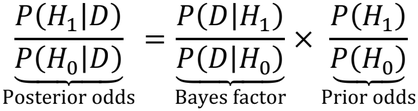

where the first term is the posterior odds, the second term is the Bayes factor (BF_10_), and the third term is the prior odds. The prior odds can be interpreted as “the odds of H_1_ prior to seeing the data”. The posterior odds can be interpreted as “the odds of H_1_ after seeing the data”. Greater values of the prior and posterior odds reflect greater plausibility of H_1_ under the prior and posterior distributions, respectively. The Bayes factor is the ratio of these odds, calculated by dividing the posterior odds by the prior odds:

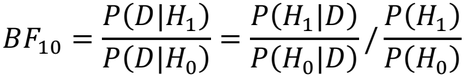

Values of BF_10_ greater than 1 indicate more support for H_1_, while values between 0 and 1 indicate more support for H_0_. For example, a BF_10_ of 5 means that the data are 5 times more likely under H_1_ than under H_0_. BF_10_ can be inverted (1/BF_10_) and interpreted similarly as evidence for H_0_ which is called BF_01_.

This trial used a Bayesian sequential design with a minimum sample size of 20 participants and a maximum of 90. A minimum sample size is required as BF calculations can be noisy with a small sample size. A Bayesian sequential trial is particularly useful when there is limited prior information about the expected effect size. This approach does not rely on a fixed sample size that is based on an assumed true effect size, and instead allows for flexible data collection until a specified level of evidence is reached. (Schönbrodt et al., 2017; Schönbrodt & Wagenmakers, 2018; Wagenmakers et al., 2012) This method allows for continued data collection if results are uncertain, as well as the possibility of ending the trial early with smaller sample sizes when effects are larger than expected. (Moerbeek, 2021)

Per our prespecified Bayesian sequential design protocol, we calculated the BF for the hypothesis that psilocybin is superior to placebo at 20 participants. We formulated our stopping rule as follows: if BF_10_ > 6 (data are 6 times more likely under H1 than under H0), then H_1_ is accepted and the trial is stopped for efficacy; If BF_10_ < 1/6 (data are 6 times more likely under H0 than under H1), then H_0_ is accepted and the trial is stopped for futility. Bayes factors between 1/2 < BF_10_ < 2, are considered indeterminate, suggesting insufficient data to support either H_1_ nor H_0_ and more data collection is required. Additional interim analyses were planned at every subsequent 10 participants (e.g. 30, 40, etc.) until a stopping criterion was encountered. The maximum sample size of 90 was chosen due to resource constraints. The power analysis is described below.

Unblinded pharmacy staff sent de-identified, unblinded outcome data to BAB who performed interim analyses. BAB was otherwise uninvolved in day-to-day conduct of the trial.

### Power analysis and prior

The prior for each group parameter, Normal(0, 1.5) on the logit scale, implies a prior predictive group difference in abstinence rates with a mean of 0 and an 89% interval of about -63% to 63%. The prior is weakly informative: it is centered on no group difference, gives little weight to very large effects, and produces an estimate more conservative than a typical frequentist approach.

Power was assessed by simulating 10,000 sequential studies for each of a range of true absolute risk reductions (ARR), applying the stopping rules above (first analysis at 20 participants, then after every 10 additional participants, up to a maximum of 90).

**Table 1.**
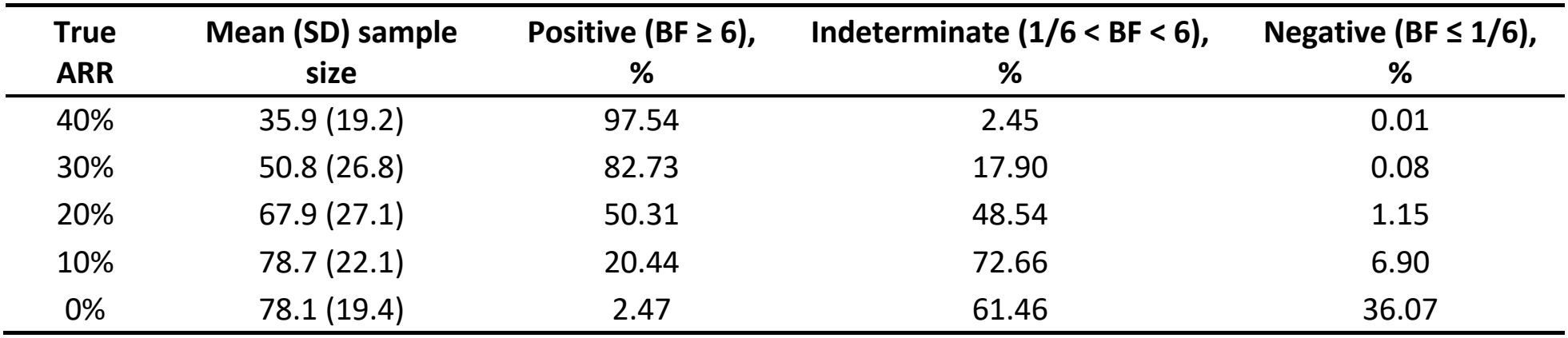
Simulated operating characteristics of the Bayesian sequential design. 10,000 simulated studies per true ARR.

| **True ARR** | **Mean (SD) sample size** | **Positive (BF ≥ 6), %** | **Indeterminate (1/6 < BF < 6), %** | **Negative (BF ≤ 1/6), %** |
|---|---|---|---|---|
| 40% | 35.9 (19.2) | 97.54 | 2.45 | 0.01 |
| 30% | 50.8 (26.8) | 82.73 | 17.90 | 0.08 |
| 20% | 67.9 (27.1) | 50.31 | 48.54 | 1.15 |
| 10% | 78.7 (22.1) | 20.44 | 72.66 | 6.90 |
| 0% | 78.1 (19.4) | 2.47 | 61.46 | 36.07 |

The design had 98% power to detect a true ARR of 40%, 83% power for a true ARR of 30%, and 50% power for a true ARR of 20%. For an expected ARR of 30%, the design requires 51 participants on average. When there was no true difference, 2.5% of simulated trials reached the efficacy threshold and 36% reached the futility threshold; the remainder were indeterminate at the maximum sample size. An indeterminate Bayes factor at 90 participants distinguishes an underpowered study from a true null result.

### Secondary outcomes

Craving (Opioid Craving Scale, OCS), sleep (PSQI global score), and the four WHOQOL-BREF domains were analyzed with linear mixed models fit to the post-dose visits through week 8, with fixed effects for the participant’s pre-dose score, group, visit, and the group-by-visit interaction, and a random intercept for participant. We estimated the between-group difference at each visit and averaged across visits, in standard deviation units (the difference divided by the pre-dose standard deviation). These analyses were exploratory and are reported without adjustment for multiple outcomes or visits, except where stated. Standardized differences averaged across visits are shown in Figure 4, with the signs for craving and sleep reversed so that values above zero favor 30 mg for every outcome.

Expectancy ratings are reported as means (SD). We compared high-dose with low-dose ratings within participants (paired mean difference, 95% CI), and each rating, including the next-day rating of the intervention received, was also compared between groups (mean difference, 30 mg minus 1 mg, Welch 95% CI). We report the proportion of participants guessing their dose correctly, overall and by group, and calculated the Bang blinding index (Bang et al., 2004) for each group as (number guessing correctly minus number guessing incorrectly) divided by all participants in the group. Participants answering “don’t know” stay in the denominator but are neither correct nor incorrect, so they move the index toward 0. The Bang blinding index ranges from -1 to 1: 0 indicates chance-level guessing, 1 complete unblinding, and -1 systematically incorrect guesses, with normal-approximation 95% CIs. Confidence in the guess was the distance of the VAS rating from zero (0 = no idea to 50 = completely sure), averaged by group (Supplementary Figure S1).

## Results

Participants were screened from 08 February 2024 until study completion on 10 November 2026.

### Participant flow and attrition

**Figure 1.**
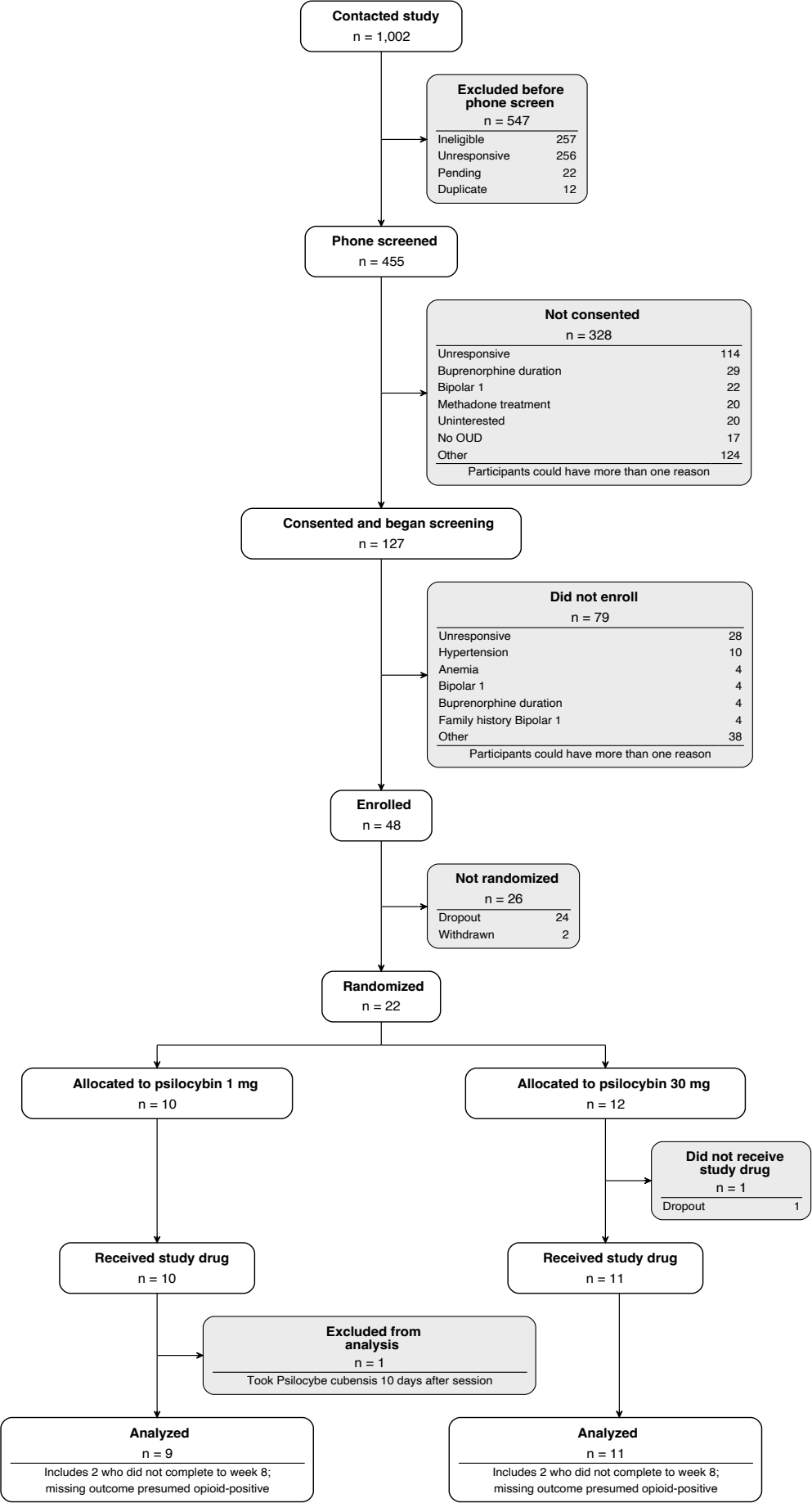
CONSORT diagram. Participants are shown by randomized group. Reasons for exclusion at each stage are not mutually exclusive, so a participant could be counted under more than one reason. One participant randomized to 30 mg did not receive study drug. One participant in the 1 mg group was excluded from the analysis. Participants who did not complete to week 8 were kept in the analysis, with a missing week 8 outcome counted as not abstinent.

### Demographics

**Table 2.**
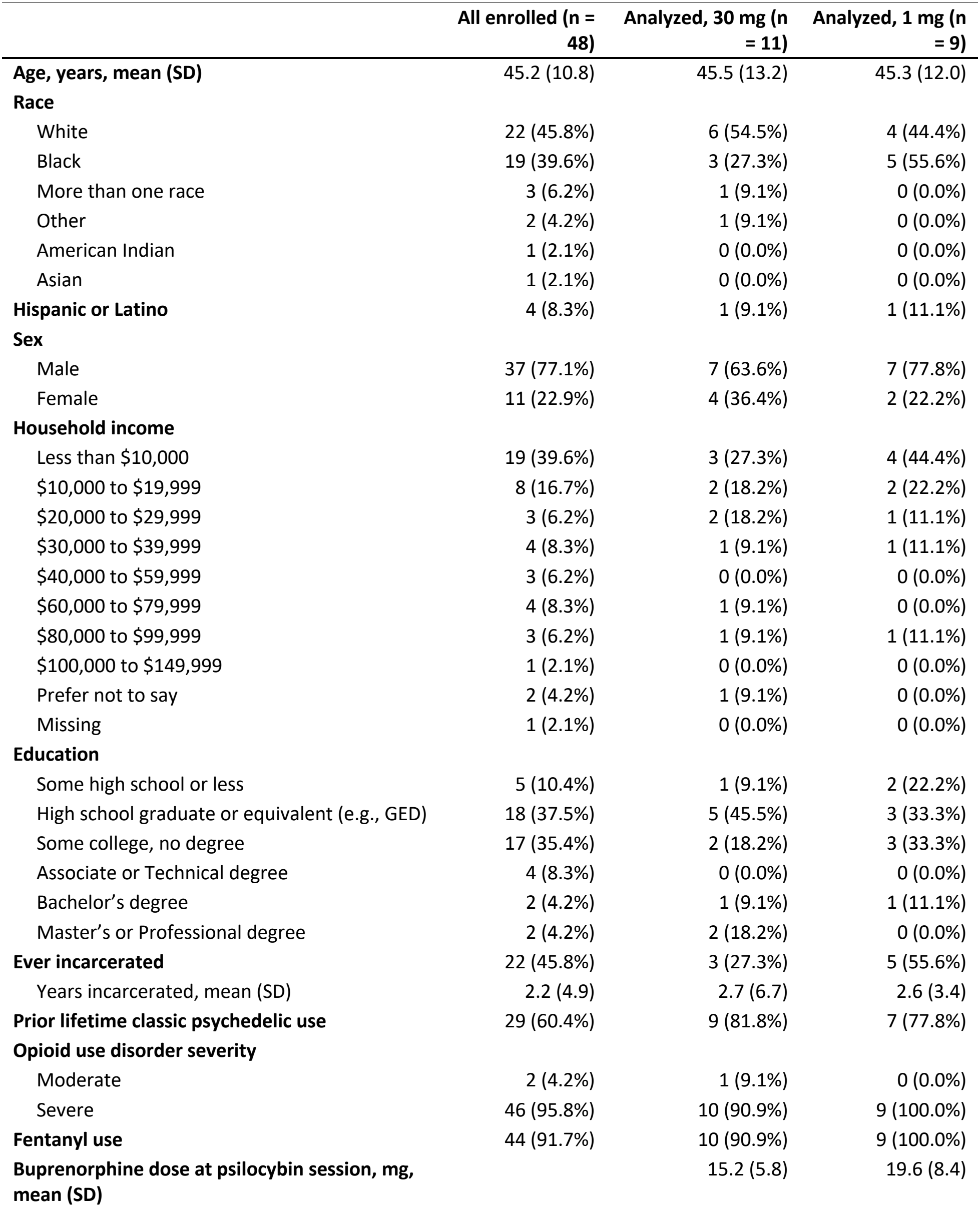
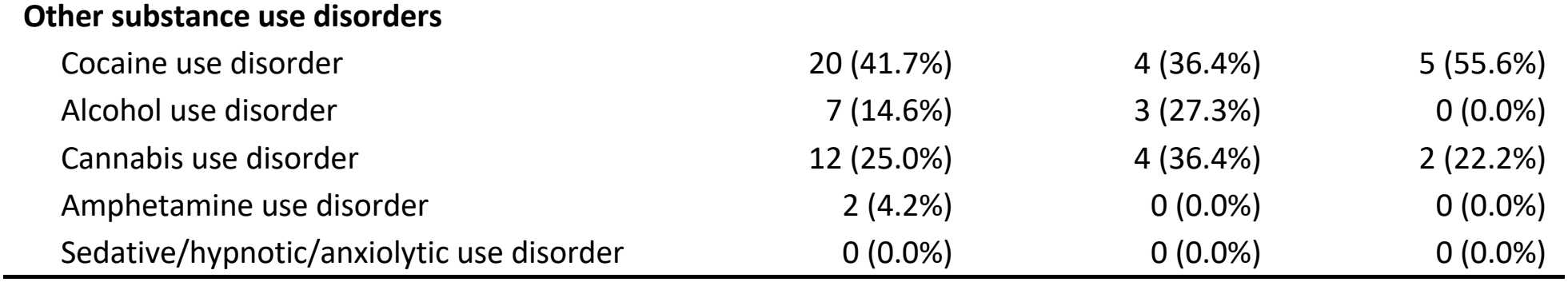
Participant characteristics. Analyzed participants are shown by randomized dose group.

### Primary outcomes

The trial was stopped for efficacy at the first planned interim analysis, as per the Bayesian sequential design. The analysis included all 20 participants who had reached the week 8 time point (11 randomized to 30 mg and 9 to 1 mg psilocybin), excluding one participant who received 1 mg then took *Psilocybe cubensis* shortly thereafter. Missing data were conservatively counted as not abstinent.

#### Opioid abstinence

At week 8, 6 of 11 participants (55%) in the 30 mg group and 1 of 9 (11%) in the 1 mg group were abstinent from non-buprenorphine opioids. The posterior abstinence rate after 30 mg psilocybin was 54% (89% credible interval, CrI, [33% to 76%]), and after 1 mg psilocybin was 17% (89% CrI [3% to 34%]). The posterior absolute difference between groups was 36 percentage points (89% CrI [9 to 63]; posterior probability of a difference greater than zero, 97%), with BF_10_ = 6.9, exceeding the prespecified threshold of 6 for efficacy.

#### Buprenorphine adherence

Over the 8 weeks after dosing, 2 of 11 participants (18%) in the 30 mg group and 3 of 9 (33%) in the 1 mg group were fully adherent to buprenorphine. The posterior difference was −13 percentage points (89% CrI [−41 to 16]; posterior probability of a difference greater than zero, 23%), with BF_10_ = 0.28, which is moderate evidence (BF_01_ = 3.6) for the null hypothesis that 30 mg does not increase buprenorphine adherence. A shorter window (weeks 5 to 8) gave BF_10_ = 1.03, which is indeterminate (Supplementary Table S2).

#### Negative urine toxicologies

Across all post-dose visits through week 8, participants in the 30 mg group had a median 4 (IQR 0 to 5) urine toxicologies negative for non-buprenorphine opioids and those in the 1 mg group had median 1 (IQR 0 to 4) out of 6 total urines; the mean difference (30 mg minus 1 mg) was 1.1 (95% bootstrap CI, −0.9 to 3.0). Results by participant and visit are shown in Figure 3.

#### Days of illicit opioid use

Participants reported illicit opioid use on a median of 1.1 (IQR 0.0 to 7.8) days per 30 days in the 30 mg group and 6.4 (IQR 0.5 to 17.2) in the 1 mg group; the mean difference (30 mg minus 1 mg) was −4.2 (95% bootstrap CI, −13.4 to 5.0) days. Self-reported use demonstrably undercounted urine-detected use: for 26 of 49 opioid-positive urines (53%; 95% CI 32% to 76%), the TLFB recorded no opioid use in the preceding 3 days (Supplementary Table S4).

**Table 3.** Primary outcomes at 8 weeks. Posterior differences are psilocybin 30 mg minus 1 mg, in percentage points. Intervals are 89% highest posterior density credible intervals.

| **Outcome** | **1 mg, n/N (%)** | **1 mg, Posterior median [89% Credible Interval]** | **30 mg, n/N (%)** | **30 mg, Posterior median [89% CrI]** | **Posterior difference, median [89% CrI]** | **P(difference > 0)** | **BF<sub>10</sub>** |
|---|---|---|---|---|---|---|---|
| Opioid abstinence | 1/9 (11%) | 17% [3% to 34%] | 6/11 (55%) | 54% [33% to 76%] | 36% [9% to 63%] | 97% | 6.9 |
| Buprenorphine adherence | 3/9 (33%) | 35% [13% to 57%] | 2/11 (18%) | 22% [7% to 40%] | −13% [−41% to 16%] | 23% | 0.28 |

**Figure 2.**
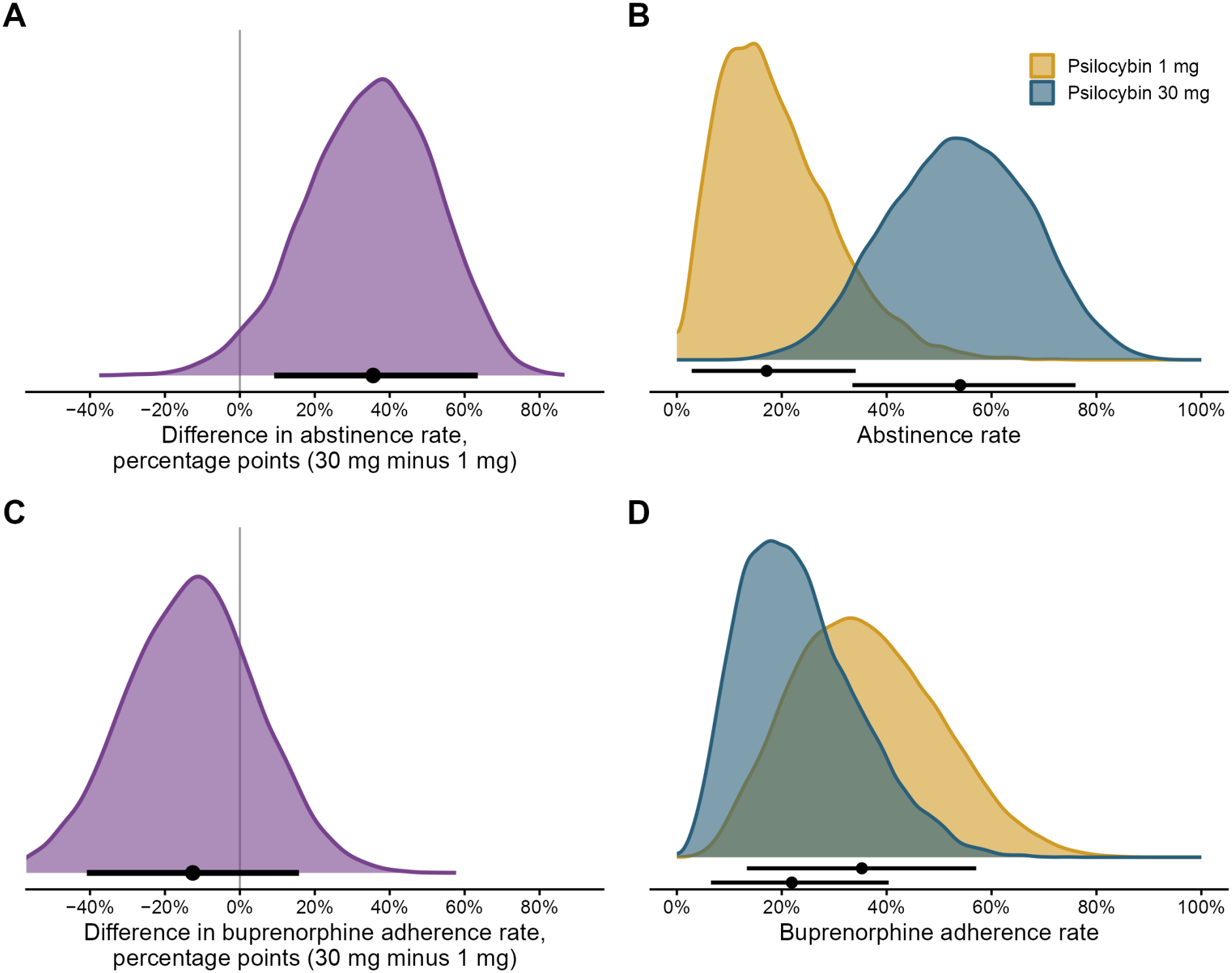
Opioid abstinence at week 8 was higher with psilocybin 30 mg than with 1 mg; buprenorphine adherence did not clearly differ. Posterior distributions for the co-primary outcomes. (A) Difference in opioid abstinence rate, psilocybin 30 mg minus 1 mg. (B) Opioid abstinence rate in each group. (C) Difference in buprenorphine adherence rate, psilocybin 30 mg minus 1 mg. (D) Buprenorphine adherence rate in each group. Curve height shows posterior density; points and horizontal lines show the median and 89% highest posterior density interval.

**Figure 3.**
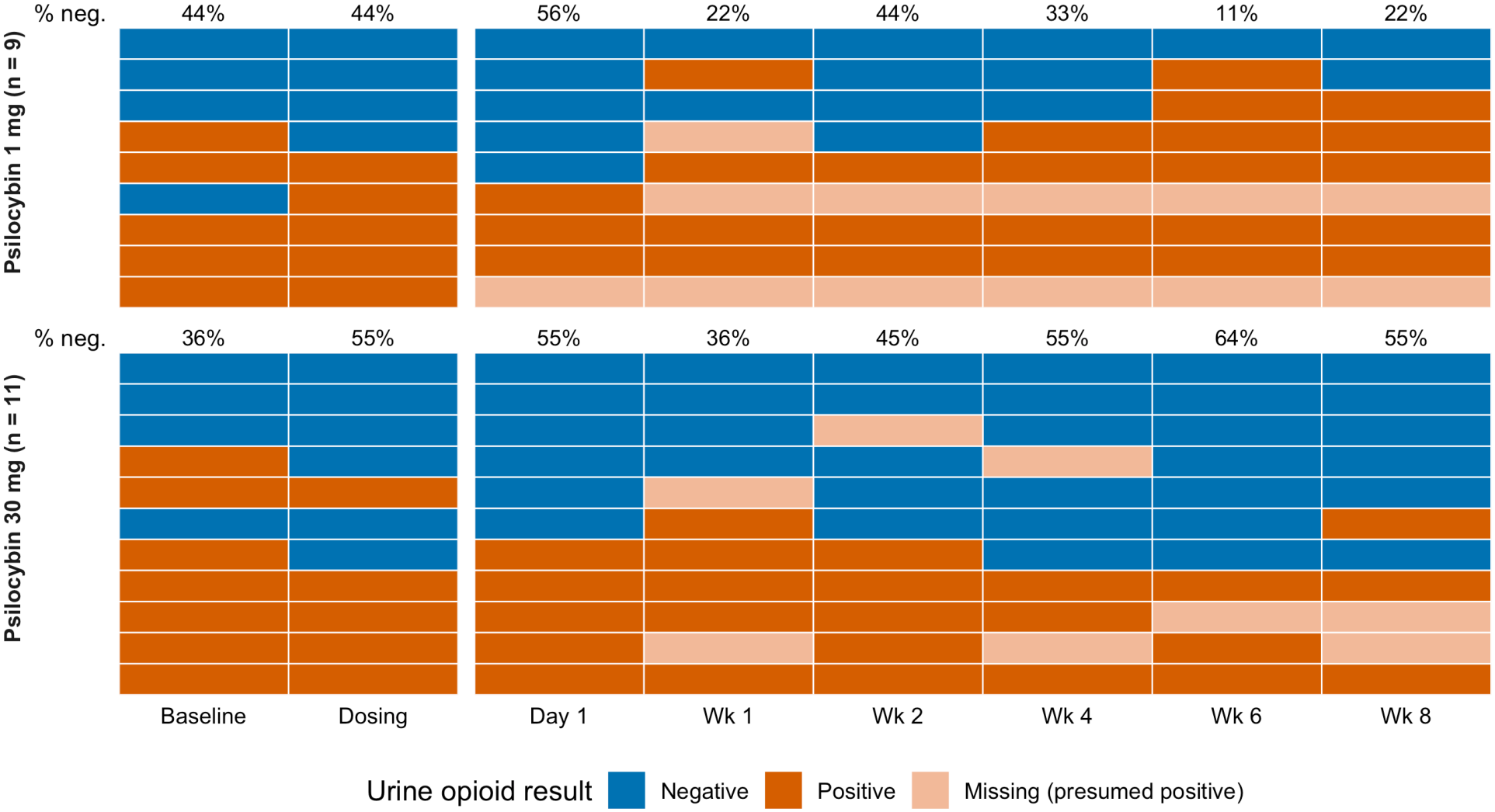
Urine opioid toxicology by participant and visit. Each row represents a participant, ordered within group from most to fewest negative post-dose visits; light cells are visits with no urine result, presumed positive. The percentage is the share of participants in the group negative at that visit.

### Secondary outcomes

In exploratory baseline-adjusted mixed models across the post-dose visits through week 8 (Figure 4, where the signs for craving and sleep are reversed so that positive values favor 30 mg), sleep quality (PSQI global score) was better in the 30 mg group than in the 1 mg group (mean difference −3.3 points, 95% CI −5.9 to −0.7; standardized difference d = −0.82), with the largest difference at week 4. Craving (OCS) was lower in the 30 mg group (−1.7, 95% CI −3.6 to 0.3; d = −0.64), and the WHOQOL-BREF environment domain was higher (0.42, 95% CI 0.04 to 0.80; d = 0.65). Differences in the physical health, psychological and social relationships domains were small (d = 0.05 to 0.28). Confidence intervals were wide, and none of these differences remained after adjustment for multiple outcomes (Holm-adjusted p ≥ 0.09; Supplementary Table S5, and by visit in Supplementary Table S6).

**Figure 4.**
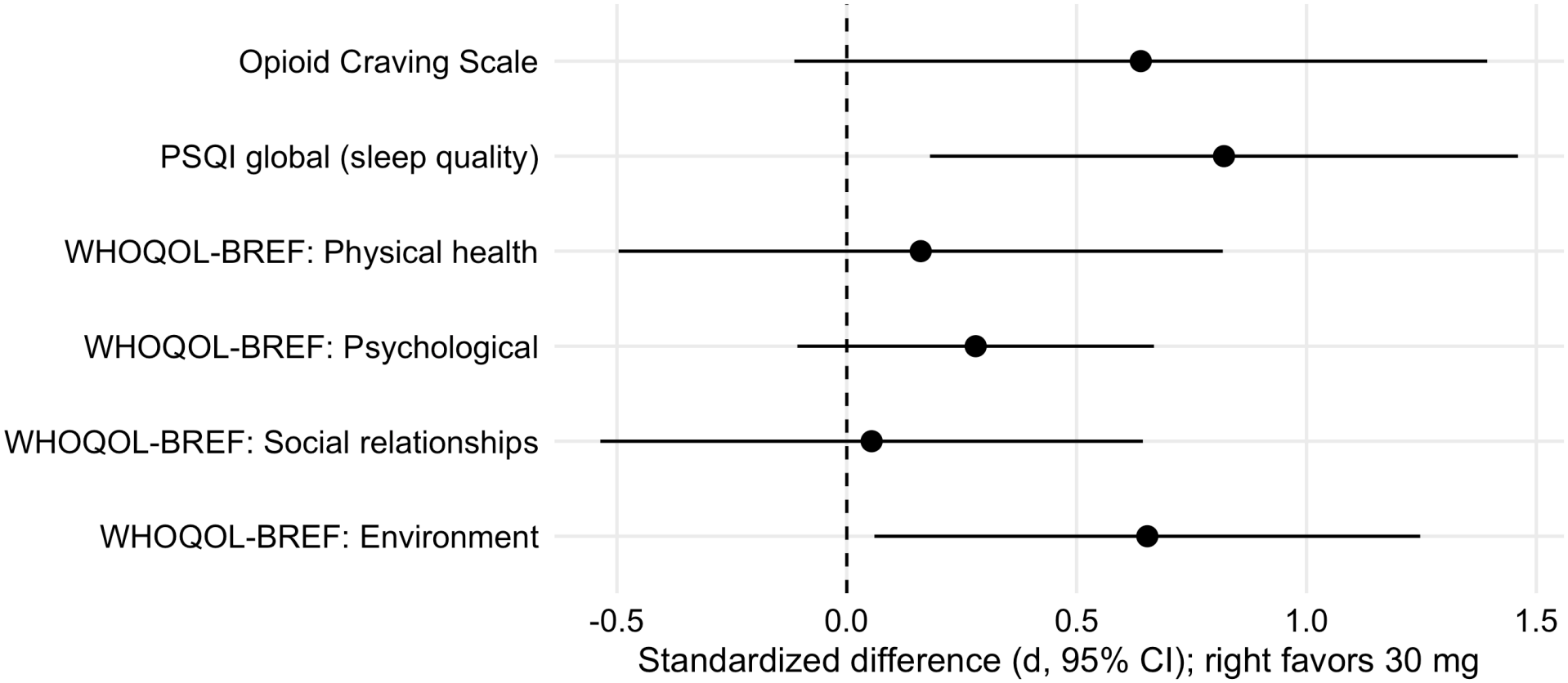
Standardized differences between groups in secondary outcomes, averaged over the post-dose visits through week 8. Points show the baseline-adjusted difference between psilocybin 30 mg and 1 mg divided by the pre-dose standard deviation of each measure, with approximate 95% confidence intervals. Scores for craving and sleep are reversed (lower scores are better) so that values to the right of zero favor 30 mg for every outcome. These analyses were exploratory and not adjusted for multiple outcomes.

In exploratory analyses among participants who reported use of each substance, abstinence in weeks 5-8 did not clearly differ between groups for cocaine (3/5 vs 2/7; difference, 24 percentage points; 89% CrI, −13 to 61; BF_10_ = 1.7), alcohol (3/8 vs 3/7; BF_10_ = 0.5), cannabis (0/9 vs 1/8; BF_10_ = 0.2) or nicotine (0/9 vs 0/8; BF_10_ = 0.3), and all intervals were wide and spanned zero (Supplementary Table S7). In fact, there was moderate evidence for the null of no benefit of psilocybin on cannabis and nicotine abstinence. Self-reported days of use per 30 days (post-dose through week 8, with missing days presumed use) did not clearly differ between the 30 mg and 1 mg groups, with wide intervals for the mean difference (30 mg minus 1 mg) that spanned zero for cocaine (median 1.5 [IQR 1.0 to 9.8] vs 2.7 [0.5 to 4.9]; mean difference, 1.2 days; 95% bootstrap CI, −3.6 to 5.9), alcohol (2.1 [0.5 to 6.8] vs 1.6 [0.0 to 4.0]; −0.9 days; −10.2 to 6.2; median 0 heavy drinking days in both groups), and nicotine (30.0 vs 29.7; −3.1 days; −9.8 to 0.6; cigarettes per day 6.1 vs 6.0). Days of cannabis use were numerically higher after 30 mg (16.7 [14.5 to 29.5] vs 3.8 [0.5 to 23.2]; mean difference, 8.5 days; 95% CI (−2.5 to 18.7). Participants had a median of 4.0 (IQR 1.0 to 4.0) urine toxicologies negative for cocaine out of 6 in the 30 mg group and 1.0 (0.0 to 4.5) in the 1 mg group (mean difference, 0.7; −2.0 to 3.4; Supplementary Table S8).

### Expectancy and blind assessment

Pre-dose expectancy was higher for those who received 30 mg (mean 69 (SD 22)) than for those who received 1 mg (mean 46 (SD 28); paired difference 23, 95% CI 7 to 40, n = 19), but this did not differ between groups (high-dose rating difference -13, 95% CI -34 to 7; low-dose rating difference -1, 95% CI -31 to 29).

Post-dose expectancy for the intervention received was high for both groups at the next-day visit (1 mg: mean 70 (SD 40), n = 7; 30 mg: mean 68 (SD 31), n = 11) and did not differ between groups (0 to 100 VAS; difference -1, 95% CI -41 to 38) (Supplementary Figure S4).

Overall, 12 of 20 participants (60%) guessed their dose correctly. In the 30 mg group, 7 of 11 participants (64%) correctly guessed high dose, 2 (18%) guessed low dose, and 2 (18%) “don’t know”. In the 1 mg group, 5 of 9 (56%) correctly guessed low dose, none guessed high dose, and 4 (44%) “don’t know”. The Bang blinding index was 0.56 (95% CI 0.23 to 0.88) in the 1 mg group and 0.45 (95% CI -0.01 to 0.92) in the 30 mg group.

**Table 4.** Participant guess of dose by actual condition, with the Bang blinding index and mean confidence in the guess. Confidence is the distance of the slider rating from zero (0 = no idea, 50 = completely sure), regardless of the guess or whether it was correct.

| **Condition** | **N** | **Correct, n (%)** | **Incorrect, n (%)** | **Don’t know, n (%)** | **Bang index (95% CI)** | **Mean confidence in guess** |
|---|---|---|---|---|---|---|
| Psilocybin 1 mg | 9 | 5 (56%) | 0 (0%) | 4 (44%) | 0.56 (0.23 to 0.88) | 24.1 |
| Psilocybin 30 mg | 11 | 7 (64%) | 2 (18%) | 2 (18%) | 0.45 (-0.01 to 0.92) | 36.7 |

### Subjective effects

#### Mystical experience

MEQ-30 total scores, as a percentage of the maximum, were mean 43% (SD 24) in the 30 mg group (n = 11) and mean 20% (SD 17) in the 1 mg group (n = 9) (difference 24 percentage points, 95% CI 5 to 43; Cohen’s d = 1.14, 95% CI 0.19 to 2.09). Scores by dose received and by participant’s guess of dose are shown in Supplementary Figure S2.

#### Challenging experiences

CEQ total scores, as a percentage of the maximum, were mean 21% (SD 17) in the 30 mg group (n = 11) and mean 6% (SD 4) in the 1 mg group (n = 9) (difference 15 percentage points, 95% CI 4 to 27; Cohen’s d = 1.20, 95% CI 0.25 to 2.16).

#### Psychological insight

Psychological Insight Questionnaire total scores were mean 2.5 (SD 1.2) in the 30 mg group (n = 11) and mean 1.0 (SD 1.1) in the 1 mg group (n = 9) (difference 1.5, 95% CI 0.4 to 2.6; Cohen’s d = 1.32, 95% CI 0.35 to 2.29).

### Adverse events

**Table 5.** Adverse events with onset on or after the dosing session, by arm and by when the event began. n (%) of participants. A participant is counted once per term within each block, and appears in both blocks if the same term occurred in both. Events occurring in at least 2 participants (both arms and all times combined) are shown, together with every event that began on the dosing day or the next day, ordered by frequency within each block; the other 23 terms, each in one participant and beginning later, are listed in the supplement. † Single event shown because it was an overdose. Events with no recorded start date (1 participant) are in the supplement but not in either block.

|  | **Psilocybin 1 mg (N = 9)** | **Psilocybin 30 mg (N = 11)** |
|---|---|---|
| **Dosing day or next day** |  |  |
| Any adverse event | 6 (67%) | 10 (91%) |
| Feeling of relaxation | 4 (44%) | 5 (45%) |
| Somnolence | 2 (22%) | 3 (27%) |
| Visual distortion | 1 (11%) | 4 (36%) |
| Vivid imagery | 1 (11%) | 3 (27%) |
| Anxiety | 0 (0%) | 3 (27%) |
| Confusional state | 0 (0%) | 3 (27%) |
| Feeling abnormal | 0 (0%) | 3 (27%) |
| Thinking abnormal | 0 (0%) | 3 (27%) |
| Euphoric mood | 0 (0%) | 2 (18%) |
| Headache | 0 (0%) | 2 (18%) |
| Insomnia | 1 (11%) | 1 (9%) |
| Abnormal dreams | 1 (11%) | 0 (0%) |
| Bradycardia | 0 (0%) | 1 (9%) |
| Covid-19 | 1 (11%) | 0 (0%) |
| Disorientation | 0 (0%) | 1 (9%) |
| Dizziness | 0 (0%) | 1 (9%) |
| Dysphoria | 0 (0%) | 1 (9%) |
| Dyspnoea | 0 (0%) | 1 (9%) |
| Fear | 0 (0%) | 1 (9%) |
| Feelings of worthlessness | 0 (0%) | 1 (9%) |
| Myoclonus | 1 (11%) | 0 (0%) |
| Nasopharyngitis | 1 (11%) | 0 (0%) |
| Nausea | 1 (11%) | 0 (0%) |
| Paranoia | 0 (0%) | 1 (9%) |
| Patient dissatisfaction with treatment | 0 (0%) | 1 (9%) |
| Photophobia | 0 (0%) | 1 (9%) |
| Restlessness | 0 (0%) | 1 (9%) |
| **Day 2 or later** |  |  |
| Any adverse event | 6 (67%) | 9 (82%) |
| Incarceration | 1 (11%) | 3 (27%) |
| Nasopharyngitis | 2 (22%) | 1 (9%) |
| Abdominal pain | 0 (0%) | 2 (18%) |
| Back pain | 1 (11%) | 1 (9%) |
| Cellulitis | 1 (11%) | 1 (9%) |
| Headache | 0 (0%) | 1 (9%) |
| Insomnia | 0 (0%) | 1 (9%) |
| Overdose† | 1 (11%) | 0 (0%) |
| Visual distortion | 0 (0%) | 1 (9%) |

Table 5 shows treatment-emergent adverse events, that is, events with onset on or after the psilocybin session; the full list by system organ class is in Supplementary Table S9. On the dosing day, one participant required 5 mg diazepam for anxiety and another experienced moderate paranoia, both with resolution by end of day. There were 5 serious adverse events after dosing (see Supplementary Table S10), none of which were related to the study intervention.

## Discussion

In this Bayesian sequential design trial comparing the effects of low and high dose psilocybin on opioid abstinence alongside buprenorphine, high-dose psilocybin increased opioid abstinence compared to a low-dose control. The observed data are about 7 times more probable if psilocybin is effective in promoting abstinence than if it is not. However, the posterior distribution of this effect is wide. This finding should be taken to mean that psilocybin is likely effective for increasing abstinence in OUD, but a definitive study is warranted. Importantly, we found that high-dose psilocybin did *not* increase buprenorphine adherence, with evidence for H_0_ (BF_01_ = 3.6).

Relative to other psychedelic studies, our sample was much more representative of our target indication, being lower income, less educated, less White, and with nearly half of participants having previously been incarcerated.

Subjective effects were perhaps weaker than expected in this sample. The MEQ-30 total in the 30 mg group (mean 43% (SD 24)) compares with mean totals of about 58% to 64% at 0.30 to 0.45 mg/kg (roughly 21 to 31 mg for a 70 kg adult) in healthy volunteers (Nicholas et al., 2018). This may be pharmacological: in rats, buprenorphine suppressed the Head Twitch Response (a sensitive surrogate for subjective psychedelic effects in humans) induced by the 5-HT2A agonist DOI in a dose-dependent manner, which the authors attributed to μ-opioid receptor activation (Marek, 2003).

We also demonstrated evidence for H_0_ that psilocybin does *not* increase abstinence to cannabis or nicotine, despite prior evidence showing its effectiveness for smoking cessation (Johnson et al., 2026). This suggests psychedelic therapy may work best for people seeking treatment for the targeted drug.

### Limitations

We stopped at the first interim analysis with 20 participants. Early stopping tends to overestimate effect sizes, and the credible interval is wide, so the magnitude of benefit is uncertain. The design is nonetheless suited to testing the hypothesis, because the stopping rules and operating characteristics, including type I error, were prespecified and evaluated by simulation. Self-reported use on the TLFB was lower than urine results indicate (Supplementary Table S4). Buprenorphine adherence used a strict definition, in which a single missing urine or TLFB day counted as non-adherence, though a looser definition of adherence (weeks 5–8) was indeterminate for a group difference (Supplementary Table S2). With 20 participants, baseline characteristics were imbalanced between groups: cocaine use disorder (56% vs 36%) and prior incarceration (56% vs 27%) were more common with 1 mg (Table 2). Adjusting for these did not materially change the estimated difference in abstinence (32 to 35 percentage points; 89% CrI lower bounds 4 to 8; Supplementary Table S11).

Most participants (60% of those enrolled and 80% of those analyzed) had used a psychedelic before which may limit generalizability. However, lifetime psychedelic use in OUD patients, particularly those who have used fentanyl, is very high, at nearly four-times the rate of the general population; in fact, 62% of adults with OUD and past-year fentanyl use have taken a classic psychedelic at least once in their life (Nayak et al., 2026).

Missing outcome data were conservatively presumed to indicate opioid use. Four of the 20 analyzed participants (two in each group) were missing urine toxicology at week 6 and/or week 8 and were counted as not abstinent. The observed difference in abstinence was 43 percentage points (55% versus 11%). Excluding the four participants, as if the data were missing completely at random, gave a difference of 52 points (67% versus 14%). Counting all four as abstinent, the most favorable assumption for the 1 mg group, gave a difference of 39 points (73% versus 33%). Thus, missingness did not have a substantial impact on the overall outcome of the study.

## Conclusion

The large, clinically meaningful effects in the present study warrant further research. We recommend a phase 3 study, powered for a 15% difference in abstinence rates which yields 100–140 participants per group for 80% power. Such a trial could enroll, and stratify randomization across, people receiving buprenorphine, methadone and those who refuse both medications, as this would increase generalizability of any findings within such a study.

## Supporting information

Initial Protocol

Final Protocol

## Data Availability

All data produced in the present study are available upon reasonable request to the authors

