## Supplementary material for "A Single High Dose of Psilocybin Increased Opioid Abstinence but Not Buprenorphine Adherence in Patients With Opioid Use Disorder: A Bayesian Sequential, Double-Blind Randomized Controlled Trial": Initial Protocol

Date: 17 October 2023

Principal Investigator: Sandeep Nayak MD

Application Number: IRB00399750

**JHM IRB - eForm A – Protocol**

- **Use the section headings to write the JHM IRB eForm A, inserting the appropriate material in each. If a section is not applicable, leave heading in and insert N/A.**
- **When submitting JHM IRB eForm A (new or revised), enter the date submitted to the field at the top of JHM IRB eForm A.**

--------------------------------------------------------------------------------------------

### 1. Abstract

a. Provide no more than a one-page research abstract briefly stating the problem, the research hypothesis, and the importance of the research.

This study will examine the effect of a single high dose of psilocybin therapy (30 mg) versus a very low dose (1 mg) as an adjunctive therapy to individuals undergoing standard-of-care outpatient buprenorphine treatment for Opioid Use Disorder (OUD). We will select participants who have previously undergone buprenorphine induction before. Effects of adjunctive psilocybin will be determined for longitudinal outcomes of opioid abstinence, compliance with outpatient buprenorphine maintenance, quality of life, and mood.

Buprenorphine is an effective treatment for OUD in reducing opioid use, improving treatment retention (Mattick et al., 2014), and reducing overdose as well as emergency room visits and hospital stays (Wakeman et al., 2020). However, even with optimal treatment, OUD remains challenging to treat. Buprenorphine and methadone (both medication-assisted therapies) are preferred by individuals with OUD relative to less effective non-pharmacologic interventions (Huhn et al., 2017). Though these treatments are effective when adhered to, retention is fairly poor (Pani et al., 2000; Soyka et al., 2008; Stein et al., 2005). Moreover, psychiatric comorbidities such as mood and anxiety disorders are common in OUD (Goldenger et al., 2014; Rodriguez-Llera et al., 2006), and remain so during treatment (Litz et al., 2017). Thus, there is a significant need to develop new treatments that can assist patients in achieving behavioral change as well as treating comorbid conditions.

Psilocybin is a classic hallucinogen that has recently shown potential efficacy in treating diverse psychiatric illnesses including anxiety, depression, and a variety of substance use disorders. Classic hallucinogens include psilocybin, LSD, and mescaline whose mechanism of action is mediated by serotonin 2A (5-HT2A) receptor agonism. Our laboratory and others have shown that psilocybin may have preliminary efficacy in treating patients with major depressive disorder (Davis et al., 2020; Carhart-Harris et al., 2021) and treatment-resistant depression and psychological distress in cancer patients (Carhart-Harris et al., 2016; Griffiths et al., 2016; Ross et al., 2016). We and others have also shown preliminary evidence for efficacy of psilocybin therapy in treating alcohol and tobacco addiction (Bogenschutz et al., 2015; Johnson et al., 2014). While psilocybin has not been studied as a therapy for opioid addiction, an older study demonstrated that LSD may be effective in reducing relapse to heroin (Savage & McCabe, 1973). Our group has demonstrated that psilocybin can reliably and rapidly produce meaningful personal experiences that are associated with improved well-being, life satisfaction and lasting behavior change (Griffiths et al., 2006, 2008, 2011, 2016, 2018; Carbonaro et al., 2018; Barrett et al., 2020).

The proposed randomized, double-blind controlled trial will investigate whether a high dose of psilocybin administered under supportive conditions can reduce illicit opioid use and improve treatment compliance in individuals who have recently initiated outpatient buprenorphine induction for the treatment for OUD or are willing to, when compared to a very low dose of psilocybin (1 mg). We will select for participants who have previously undergone buprenorphine induction before. In addition, we will investigate secondary outcomes including whether psilocybin under supportive conditions improves mood, quality of life, reduces use of tobacco and other non-opioid drugs, and improves chronic pain and sleep.

This trial is designed with a parallel and complementary structure to IRB00399750 (BIPOD: Buprenorphine Induction with Psilocybin for Opioid use Disorder: A Randomized Controlled Clinical Trial”). The purpose of IRB00344281 (BIPOD) is to evaluate the impact of psilocybin on individuals with OUD who are undergoing buprenorphine induction in a residential setting. While individuals with OUD who are either naïve to buprenorphine or are at high risk for a difficult induction may prefer for inpatient/residential treatment, most buprenorphine inductions are carried out in the outpatient setting. The current proposed trial (“BIPOD-Out”) mirrors this design but does not include an inpatient component. All other aspects of trial design (other than the induction phase) are shared across protocols.

### 2. Objectives

**Primary objectives:**

This study aims to investigate the efficacy of 30 mg psilocybin (compared to 1 mg psilocybin) administered in supportive conditions in reducing illicit opioid use in participants with Opioid Use Disorder (OUD) following recent (past 3 weeks) outpatient buprenorphine induction, selecting for participants who have previously been prescribed buprenorphine. The primary outcome will be assessed at 2 months after experimental drug administration, with longer term follow-up at 3, and 6 months after experimental drug administration. A randomized, double-blind, controlled design will be used to differentiate the effect of high-dose psilocybin (30 mg) from very low dose (1 mg) effects while controlling for the effect of the considerable therapeutic support participants will receive.

**Secondary objective:**

We will investigate a variety of secondary measures including changes in the use of non-opioid drugs including tobacco, which are common among this population. We will also use a variety of well-validated measures to assess clinically important outcomes including changes in quality of life, symptoms of depression and anxiety and changes in opioid craving, pain and sleep quality.

### 3. Background

Opioid use disorder (OUD) is a problematic pattern of opioid use with physical, mental, financial and legal sequelae (Blanco & Volkow, 2019). More than 2.5 million Americans have an OUD (O’Donnell 2017). The opioid epidemic inflicts a massive toll on population health via disruption of regular medical care, infections including HIV, and deaths from overdose (WHO 2020; Blanco & Volkow 2019). Between 1999 and 2017, more than 700,000 Americans died of a drug overdose, the majority of which involved an opioid (Scholl et al., 2018).

While OUD often follows a chronic course, it is responsive to treatment. Buprenorphine is an effective treatment for OUD in reducing opioid use and improving treatment retention compared to non-medication conditions (Mattick et al., 2014). In addition, buprenorphine or methadone reduces relapse, overdose, emergency room visits, and hospital stays (Wakeman et al., 2020). It may proffer other health related benefits as well. For example, in individuals with HIV, buprenorphine improves medication adherence, viral load, and reduces all cause mortality (Fanucchi et al., 2019).

Buprenorphine is an opioid agonist that binds the mu receptor with high affinity and relatively low intrinsic activity (Pergolizzi et al., 2010). When used as agonist therapy for OUD, it reduces the risk of opioid relapse in a dose dependent fashion (Reimer et al., 2020; Rudolph et al., 2022), treats opioid withdrawal, and reduces opioid cravings (Heo & Scott, 2018). Buprenorphine’s high affinity and low potency means that it can blockade the effects of more potent agonists that bind the receptor with less affinity. This protects against overdose from concurrent higher potency opioids, while buprenorphine itself has less potential for causing intoxication and overdose (Shulman et al., 2019).

Buprenorphine is a relatively safe and preferred treatment for OUD. It has less potential to prolong the QT interval than methadone (Fareed et al., 2013). It also appears to have a ceiling effect on respiratory depression, which may reduce the likelihood of death by overdose relative to other opioid agonists (Pergolizzi et al., 2010; Walsh et al., 1994).

Despite improved outcomes from opioid agonist therapy, including buprenorphine, problems remain. For example, treatment retention is often poor, with 3-6 month retention rates ranging from about 50-60% (Finch et al., 2007; Lee et al., 2009; Magura et al., 2007). Furthermore, concurrent use of other drugs including benzodiazepines or cocaine is common (Lavie et al., 2009). Moreover, co-use of benzodiazepines, cocaine, and other drugs along with opioids including methadone is involved in a substantial number of opioid-related overdose fatalities (NIDA, 2020).

A commitment to a goal of complete abstinence from heroin is negatively associated with relapse in opioid agonist patients, and ambivalence about recovery may be a significant factor in ongoing substance use (Wasserman et al., 1998). However, motivations for continued drug use may vary from one individual to another. Such motivations may include managing withdrawal, pain, depressed mood, anxiety, and recreation in addition to ambivalence about recovery. Regardless, continued drug use during agonist treatment may serve as a proxy for ongoing depressed mood or anxiety, ambivalence about treatment, pain, or other factors potentially amenable to intervention that could improve the course of addiction treatment.

Depressed mood is a common comorbidity in opioid addiction and is a predictor of worse outcome (Rounsaville et al., 1982). One fifth of individuals seeking outpatient buprenorphine treatment have active major depression (Savant et al., 2013). However, standard antidepressant drugs do not improve treatment retention for buprenorphine (Stein et al., 2010). Depressive symptoms are associated with poorer social functioning, health and more risk-taking behaviors including greater use of other illicit drugs (Brienza et al., 2000; Havard et al., 2006; Malik et al., 2019; Weissman et al., 1976). Depression can be difficult to distinguish from withdrawal symptoms, sequelae of chronic non-medical opioid use and may in fact be caused by this opioid use (Dackis & Gold, 1983).

There are several lines of evidence to suggest psilocybin might be helpful in maintaining remission from opioid use and improving quality of life in opioid use disorder patients on buprenorphine. These include studies, reviewed below, showing that psilocybin may be useful for addictions, mood and behavior change broadly. Notably, most patients who are prescribed buprenorphine report the intention of sustaining a treatment duration of twelve or more months, despite the fairly low three-to-six month treatment retention rates cited above. Commonly cited factors in buprenorphine discontinuation include perceived conflicts of buprenorphine with life activities and obligations including school and work (Bentzley et al., 2015). It is possible that psilocybin might have a positive impact in framing and perspective towards longer term integration of treatment and recovery, resulting in improved treatment compliance and reduction of relapse and other OUD-related harms.

**Psilocybin and addiction**

There is promising preliminary evidence that psilocybin may be helpful in treating various sorts of addictions. Our group conducted an open-label pilot study of psilocybin plus cognitive-behavioral therapy for smoking cessation and observed 67% abstinence at 12 month follow up (Johnson et al., 2017). Although the open label design prevents conclusions regarding the efficacy of psilocybin per se, this is a significantly greater improvement than existing therapies in a group of participants with several prior quit attempts. A randomized study is currently underway.

Bogenschutz et al (2015) performed a small open-label psilocybin trial that demonstrated alcohol use declined significantly and remained so at 36 week follow up. This work builds on prior literature using lysergic acid diethylamide (LSD), a 5-HT2A agonist with effects very similar to psilocybin, for disordered alcohol use. A follow-up double-blind, randomized trial of psilocybin for alcohol dependence by the same group is now published (Bogenschutz et al., 2022). In that study, doses of 40 mg/70 kg psilocybin were administered, yielding abstinence from alcohol in roughly half of those treated, and a substantial overall

reduction in heavy drinking days in participants treated with psilocybin.

In a meta-analysis of 6 controlled trials of LSD for alcohol misuse (n = 536), (Krebs & Johansen, 2012) demonstrated clinically significant declines in alcohol use (OR 1.96) maintained at least one month after treatment.

There has been minimal prior work with 5-HT2A agonists on abuse of opioids. Savage & McCabe (1973) demonstrated in a randomized controlled trial that a single high dose of LSD was significantly more effective in reducing relapse to heroin at 6 months then control (32.4% vs 8.1% abstinent, p= .03).

**Psilocybin and mood**

Our group and others have studied psilocybin for its potential as a treatment for anxiety and depression. We have demonstrated the safety and tolerability of the 5-HT2A agonist psilocybin in over 300 healthy volunteers (Griffiths et al., 2006; Griffiths et al., 2008; Griffiths et al., 2011; Griffiths et al., 2018; Carbonaro et al., 2018; Barrett et al., 2020), as well as 51 volunteers suffering from anxiety and depression secondary to a life-threatening cancer diagnosis (Griffiths et al., 2016) and 24 volunteers suffering from major depressive disorder (Davis et al., 2020; Gukasyan et al., 2022). The profile of acute and persistent effects (1- and 14-month follow-up) of psilocybin on mood, behaviors, and attitudes suggests antidepressant-like effects. In our randomized control trial in cancer patients, psilocybin produced significant decreases on clinician- and self-rated measures of depressed mood and anxiety, along with increases in quality of life, life meaning, and optimism assessed 5 weeks after a moderate dose of psilocybin (22 mg/kg). Participants attributed improvements in attitudes about life/self, mood, relationships, and spirituality to the high-dose experience, with ≥80% endorsing moderate or greater increase in well-being/life satisfaction at 6 months (Griffiths et al., 2016). Similar randomized controlled trials in cancer patients conducted at New York University and UCLA have demonstrated similar effects (Grob et al., 2011; Ross et al., 2016). Furthermore, an open label pilot study of psilocybin effects in patients with treatment resistant depression at Imperial College in London showed large and enduring decreases in depressive symptoms (Carhart-Harris et al., 2016), and a later study in patients with major depressive disorder showed no significant difference in treatment efficacy of 2 doses of psilocybin compared to a 6-week course of escitalopram (Carhart-Harris et al., 2021).

As mentioned above, OUD patients commonly struggle with chronic pain. While there have been no studies of psilocybin focusing on pain, there is scant evidence from the older literature that classic hallucinogens may improve pain. In an open-label study of 128 terminally ill cancer patients, (Kast, 1967) demonstrated a single dose of LSD was associated with a reduction in pain intensity up to 3 weeks later. We will investigate possible improvements in pain as a secondary measure.

### 4. Study Procedures

#### a. Study design, including the sequence and timing of study procedures

##### Overview:

The proposed study is a double-blind, controlled investigation of the effect of 1 high-dose psilocybin (30 mg) session compared to a very low dose session (1 mg) in the period immediately following standard-of-care outpatient buprenorphine induction on drug abstinence, quality of life, craving, tobacco use, and treatment retention in healthy participants with an active OUD diagnosis and a history of being prescribed buprenorphine previously. Use of buprenorphine is standard of care for OUD, and we are investigating the additive power of adjunctive psilocybin to enhance opioid abstinence, treatment adherence, quality of life, and mood. Of note, this trial is designed with a parallel and complementary structure to IRB00344281 (BIPOD: Buprenorphine Induction with Psilocybin for Opioid use Disorder: A Randomized Controlled Clinical Trial”). The current proposed trial (“BIPOD-Out”) differs in that it is tailored specifically to identify participants who have previously been prescribed and tolerated buprenorphine but subsequently relapsed.

The study will recruit participants who have very recently (past 3 weeks) undergone standard of care outpatient buprenorphine induction or are interested in undergoing buprenorphine induction by a study team physician and offer experimental psilocybin administration as utilized in several other studies at this center. As noted above (and unlike in IRB00344281), participants naïve to buprenorphine will be excluded from this study. Outpatient buprenorphine induction will be followed by an 8-week outpatient phase involving standard of care buprenorphine maintenance with participants referred to further buprenorphine treatment in the community and followed in long-term follow-up to 6 months. We will recruit participants who have recently (past 3 weeks) been inducted onto sublingual (SL) buprenorphine (a buprenorphine/naloxone combination product) in the outpatient setting, and also participants interested in participating in a buprenorphine induction conducted by one of our study team physicians. Once buprenorphine induction is complete and participants are deemed eligible, participants will undergo 2-4 preparatory sessions (described below), followed by an experimental drug administration session under supportive conditions, during which they will receive either a very low dose (1 mg) or a single high (30mg) oral dose of psilocybin under double-blind conditions. Participants will then complete an 8-week outpatient phase during which a study team clinician will provide standard of care outpatient buprenorphine maintenance. Participants will undergo outpatient visits at 1, 2, 3, 4, 6, and 8 weeks post-dosing session at the BPRU for monitoring of AEs, clinical status, treatment adherence, and to receive a weekly supply of buprenorphine. All buprenorphine procedures will be open label and will follow standard-of-care practices.

Sample size will be adaptively assessed during the study. A Bayesian sequential design will be used to continuously gather evidence in the form of a Bayes factor (BF) to assess the hypothesis that high-dose psilocybin is superior to very low dose. If the BF is greater than 6, the evidence will meet the criteria for success. If the BF is less than 1/6, the evidence will meet the criteria for failure. This analysis will be performed at the minimal sample size of 20, and after every 10 additional participants until a maximum of 90 participants. Based on an expected absolute risk reduction (ARR) of 30%, approximately 50 completed participants will be needed for the study.

We anticipate consenting up to 500 participants (some of whom will not pass the in-person screenings), in order to achieve up to 90 individuals who complete study procedures through to the primary endpoint assessments (2-months post experimental session). Dropout during the initial stages of buprenorphine induction can be high. One study found 24% dropout after the first week of buprenorphine induction (Bell et al., 2009). In a buprenorphine induction study (Huhn et al., 2022; IRB00198426) involving both induction onto buprenorphine and taper off of buprenorphine, 92% completed the 4-day buprenorphine taper, but only 65% completed the following 4-day post-taper period. We anticipate less dropout compared to the above studies as participants will be maintained on buprenorphine rather than tapered off in addition to psilocybin procedures unique to this study.

##### Example Timeline (visits explained in following sections):

- Prescreening, Consent, Completion of Screening*
- 1-2 weeks after screening: Buprenorphine induction*
- 1-4 weeks before experimental session: Preparatory sessions
- Experimental drug administration session
- Day after experimental drug session follow-up
- 1 week post-experimental drug session follow-up
- 2 week post-experimental drug session follow-up
- 3 week post-experimental drug session follow-up
- 4 week post-experimental drug session follow-up
- 6 week post-experimental drug session follow-up
- 8 week post-experimental drug session follow-up (primary outcome measurement)

Subjects will then be referred to an outpatient buprenorphine provider and undergo long-term follow-up at 3 and 6 months post-experimental session:

- Month 3 follow-up
- Month 6 follow-up

*If participants have either recently started or completed a buprenorphine induction with an outside provider, they will be prescreened and consented and proceed directly to the preparatory phase of the study, which will take place 1-3 weeks prior to the experimental drug session.

##### Screening Visits:

Volunteers who have either recently completed an outpatient buprenorphine induction (past 3 weeks) or are interested in pursuing an outpatient buprenorphine induction with a study team clinician will be screened via telephone and/or an online prescreening survey to determine whether they meet major inclusion/exclusion criteria, and thus whether they are eligible for an in-person screening session. Individuals will not sign the consent form before telephone screening. It would not be practical to mail individuals a consent form for the telephone screen because we believe that individuals could find this inconvenient and may not respond, and also some individuals might be unwilling to provide their mailing address.

Volunteers who do not fail pre-screening will be invited to the BPRU on the Johns Hopkins Bayview Campus for in-person screening. Study team members will work to obtain all relevant clinical information related to outpatient buprenorphine induction in advance of the in-person screening visit, which will be reviewed and verified by a study team clinician in order to assess eligibility. Eligible participants who have not yet initiated a buprenorphine induction will meet with a study team clinician and undergo a standard of care buprenorphine induction as would be performed in the community that will take place over the course of 1-2 weeks. In-person visits will be scheduled at the Behavioral Pharmacology Research Unit (BPRU) at the Johns Hopkins Bayview Medical Center.

Volunteers who fail screening at any point but who, in the judgment of the investigators, might be eligible for a future study will be asked to complete IRB-approved HIPAA-IRB Form 3 “Authorization to contact you about future research studies.” Volunteers' files will be kept in a locked room and treated as confidential research material. All data will be collected using the unique identification code numbers assigned to each volunteer upon entry to the study. No individual identifiable information will be released without written authorization. These procedures have been used in the past to protect confidentiality of study data and no instance of loss of confidential information has occurred.

Informed consent may be obtained via teleconsent methods, or at the beginning of the in-person screening visit at the BPRU. DocuSign will be used to document written informed consent for those completing teleconsent. A copy of the IRB approved Informed Consent document, notice of HIPAA privacy practices, and HIPAA form 3 will be provided to the participant prior to consent either via email, fax, or physical mail. Participants will be allowed to take as much time as necessary to decide whether or not to sign the consent form. Study staff will discuss the consent form with the participant after the participant has read the consent form. Study staff will ask questions to assess the individual’s understanding of the consent form. Participants may take the consent form home to review and return to sign consent if they wish. All data will be collected using unique identification codes assigned to each participant upon entry to the study. No individual identifiable information will be released without written authorization.

Following consent, participants will complete a series of measures during the in-person screening visit to establish study eligibility, if not already recently obtained by their outpatient physician and provided to study team in advance*.* If records of these tests have not already been provided by their outpatient physician and verified by our study clinicians, participants will provide a 30 cc blood sample that will be tested for medical eligibility (e.g., complete blood count and comprehensive metabolic panel). All participants will provide a urine sample that will be tested for evidence of opioid and other drug use and pregnancy (when applicable), regardless of whether this has already been recently performed in the outpatient setting. All participants will complete a medical history with study team clinicians to determine final study eligibility. Physician examinations will be completed by our study team physicians during screening, if not already recently completed by outpatient physician, with records reviewed by our study team physicians. All physical examinations must include a screening electrocardiogram (ECG) to assess for acute cardiac abnormalities. As stated above, if participants are able to provide the above information from a recent outpatient medical visit and these records have been reviewed and verified by a study team clinician, then these can suffice in lieu of collecting this at the BPRU. Participants will complete an appropriate medical release form in order to provide this information. In addition to medical history and physical exam, participants will also complete a personal and family medical history questionnaire, psychiatric/psychological assessments (e.g., the Mini-International Neuropsychiatric Interview and the SCID-5 module for substance use disorders).

As per standard BPRU screening procedures, in-person screening physical examination and ECGs will be performed by BPRU medical staff (nurse, mid-level provider, or physician). Normal ECGs will be reviewed by a licensed physician at the BPRU. Any abnormal ECG (identified as such either by automatic readout or by the BPRU physician) will be interpreted by a cardiologist credentialed to read and interpret ECG tracings. Under an MOU with GBMC, the cardiology group at GBMC, which is composed of Johns Hopkins University faculty and Johns Hopkins Clinical Associates, and who are also credentialed at JHH to read ECGs, will serve as the primary readers of the BPRU’s abnormal ECGs. Under this agreement, a reading of “sinus bradycardia” with a heart rate equal to or greater than 55 bpm, and no other indicated abnormality, will not necessitate a reading by the GBMC cardiologist. In the case of an abnormal ECG, we will place a copy of the formal read/interpretation of the ECG from the cardiologist in the study regulatory/participant binder, and, if applicable, we will provide a note in the research record for any participant that was counseled or referred for additional testing/treatment. Any counseling or referral subsequent to an abnormal reading will be performed by a physician who is a study team member.

##### Study Phases:

###### Buprenorphine Induction (outpatient setting, 1-2 weeks after screening):

Participants who have not already initiated or completed an induction by an outside provider will be offered to complete a buprenorphine induction with a study team clinician, with an expected duration of 1-2 weeks. Once this induction is complete, participants will then proceed onwards to the preparatory phase of this study (see below). Participants who have already initiated or completed a buprenorphine induction with an outside provider may be prescreened, screened, consented, and then may proceed directly to the preparatory phase of this study (see below). Although this outpatient induction pathway is specific to this proposal, all other subsequent study procedures closely resemble IRB00344281 (“BIPOD”).

Standard of care outpatient buprenorphine induction is outlined in numerous publicly available guidelines from professional associations such as the American Society for Addiction Medicine (Kampman et al., 2015) and the Substance Abuse and Mental Health Services Administration (SAMHSA)’s Providers Clinical Support System (Egan et al., 2010). Although our previous proposal (IRB00344281) employs an inpatient induction for improved standardization and monitoring and the inclusion of buprenorphine-naïve participants, the vast majority of buprenorphine inductions occur in the outpatient setting, patients frequently require numerous trials of buprenorphine before achieving longer-term compliance with treatment and abstinence (Finch et al., 2007; Lee et al., 2009; Magura et al., 2007).

Buprenorphine induction will proceed as per usual clinical care and will not be protocolized. Outpatient induction begins with the prescription of 2 mg and 8 mg Suboxone^®^ filmstrips (buprenorphine/naloxone) or buprenorphine HCl SL tablets , with materials and education provided to patients for self-administration and titration practices in the outpatient setting that serve to minimize discomfort associated precipitated withdrawal (Rosado et al., 2007). These educational materials are standardized and are publicly available, with the Substance Abuse and Mental Health Services Administration (SAMHSA)’s Providers Clinical Support System (PCSS) serving as a leading representation of standard of care (Egan et al., 2010) Subsequent administration and titration over the following 1-2 weeks is accomplished through close monitoring and bidirectional communication between the patient and the outpatient buprenorphine provider, according to clinical judgment as seen in standard of care practice, taking into account the degree of withdrawal the participant is experiencing. Patients generally may receive up to a maximum dose of 24 mg daily by the completion of outpatient induction.

###### Preparatory sessions (1-4 weeks before experimental drug session):

Procedures for preparation, the conduct of the experimental drug administration session, and aftercare/integration meetings will follow standard guidelines (Johnson et al., 2008) and will be similar to procedures used in our previous (Griffiths et al., 2006, 2008, 2011, 2016, 2018; Johnson et al., 2014; Carbonaro et al., 2018; Barrett et al., 2020; Davis et al., 2020) and ongoing studies with psilocybin (e.g., IRB# NA_00016166, IRB00182516, IRB00175915, IRB00233684, IRB00251021). Participants meet with session facilitators on 2-4 occasions for a minimum of 4 hours and maximum of 8 hours of contact with the participant for preparatory sessions over a 1-4 week period. Following the experimental drug session participants will meet with study staff for debriefing one to three days after the dosing session for next-day integration and will continue meeting with staff at weekly intervals (see Integration Sessions below).

The facilitators that conduct preparatory sessions will also conduct the subsequent experimental drug administration session and integration sessions. At least one of the facilitators will be a masters-level or greater licensed mental health practitioner. Some flexibility in scheduling will be allowed to account for unexpected absences such as travel commitments or illnesses. In addition to providing information about psilocybin and expected effects, an important purpose of the participant-staff meetings is to develop rapport and trust, which we believe helps minimize the risk of fear or anxiety reactions during the psilocybin session. Additional meetings and contact hours (up to 8 hours) will be scheduled if it is judged necessary to establish rapport and trust. The participant’s life history and current situation in life will be reviewed. Intentions and expectations for the psilocybin session will be discussed.

###### *Overdose Education:*

Participants will also complete a brief opioid overdose prevention computerized education session during a preparation session. We will administer an intervention developed in a previous NIDA-funded study (R21DA035327) that has shown efficacy in improving overdose knowledge among persons using non-medical opioids and using opioids for pain management (Dunn et al., 2017; Huhn et al., 2018). All participants will also receive an intranasal naloxone kit (Narcan®), and participants will be instructed on its use. Any participant who leaves the study prematurely will still have received overdose education and naloxone.

###### Experimental Drug Administration (at BPRU)

###### Conduct of Experimental Drug Administration Sessions:

The experimental drug session will occur after the participants have completed the preparatory phase. Procedures for psilocybin administration and the conduct of the session will follow standard guidelines (Johnson et al., 2008) and will be similar to procedures used in our previous (Griffiths et al., 2006, 2008, 2011, 2016, 2018; Johnson et al., 2014; Carbonaro et al., 2018; Barrett et al., 2020; Davis et al., 2020) and ongoing studies with psilocybin (e.g., IRB# NA_00016166, IRB00182516, IRB00175915, IRB00233684, IRB00251021). Participants will be given a low-fat breakfast (e.g. 300-500 calories) before reporting to the BPRU for the session. Before capsule administration, the participant will have vital signs measured. In addition, a urine pregnancy test will be conducted for all females of childbearing potential. A negative pregnancy test will be required in order to continue in the study. Participants and staff will also complete pre-session questionnaires as described in Section 7. Before each dosing session, study personnel will interview the participant. If the investigator believes that the session is contraindicated, the session will be canceled or postponed.

Psilocybin will be administered in opaque gelatin capsules with approximately 100 ml water. Two study team members, under the supervision of the investigators, will be present in the room and available to respond to participants’ physical and emotional needs during the full course of psilocybin effects and for at least 6 hours (allowing for brief bathroom or lunch breaks for one facilitator at a time). As described in more detail in Section 8b (Minimizing risks), a physician on site on the study team will be immediately available via pager or mobile phone for at least 3 hours or until the peak effects of psilocybin have subsided, whichever is longer.

During the session, participants will lie on a couch, wear eyeshades, and listen to a previously curated playlist of music through headphones. The participant will be encouraged to focus her or his attention inward. The eyeshades and music are intended to encourage this inward reflection. Vital signs and measures of the intensity of behaviors, signs, and reported symptoms will be assessed throughout the day by session facilitator (see section 7b. Measures taken throughout the experimental drug administration session).

At the end of the experimental session, participants will complete questionnaires designed to assess acute subjective experiences associated with the experimental drug administration session (see Section 7). Subjects will also be asked to write a narrative description of the experience of the session before their next in-person meeting.

###### Maintenance Phase (Weeks 1-8 after experimental drug administration)

After the experimental drug session, participants will receive a 10-day supply of take-home SL buprenorphine/naloxone prescribed by a study team clinician. A 10-day supply will allow the flexibility for a participant to reschedule an appointment should this be required without running out of buprenorphine. Participants will complete weekly follow-up visits, during each of which they will receive an additional 10-day supply of buprenorphine, until 4-weeks post-dosing session. At the 4-week and 6-week visits, participants will receive a 20-day supply of buprenorphine (to allow for 2 weeks supply plus additional medication to allow for reasonable flexibility to reschedule follow-up visits if needed). During these visits, they will complete psychological questionnaires and cognitive tasks, provide a urine sample that will be tested for illicit substance use and pregnancy and report on adverse events (AEs). AEs can also be reported via phone at any point in the study.

If participants choose to discontinue buprenorphine, they will be offered to be tapered off buprenorphine according to standard clinical practice under the care of a study physician.

###### Integration Sessions:

During the meetings with the session facilitators after the dosing session (Integration Sessions 1–5), participants will complete additional questionnaires. During Integration Session 1 (the visit immediately following a 30 mg psilocybin or 1 mg psilocybin session), the facilitators will also complete questionnaires retrospectively rating various behaviors and experiences observed on the session day and reported by the participant during the meeting, and participants will be asked to discuss the narrative description of their experimental drug administration session. Additional contact hours may be scheduled if it is judged that the participant would benefit from further meetings with study staff to discuss experiences from the session. Following the last Integration Session, participants will be transitioned to follow up.

###### Follow-up Phase

If applicable, outpatient providers will be contacted and aware prior to enrollment into this study, and participants will be referred back to their community buprenorphine providers at the 8-week post-experimental drug session visit. Participants who did not have an outpatient buprenorphine provider will be referred to one in the community. Subsequent study visits will be 3 and 6-months after the experimental drug administration session. As stated above, participants who decline referral to further outpatient buprenorphine treatment in the community entirely will be offered to be tapered off buprenorphine according to standard clinical practice under the care of a study physician or the outpatient provider who completed the buprenorphine induction.

**Session Facilitator Telephone Meetings:** In order to provide ongoing clinical support after the session experiences, telephone discussions may occur throughout study participation if it is judged that this additional support would be helpful.

**Video and audio recordings:** To permit objective assessment of participants and of facilitator-participant interactions, video and audio recordings may be taken during preparation, experimental drug administration sessions, integration, and follow-up sessions. These may be reviewed by investigators and these recordings may provide a rich source of additional data about subject comments and behavior during the session that may be useful in characterizing the effects of psilocybin. Video and audio recordings will be treated as confidential research materials and will be stored in locked offices and on password-protected, HIPAA compliant systems. Some sessions may occur via telephone or video conferencing (e.g. if a participant is unable to travel to our study site for an integration session or for a follow-up qualitative interview). Such sessions may be recorded using an encrypted video format (e.g. JH Zoom or Teams).

**Collection and storage of electronic information:** All questionnaire material will be collected using JHM Qualtrics, and downloaded to a JH Sharepoint folder. Study-related documents, including PHI, will only be stored and processed within a JH Sharepoint folder or using computers owned by Hopkins. All such computers use full-disk encryption, OS- or app-level firewalls, anti-malware software, and are deployed in full compliance with JH standards.

**Covid-19 Precautions:**

All study procedures will adhere to current Covid-19 guidance as determined by the JHU School of Medicine.

All study meetings except experimental drug administration sessions will have the option to be completed remotely using a secure online, HIPAA-compliant platform such as JH Zoom or Teams.

Participants will be provided an information sheet about COVID-19 per JH SOM Research Visit Guidelines, as well as information about personal protective equipment (PPE) requirements for their upcoming visit. Participants will be encouraged to socially distance per national and regional guidelines. Written informed consent will be updated to reflect the measures described herein.

**Prior to in-person visits**

**Orienting participants**: Participants will be provided an information sheet about COVID-19 per JH SOM Research Visit Guidelines, as well as information about personal protective equipment (PPE) requirements for their upcoming visit.

**Screening**: Participants will complete a pre-visit COVID-19 symptom questionnaire within 24 hours of their visit, and/or be screened with a symptom questionnaire upon arrival at the Behavioral Pharmacology Unit (BPRU). The screening questionnaire will assess for possible COVID-19 symptoms including:

- Elevated body temperature
- Presence of cough
- Loss of smell or taste
- Presence of fatigue or general malaise
- Presence of headache
- Presence of body aches
- Adherence to social distancing guidelines
- Known contacts with an individual
- Engagement in high-risk behaviors (e.g. participation in large gatherings without social distancing or use of PPE)

The screening questionnaire may be subject to change based on new information about COVID-19. Body temperature measurement will also occur upon arrival at the BPRU.

**During in-person visits**

We will follow all current JHU guidelines for COVID mitigation (e.g. PPE and social distancing when necessary). This may include using encrypted two-way synchronous audio or video communication when possible in order to minimize face-to-face contact.

The following additional precautions will be used to reduce the risk of transmission of SARS-CoV-2 on the experimental drug session day:

- All facilitators will be vaccinated.
- A washable couch cover will be used and cleaned between participants.
- Headphones will be sanitized between participants, or disposable headphone covers will be used.
- Disinfecting UV light devices or HEPA air filtration may be used in session rooms between participants.

**Contingencies**

**Pre-visit screening:**

- If the screening questionnaire completed prior to arrival is clinically concerning for active COVID-19, participants will be provided information on how to obtain SARS-CoV-2 testing. A negative test will be required prior to any in-person visit.
- If clinically concerning symptoms or elevated body temperature are identified on arrival to the BPRU, participants will be provided with information about where to obtain SARS-CoV-2 testing or clinical care as needed. JH SOM guidelines for care of persons under investigation (PUIs) will be followed.

**SARS-CoV-2 testing:**

- If a staff member tests positive: In the event a study staff member tests positive for active SARS-CoV-2 viral infection, they should immediately discontinue all in-person study activities until cleared to resume work according to current CDC guidelines (accessible at: <https://www.cdc.gov/coronavirus/2019-ncov/hcp/return-to-work.html>). To the extent that the staff’s study activities can be performed remotely or without contact with subjects, such work may continue uninterrupted.
- If a session facilitator tests positive: If a SARS-CoV-2 test returns positive for a facilitator, a suitable alternate facilitator will be found for the drug administration session. In the event a facilitator tests positive for active SARS-CoV-2 viral infection, they will immediately discontinue all in-person study activities and should follow guidelines above for study staff testing positive for SARS-CoV-2. Staff will return to work per JH occupational health recommendations.
  - When a facilitator-paired subject has been assigned and a facilitator subsequently tests positive for SARS-CoV-2, a replacement facilitator may be assigned so that the subject may continue progressing through the study, subject to the other facilitator requirements (e.g. male-female dyad, degree requirements, training, etc.).
- Participant tests positive: In the event that a participant tests positive for SARS-CoV-2 prior to the drug dosing day, their study participation will be suspended. A decision about whether the participant can resume study participation or be re-screened will be made by the study team. CDC guidelines for SARS-CoV-2 recovery will be followed to determine SARS-CoV-2 recovery.

b. **Study duration and number of study visits required of research participants.**

Before enrollment and during screening, study team members will work with potential participants to complete pre-screening and obtain and verify relevant clinical documentation related to recent buprenorphine induction (with start dates verified to be 1-2 weeks prior to consent). After being consented and enrolled in the study, subjects will begin the preparatory phase, which consists of 2-4 study visits over 1-4 weeks. Participants will then complete an experimental drug administration visit, followed by an 8-week outpatient buprenorphine maintenance phase. The primary outcome will be collected at the 8-week post-experimental drug session follow-up visit, and longer-term follow-up visits will occur at 3 and 6 months. Thus, participants may remain in the entire study for up to a total of 7-9 months (depending on whether outpatient buprenorphine induction was performed by a study team clinician or by an outside provider, and depending on the number of preparatory visits needed, and related scheduling).

c. **Blinding, including justification for blinding or not blinding the trial, if applicable.**

Participants and study staff will be blinded to 30 mg psilocybin vs 1 mg psilocybin conditions to better differentiate the effect of psilocybin from the significant social support participants will receive during the trial as well as to minimize allegiance and expectancy effects.

d. **Justification of why participants will not receive routine care or will have current therapy stopped.**

Not applicable. Participants will undergo buprenorphine induction in the outpatient setting under the care of an outpatient buprenorphine provider prior to entering the study, or undergo a typical buprenorphine induction under the care of a study physician. During the maintenance phase (up to 8 weeks following the experimental drug session) buprenorphine will be prescribed by the study physician. At the long term follow-up phase, participants will be sent back to the care of their previous outpatient buprenorphine provider (if applicable) or referred to one in the community. If patients, at any point, wish to discontinue buprenorphine maintenance, they will be offered to be tapered off buprenorphine according to standard clinical practice under the care of a study physician or the outpatient provider who completed the buprenorphine induction, which is standard of care for patients with OUD.

In short, participants will receive buprenorphine as routine care of OUD, and no aspect of buprenorphine administration is experimental.

e. **Justification for inclusion of a placebo or non-treatment group.**

This study will include a very low dose psilocybin (1 mg) group to better establish effects of psilocybin in the study population. This very low dose control has been used in a number of other clinical trials of psilocybin (Carhart-Harris et al., 2021; Goodwin et al., 2022; Griffiths et al., 2016). This dose is largely pharmacologically inactive but may mitigate expectancy effects as all participants will be aware they will receive psilocybin. Inclusion of a very low dose control group will not incur significant risks to participants as they will receive standard of care treatment as part of this study with subsequent referral to a buprenorphine provider in the community.

f. **Definition of treatment failure or participant removal criteria.**

A subject may be removed from the study if: 1) Medical personnel believe that the participant has become not medically suitable, based on exclusion criteria or other medical judgments; 2) Study staff judge that the participant is not psychologically ready at the time of a scheduled drug session or that insufficient rapport has been established to assure safety or scientific integrity; 3) The participant has not reliably attended scheduled appointments or has not complied with data collection procedures.

g. **Description of what happens to participants receiving therapy when study ends or if a participant’s participation in the study ends prematurely.**

The participant will continue care with his or her outpatient provider, who will determine the subsequent course of treatment. Any participant who develops suicidal ideation with intent, any form of self-harm or suicidal behavior, or about whom the Principal Investigator or a study physician have safety concerns may be withdrawn from the study and treated as clinically appropriate. All participants will be referred to an outpatient buprenorphine provider following the 8 week follow-up appointment.

Should they require a referral to an additional mental health professional, this will be done. Study staff will follow-up regularly with these individuals until either symptoms have returned to baseline or the individual is under the care of a qualified mental health clinician. Otherwise, following study completion or dropout, participants will continue care with their substance abuse treatment provider, who they are expected to see regularly during study participation.

### 5. Inclusion/Exclusion Criteria

#### 6. Inclusion Criteria:

- Age 21-70 years
- Have given written informed consent
- Meet DSM-5 criteria for OUD
- No antidepressant medications for approximately 5 half-lives prior to enrollment
- Willing to undergo buprenorphine induction, or has undergone buprenorphine induction in the past 3 weeks.
- Reports previous buprenorphine maintenance
- Urine toxicology positive for an opioid
- Has access to stable housing
- Can read, write, and speak English fluently
- Be judged by study team clinicians to be at low risk for suicidality
- Have limited recent use of classic psychedelics (no use in the past year).
- Expresses a desire for sustained recovery from disordered opioid use.

#### 7. Exclusion Criteria:

**General medical exclusion criteria:**

- Women who are pregnant, nursing, or not practicing an effective means of birth control
- Cardiovascular conditions: hypertension with resting blood pressure systolic >139 or diastolic >89, angina, heart rate > 99, a clinically significant ECG abnormality (e.g., atrial fibrillation, QTc > 450), TIA in the last 6 months stroke, peripheral or pulmonary vascular disease, cardiac valvulopathy
- Epilepsy
- Insulin-dependent diabetes; if taking oral hypoglycemic agent, then no history of hypoglycemia
- Currently taking on a daily basis any medications (including herbal substances and supplements) with a central nervous system effect on serotonin, including serotonin-reuptake inhibitors and MAO inhibitors.
  - For individuals who have intermittent or PRN use of such medications, psilocybin sessions will not be conducted until at least 5 half-lives of the agent have elapsed after the last dose.
- Currently taking efavirenz, Acetaldehyde dehydrogenase inhibitors such as disulfiram (Antabuse), Alcohol dehydrogenase inhibitors, or UGT1A9 inhibitors or UGT1A10 inhibitors such as phenytoin, regorafenib, eltrombopag.
- Currently taking methadone or naltrexone.
- Currently on longstanding buprenorphine maintenance (3+ weeks post-induction)
- Naïve to buprenorphine
- Reports of significant adverse events (severe withdrawal, medical complications, hospitalization) during previous buprenorphine induction(s).
- Unable or unwilling to discontinue acid-reducing agents or major metabolizing enzyme inhibitors for 5-half lives prior to the experimental dosing session.
- Have a seizure disorder, multiple sclerosis, history of significant head trauma, CNS tumor, movement disorders or any neurodegenerative condition.
- Morbidly obese (>100 lbs above ideal body weight, or BMI >=40, or BMI >=35 with high blood pressure or diabetes)
- Body weight < 45 kg
- Be judged by a study team clinician to be at risk for moderate or severe alcohol or benzodiazepine withdrawal.
- Allergic to buprenorphine
- For blood samples, the following lab values will be exclusionary: transaminases greater than x2 the upper limit of normal lab reference range, hemoglobin less than 11 g/d, and creatinine clearance < 40 ml/min using the Cockraft and Gault equation.

**Psychiatric Exclusion Criteria:**

- Current or past history of meeting DSM-5 criteria for Schizophrenia, Psychotic Disorder (unless substance-induced or due to a medical condition), Bipolar I or II Disorder or Major Depression with psychotic features.
- Have a first degree relative with schizophrenia, psychotic disorder (unless substance induced or due to a medical condition), or bipolar I disorder.

Cardiovascular screening:

Blood pressure will be taken while subjects are at rest and have been seated or supine for at least 5 minutes. As recommended by the Joint National Committee on Prevention, Detection, Evaluation and Treatment of High Blood Pressure, these assessments will involve the average of 2 readings separated by two minutes. If the first 2 readings differ by more than 5 mm Hg, 2 additional readings will be obtained and averaged. Because it has been our experience that time-to-time blood pressure readings with the automated equipment can be variable due to measurement artifact, any reading that initially exceeds our threshold value will be reassessed twice within 4 minutes to assure accuracy. To qualify for the study, the mean values of the assessment occasions will not exceed 139 mm Hg systolic, 89 mm Hg diastolic, and 99 beats per minute.

### 8. Drugs/ Substances/ Devices

a. **The rationale for choosing the drug and dose or for choosing the device to be used.**

**Psilocybin dose:** This study will administer fixed doses of 30 mg psilocybin purchased from the Usona institute as bulk product which will be encapsulated in the BPRU pharmacy in size 0 gel caps with microcrystalline cellulose and 1 mg psilocybin identically encapsulated in the BPRU pharmacy as control. Prior research in our group has shown that a dose in this range is safe (Griffiths. et al., 2006; Griffiths et al., 2011). In several different studies conducted over the past 15 years, we have safely administered psilocybin doses as high as 30 mg/70 kg to approximately 189 volunteers (Griffiths et al., 2006, 2011, Carbonaro et al. 2018; Barrett; Johnson et al., 2014; ongoing studies). Other sites have similarly used psilocybin doses in this range in clinical studies of addiction (Bogenschutz et al., 2014; 2022), including up to 40 mg/70 kg. In Bogenschutz et al. (2022) doses up to 63 mg were safely given.

Per the CDC the average American male is 89.8 kg, and the average American female is 77.4 kg (Fryar et al., 1999). Thus, a dose of 30 mg/70 kg would equate to 38.6 mg for the average American male and 33.2mg for the average American female. These are in the range of our proposed fixed doses. Brown et al (2017) safely administered oral psilocybin 0.6 mg/kg given to 10 healthy participants. Such a dose equates to 53.9 mg for the average male and 46.4 mg for the average female, and no serious physical or psychological adverse events occurred during dosing or the 30 days after. In our laboratory’s prior studies with weight-based dosing, we have used a maximum cut-off of 50 mg psilocybin (highest absolute dose given was 49 mg). Thus, the proposed doses are well within the range that we have used in our studies.

Although to date, the majority of our trials with psilocybin have used weight-adjusted dosing to maintain consistency in drug effects between participants of varying body weights, other investigators have and are administering fixed doses of psilocybin in their clinical trials (Carhart-Harris et al., 2016), IRB # IRB00182516. We have recently conducted a secondary analysis to assess the relationship between weight-adjusted doses of psilocybin and subjective drug effects (including mystical and challenging effects and intensity), with findings suggestive that fixed dosing may be as effective as weight-adjusted dosing for future clinical trials of psilocybin. Data were pooled from seven studies conducted at Johns Hopkins University School of Medicine between 2000 and 2017 in which participants were administered psilocybin doses from 20 mg/70 kg to 30 mg/70 kg (total N = 250). Relationships between body weight-adjusted psilocybin dose administered and subjective effects were examined using multivariable linear regression in participants receiving a high dose (30 mg/ 70 kg) of psilocybin (n = 172). Data from a subset of individuals who received an absolute dose between 23 and 27 mg (inclusive) of psilocybin were re-analyzed separately (n = 97) by the same methods to approximate fixed dosing. In the subset of individuals receiving absolute doses of 23 to 27 mg, no significant associations were found between subjective effects and body weight."  Phase 3 registration trials of psilocybin for the treatment of mood disorders have been approved by the FDA and EMA with an absolute dosing regimen, rather than weight-based dosing

*Buprenorphine*: Buprenorphine will be administered in the form of buprenorphine/naloxone SL filmstrips or buprenorphine HCl SL tablets, prescribed in the outpatient setting during induction, during maintenance (by study team clinician) and in long term follow-up (per a buprenorphine provider in the community). This is standard of care for the treatment of OUD and it will be used according to that indication and clinical judgement in this study. The buprenorphine/naloxone maintenance phase will be open-label and is not experimental. Participants undergoing buprenorphine induction with a study team provider will be inducted onto buprenorphine with a target dose range of 8-24 mg over the course of 1-2 weeks. Starting with the preparatory phase, all prescribing of buprenorphine for all study participants will be conducted by study team clinicians, and dose will be continued and adjusted as needed during the maintenance phase in accordance with standard clinical practice. After eight weeks, participants will be referred a buprenorphine provider in the community. If induction was completed by an outside provider, participants will be referred back to that provider.

b. **Justification and safety information if FDA approved drugs will be administered for non-FDA approved indications or if doses or routes of administration or participant populations are changed.**

Not applicable.

c. **Justification and safety information if non-FDA approved drugs without an IND will be administered.**

Not applicable. We have obtained a new IND for this study. Our group has successfully obtained INDs for psilocybin previously.

### 9. Study Statistics

#### a. Primary outcome variable.

The primary outcome variable will be non-buprenorphine opioid abstinence as verified by urine toxicology at each visit and Timeline Follow Back (TLFB). These will be assessed at the 8-week timepoint for the previous 3-weeks. Missing values will be presumed positive.

**Timeline Follow Back (TLFB) for Opioids and Other Drugs**: This is a self-report of drug use per day. The TLFB is a procedure frequently used in addiction research that asks participants to retrospectively quantitate their use of drugs.

**Urine toxicology:** Urine samples will be collected at each study visit and screened broadly for illicit drug use including opioids via an outside medical laboratory. Quantitative buprenorphine levels will also be collected following induction to gauge whether buprenorphine is being taken.

A co-primary outcome will be treatment retention at 8 weeks, as indicated by participants making all follow-up visits, indicating they are taking buprenorphine and with urine toxicology positive for buprenorphine. Further co-primary outcomes are number of days of illicit opioids used and number of negative urine toxicologies.

#### b. Secondary outcome variables.

*Secondary drug abstinence outcomes:* Secondary outcomes that are equivalent to the primary outcome will be investigated for other drugs including benzodiazepines, cocaine, etc. In addition point prevalence opioid abstinence at 8 weeks (evidenced by no past-week use of opioids on TLFB and negative urine toxicology), , and proportion of patients meeting criteria for DSM-5 OUD at the 8 week endpoint will be examined as a secondary outcomes.

**Longitudinal Measures:** Please see summary table below for specific timing of administration.

*World Health Organization Quality of Life-BREF (WHOQOL-BREF):* This 26-item scale assesses several domains of life quality including social, physical, financial domains and is the most commonly used measure to assess quality of life in individuals with addictions (World Health Organization, 1996).

*Assessment of depression and anxiety:* Measures at baseline and throughout the study to assess symptoms of depression and anxiety will include the Beck Depression Inventory II (BDI-II; Beck et al., 1996) and the State-Trait Anxiety Inventory (STAI Form Y, Spielberger, 1983).

*Pittsburgh sleep quality index:* A scale designed to measure the quality of sleep in clinical populations that is widely used in clinical research (Buysse et al., 1989).

*Opioid Craving Scale:* This is a brief 3 item questionnaire that assesses craving for opioids and predicts opioid use (McHugh et al., 2014).

*Short Opiate Withdrawal Scale (SOWS-Gossop):* (Gossop, 1990): A 10-item self-report withdrawal scale that measures items on a Likert scale and has been accepted by the FDA as measuring clinically meaningful changes in opioid withdrawal.

*Clinical Opiate Withdrawal Scale (COWS):* (Wesson & Ling, 2003): An 11-item scale that includes some self-report items (e.g., muscle aches, nausea) and observer-rated measures of opioid withdrawal rated on unique ordinal scales.

*Assessment of tobacco use:*

Carbon Monoxide Breath Measure: assessed using expired air samples (e.g., Bedfont Smokerlyzer) is an objective, non-invasive method to detect recent smoking (within the last 24 hours).

Fagerström Test for Nicotine Dependence (FTND): This 6-item questionnaire is widely used to characterize the level of dependence of cigarette smokers (Heatherton, Kozlowski, Frecker, & Fagerström, 1991).

Timeline Follow Back (TLFB) for Smoking: This is a self-report of cigarettes per day. The TLFB is a procedure frequently used in addiction research that asks participants to retrospectively quantitate their use of tobacco or other drugs. This is the same TLFB as mentioned above for smoking and other drugs, but we are noting here that the smoking data from this measure will be specifically used for examining potential changes in tobacco/nicotine use.

*Brief Pain Inventory (BPI):* The BPI is a 9-item questionnaire designed to rapidly assess the severity of pain and its impact on functioning. Higher scores (0-10) indicate higher perceived pain.

*Clinical Global Impression Scale* (CGI; Guy, 1976): The CGI is a two-part clinician-administered rating scale developed for use in clinical trials to provide brief global assessment of illness severity in psychiatric disorders (Guy, 1976). It is comprised of two items, the CGI-Severity (CGI-S) and the CGI-Improvement (CGI-I), which ask the clinician to rate the relative severity and relative improvement (if applicable) of illness on a seven-point scale.

*Visual Effects Questionnaire:* This questionnaire is used to assess any persistent perceptual effects resulting from sessions. Specifically, it assesses the occurrence of various visual phenomena such as changes in color intensity, after-images, and apparent movement of stationary objects.

*Persisting Effects Questionnaire:* This questionnaire was developed to assess attributions that participants retrospectively make with respect to the drug session experiences (Griffiths et al., 2006, 2008, 2011).

Patient global impression of improvement (PGI-I)- The PGI-I was developed for use in National Institute of Mental Health sponsored clinical trials in order to broadly define participant progress/improvement (Guy 1976).

*Working Alliance* - At the final preparatory session before the experimental drug session and one month following, participants will complete a 12-item measure of therapeutic alliance: The Working Alliance Inventory-Short Revised (Hatcher & Gillaspy, 2006).

*Short Schwartz Value Scale (SVS):* This 10-item questionnaire is a multidimensional self-report measure assessing the relative importance of various life values (Linderman and Verkasalo, 2005; Schwartz, 1992, 1994).

*Opioid purchasing task:* This task will measure hypothetical purchase of opioids using a purchasing task in which the participant designates the number of units of opioids to be purchased at various prices (Jacobs and Bickel, 1999).

*Self-reported overdose:* Participants will be asked whether and how many times they have overdosed since the previous visit.

*Consciousness attribution questionnaire:* A set of 10 Likert-type questions that assess attribution of consciousness to a range of living and non-living entities. Assessed at baseline, 1-week post-dose, 1 month post-dose, and 3 months post-dose (Nayak & Griffiths, 2022).

*Belief change measures:* A variety of measures of belief change, previously queried in Nayak et al., (2022) will be included. These include items from the Mind-body Relationship Scale, which is believed to assess mind-body dualism (Riekki et al., 2013), the Revised Paranormal Belief Scale (Tobacyk, 2004), the Free Will Inventory (Nadelhoffer et al., 2014), beliefs about one’s overall spiritual or religious belief system and in the existence of: hidden meaning and purpose in the world, continuance of consciousness after death, consciousness of the universe, free will, the capacity for some people to influence physical events through non-physical processes

*Reversal learning task:* In this 20 minute task, participants will be presented with the choice of two visual stimuli. Upon selecting a stimulus, they will receive feedback on the value of their selection. One stimulus has a greater probability than the other of yielding higher value. Periodically, the value of the stimuli will reverse. This task is able to provide information on a variety of cognitive parameters, including the learning rates for positive and negative prediction errors (Gershman, 2015).

*The Experiences in Close Relationship Scale – Short Form (ECR-S):* This is a 12-item measure that assesses adult attachment, with scores for attachment anxiety and attachment avoidance (Wei et al., 2007). The term “romantic” was substituted for “intimate”, mirroring other studies of substance use disorders (Stauffer et al., 2019).

*Watts Connectedness Scale:* This is a 19-item scale that assesses three factors: connectedness to world, self, and others, and has previously been used in psychedelic studies (Watts et al., 2022).

*Mentalization Scale (MentS):* This is a 28-item scale that assess mentalizing: “the mental process by which an individual implicitly and explicitly interprets the actions of himself and others as meaningful on the basis of intentional mental states such as personal desires, needs, feelings, beliefs, and reasons” (Dimitrijević et al., 2015).

*Credibility and Expectancy Questionnaire (CEQ):* The CEQ is a validated tool used extensively to empirically evaluate the impact of expectancy and credibility in randomized controlled clinical trials and other research designs (Devilly et al., 2000). We will be using a single item tool derived from the CEQ. Limited-item questionnaires focused solely on expectancy and derived from the CEQ have been previously and successfully used to evaluate the impact of expectancy in studies examining the effects of psychedelics (Kaertner et al., 2021) and also other psychoactive medications (Turner et al., 2002).

Illicit/non-medical drug toxicology: Per the Opioid Use Disorder Core outcomes Set (OUD–COS) for treatment research (a Delphi consensus study), patients are defined as a ‘treatment responder’ if, over a period of time, they provide at least two urine drug screening tests in different weeks that are negative for opioids. Urine samples will be collected at each study visit and screened broadly for illicit drug use, and these results will be utilized to categorize participants into responders or non-responders based on OUD-COS criteria.

**Measures taken throughout the experimental drug administration session (10 min. before capsule administration, and 30, 60, 90, 120, 180, 240, 300 min. after capsule administration);**

*Heart rate and blood pressure:* At 10 minutes before and 30, 60, 90, 120, 180, 240, 300, and 360 minutes after psilocybin administration, heart rate and blood pressure will be monitored for safety and because psilocybin is known to produce modest but reliable elevations in blood pressure (Gouzoulis-Mayfrank, Thelen, et al., 1999; Griffiths. et al., 2006; Hasler et al., 2004).

*Monitor rated overall drug effect:* At the same time points at which the heart rate and blood pressure will be taken, the two study staff will independently complete a rating of overall drug effect).

**Measures taken about 6 hours after psilocybin administration:**

*Mystical Experience Questionnaire* (MEQ; (Barrett et al., 2015; MacLean et al., 2012): This 30 item scale is intended to characterize the impact of single hallucinogen-occasioned drug sessions for common elements of mystical experience (e.g., unity, sacredness, transcendence of time/space, ineffability).

*Challenging Experience Questionnaire* (CEQ27, Barrett et al., 2016): This 27-item instrument was developed to assess challenging emotional, psychological, and physiological effects that may be encountered during altered states of consciousness. Items are answered on a 6-point scale ranging from 0 (none, not at all) to 5 (extreme, more than ever before in my life and stronger than 4).

*Altered States of Consciousness (5DASC):* This questionnaire was developed to assess altered states of consciousness across various pharmacological and non-pharmacological conditions (Dittrich, 1998). A recent psychometric evaluation of this questionnaire (Studerus et al., 2010) supported eleven subscales that were sensitive to psilocybin and related psychoactive compounds (e.g., ketamine). We will use the most recent version of this scale (Dittrich, 1998).

*Awe Experience Scale (AWE-S):* The AWE-S is a 30-item scale querying various facets of the experience of awe (Yaden et al., 2019).

*Psychological Insight Questionnaire:* This 23-item questionnaire assessing psychological insights participants had during the session (Davis et al., 2020).

*Blind assessment:* Participants will complete a form asking whether they believe they had received a high dose of psilocybin or a 1 mg dose with Likert-type responses indicating their degree of certainty. Facilitators will complete an analogous form.

**Measure taken on the first integration visit after dosing sessions:**

*End of Day Questionnaire:* This questionnaire consists of four questions that retrospectively probe the qualitative effects of psilocybin as well as the relative personal meaning, spiritual significance, psychological insight, and psychological challenge of the session experience.

### Table 1. A timeline summary of all measures.

|  | Initial In-Person Screening | Baseline / Initial Prep Assessments | Final Prep | Dosing Session | Integration 1 – Next day | Integration 2 – 1 week | Integration 3 – 2 week | Integration 4 – 3 week | Integration 5 – 4 week | Integration 6 – 6 week | Integration 7 – 8 week | 3 mo. Post Dose | 6 mo. Post Dose |
| --- | --- | --- | --- | --- | --- | --- | --- | --- | --- | --- | --- | --- | --- |
| Columbia Suicide Severity Rating Scale | **X** | **X** | **X** | **X** | **X** | **X** | **X** | **X** | **X** | **X** | **X** | **X** | **X** |
| Timeline Follow Back | **X** | **X** |  |  |  | **X** | **X** | **X** | **X** | **X** | **X** | **X** | **X** |
| Self-reported overdose |  |  |  |  |  | **X** | **X** | **X** | **X** | **X** | **X** | **X** | **X** |
| WHO-QoL-BREF |  |  | **X** |  |  | **X** | **X** | **X** | **X** | **X** | **X** | **X** | **X** |
| Urine toxicology | **X** | **X** |  | **X** | **X** | **X** | **X** | **X** | **X** | **X** | **X** | **X** | **X** |
| Blood laboratory tests | **X** |  |  |  |  |  |  |  |  |  |  |  |  |
| BDI-II | **X** | **X** | **X** |  | **X** | **X** | **X** | **X** | **X** | **X** | **X** | **X** | **X** |
| STAI | **X** | **X** | **X** |  | **X** | **X** | **X** | **X** | **X** | **X** | **X** | **X** | **X** |
| Brief Pain Inventory |  | **X** |  |  | **X** | **X** | **X** | **X** | **X** | **X** | **X** | **X** | **X** |
| Pittsburgh Sleep Quality Index |  | **X** | **X** |  |  | **X** | **X** | **X** | **X** | **X** | **X** | **X** | **X** |
| Carbon Monoxide reading |  | **X** |  |  | **X** | **X** | **X** | **X** | **X** | **X** | **X** | **X** | **X** |
| Fagerstrom Test for Nicotine Dependence |  | **X** |  |  |  | **X** | **X** | **X** | **X** | **X** | **X** | **X** | **X** |
| Opioid Craving Scale |  | **X** | **X** | **X** | **X** | **X** | **X** | **X** | **X** | **X** | **X** | **X** | **X** |
| Short Opioid Withdrawal Scale (SOWS) |  | **X** | **X** | **X** | **X** | **X** | **X** | **X** | **X** | **X** | **X** | **X** | **X** |
| Clinical Opiate Withdrawal Scale (COWS): |  | **X** | **X** | **X** | **X** | **X** | **X** | **X** | **X** | **X** | **X** | **X** | **X** |
| Working Alliance Inventory |  |  | **X** |  |  |  |  |  |  |  | **X** |  |  |
| Clinical Global Impression Scale | **X** | **X** |  |  |  |  | **X** |  | **X** | **X** | **X** | **X** | **X** |
| Patient Global Impression of Improvement (PGI-I) |  |  |  |  |  |  | **X** |  | **X** | **X** | **X** | **X** | **X** |
| Short Schwartz Value scale |  | **X** |  |  |  | **X** | **X** |  |  |  |  | **X** | **X** |
| Consciousness attribution questionnaire |  | **X** |  |  | **X** |  |  |  |  |  | **X** | **X** | **X** |
| Belief change questionnaires |  | **X** |  |  | **X** |  |  |  |  |  | **X** | **X** | **X** |
| Big Five Inventory (BFI) |  | **X** |  |  |  |  |  |  |  |  | **X** | **X** | **X** |
| Heart Rate / Blood Pressure | **X** |  |  | **X** |  |  |  |  |  |  |  |  |  |
| Mystical Experience Questionnaire |  |  |  | **X** |  |  |  |  |  |  |  |  |  |
| 5-Dimensional Altered State of Consciousness Rating Scale (5DASC) |  |  |  | **X** |  |  |  |  |  |  |  |  |  |
| Challenging Experience Questionnaire |  |  |  | **X** |  |  |  |  |  |  |  |  |  |
| Awe Experience Scale |  |  |  | **X** |  |  |  |  |  |  |  |  |  |
| Psychological Insight Questionnaire |  |  |  | **X** |  |  |  |  |  |  |  |  |  |
| Persisting Effects Questionnaire |  |  |  |  |  |  |  |  | **X** |  | **X** | **X** | **X** |
| Visual Effects Questionnaire |  | **X** |  |  |  |  |  |  | **X** |  | **X** | **X** | **X** |
| Opioid Purchasing Task |  | **X** |  |  |  | **X** | **X** |  |  |  |  | **X** | **X** |
| Reversal learning task |  |  | **X** |  | **X** |  |  |  | **X** |  | **X** |  |  |
| Blind assessment |  |  |  | **X** |  |  |  |  |  |  |  |  |  |
| Experiences in Close Relationships Scale (ECR-S) |  | **X** |  |  |  |  | **X** |  |  |  | **X** | **X** |  |
| Watts Connectedness Scale |  | **X** |  |  |  |  |  |  | **X** |  | **X** | **X** | **X** |
| The Mentalization Scale (MentS) |  | **X** |  |  |  |  | **X** |  |  |  |  | **X** |  |
| Credibility and Expectancy Questionnaire derived items |  | **X** |  |  | **X** |  |  |  |  |  |  |  |  |

c. **Statistical plan including sample size justification and interim data analysis.**

This is a randomized controlled study of the efficacy of 30 mg psilocybin versus 1 mg (effectively a placebo). The primary outcome variables will be a between group comparison of percent of participants with opioid use (via self-report and urine toxicological verification) at the 1 month follow up.

The primary outcome is the group difference (30 mg psilocybin vs 1 mg psilocybin) in complete abstinence at 1 month follow-up. Complete abstinence is defined as serially negative urine toxicologies and no report of opioid use on TLFB. Missing urine toxicologies will be assumed positive. The primary outcome will be analyzed with a logistic regression and presented as the posterior distribution of the absolute risk reduction between 30 mg psilocybin and 1 mg psilocybin.

A Bayesian sequential methodology will be used as described in Schönbrodt & Wagenmakers (2018). This procedure uses a maximum sample size with evidence criteria (Bayes factor) for the null (no group difference) and experimental hypotheses (that psilocybin’s effect is greater than that of control). After the first 20 participants and after each 10 participants thereafter, Bayes factors for the null and experimental hypotheses will be calculated. Evidence thresholds for the experimental hypothesis and the null hypothesis will be Bayes factor of 6 and 1/6, respectively. Thus, when the calculated Bayes factor reaches the evidence threshold for the experimental hypothesis, the trial may be stopped for efficacy. In contrast, when the calculated Bayes factor reaches the evidence threshold for the null hypothesis, the trial may be stopped for futility. However, there is no inferential consequence for continuing to collect participants beyond the evidence threshold, as Bayes factors asymptotically approach infinity or zero (Schönbrodt & Wagenmakers, 2018). If no stopping boundary is reached, the trial will end after reaching the maximum sample size of 90 participants. Usefully, Bayes factors can differentiate truly null results from indeterminate ones resulting from an underpowered study.

The primary outcome will be analyzed with a Bayesian logistic regression, with the following form:

$$Abstinent\sim Bernoulli\left( p_{i} \right)$$

$$logit\left( p_{i} \right)=\beta_{GROUP\left[ i \right]}$$

$$\beta_{j}\sim Normal\left( 0,1.5 \right)$$

where the outcome is complete abstinence at one month, GROUP refers to psilocybin or placebo (1 mg psilocybin), and the prior distribution for the group parameter is Normal(0, 1.5). This allows for a mean [95% CI] prior predictive group difference in abstinence rates of 0 [63%, 63%]. The prior is “skeptical” because it places prior probability on there being no group difference and penalizes large effect sizes (e.g. larger than a 63% ARR), and is more conservative than a typical frequentist approach.

The results of a Bayesian power analysis are shown in the table below with 10,000 simulated studies each for a range of true effect sizes (as absolute risk reductions).

| **True ARR** | **mean (SD)**  **sample size** | **% trials positive**  **(BF >= 6)** | **% trials indeterminate**  **(1/6 < BF < 6)** | **% trials negative**  **(BF <= 1/6)** |
| --- | --- | --- | --- | --- |
| 40% | 35.9 (19.2) | 97.54 | 2.45 | 0.01 |
| 30% | 50.8 (26.8) | 82.73 | 17.9 | 0.08 |
| 20% | 67.9 (27.1) | 50.31 | 48.54 | 1.15 |
| 10% | 78.7 (22.1) | 20.44 | 72.66 | 6.9 |

Thus, this design affords 98% power to detect a true ARR of 40%, 83% power to detect a true ARR of 30%, and 50% power to detect a true ARR of 20%. For an expected ARR of 30%, this Bayesian sequential design will require on average 51 participants. Due to resource constraints, we will set a maximum sample size of 90. If the study results are indeterminate after 90 participants, this will be evident via an indeterminate Bayes factor, and these results will nonetheless provide useful preliminary data indicating whether follow up investigation in this area is warranted. On average, Bayesian sequential trials allow smaller sample sizes than typical frequentist fixed sample size designs, while maintaining comparable error rates (Schönbrodt et al., 2017; Schönbrodt & Wagenmakers, 2018).

Below are prior predictive simulations demonstrating the justification for the choice of prior.

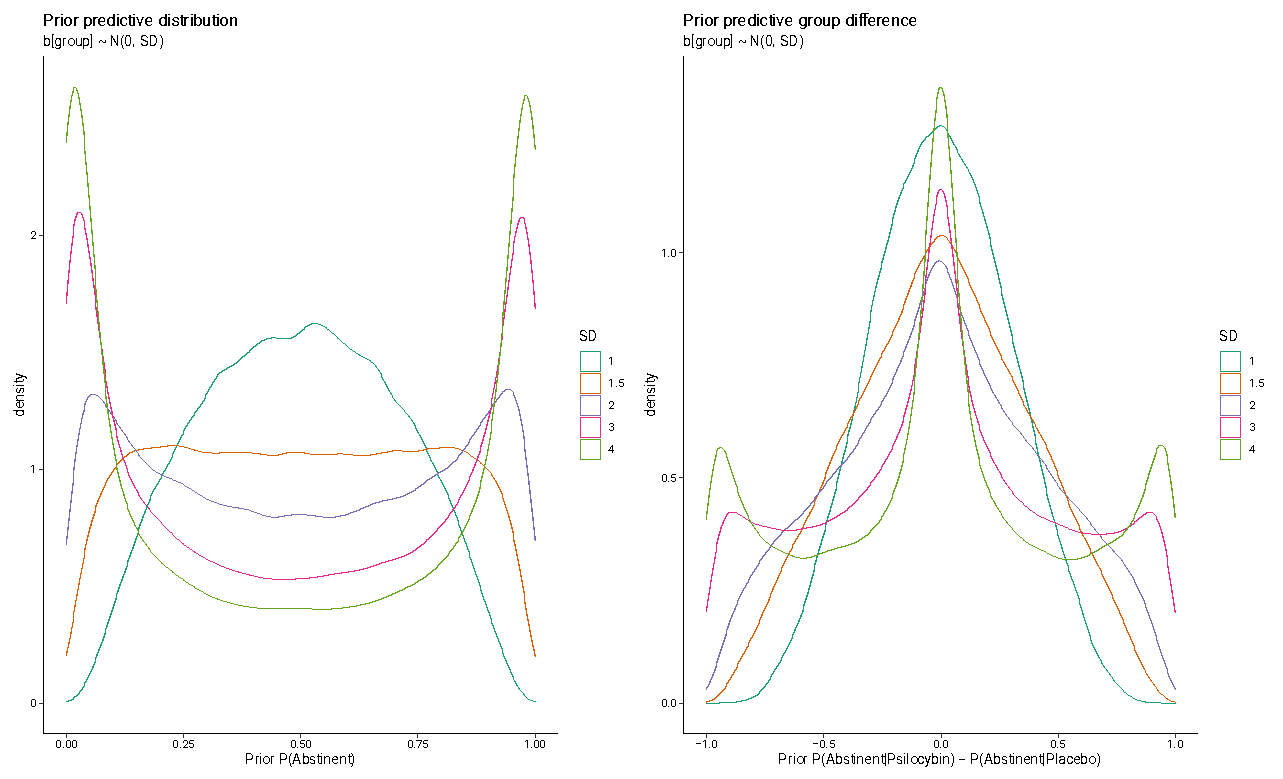

Similar secondary analyses will be performed for continuous abstinence and past week abstinence of other drugs (e.g. cocaine, alcohol, benzodiazepines). Between groups comparisons of other secondary measures will examine differences between active and control groups across treatment conditions on variables such as use of other drugs, smoking, pain and sleep using Bayesian linear regressions. In addition, a regression analysis of intensity of subjective effects on body weight will be performed to gain further understanding of fixed-dose regimens.

The interim analysis will be performed as follows: the PI will send to a collaborator Dr. Bilal Bari MD PhD at Massachusetts General Hospital participant study ID (with no identifying information) and outcome (abstinent or not). This is blinded and contains no PHI. - Separately, Leeza Wager (study pharmacist who is unblinded to prepare drug, who will also perform the randomization) will send to Dr. Bari participant study ID (with no identifying information) and their condition (active or control). With these, Dr. Bari will be able to perform the interim analyses. Dr. Bari will otherwise not be involved in the day to day conduct of the study.

d. **Early stopping rules.**

The investigators will monitor safety data and relevant literature and report information to the IRB that might increase the risk assessment of the study. As above, a Bayes factor of 6, supporting the experimental hypothesis, or a Bayes factor of 1/6, supporting the null hypothesis, will be used as stopping criteria. However, as Bayes factors asymptotically approach infinity or zero there is no inferential consequence for continuing to collect participants beyond the stopping boundary if resources permit as this would provide a more accurate estimate of the group difference (Schönbrodt & Wagenmakers, 2018).

### 10. Risks

#### h. Medical risks, listing all procedures, their major and minor risks and expected frequency.

Risks in this study may be primarily divided into risks accruing from 1) psilocybin administration, 2) buprenorphine and the population using it, 3) psilocybin co-administration with buprenorphine.

**Risks Associated with Psilocybin:**

Psilocybin Pharmacology: Psilocybin (4-phosphoryloxy-N,N-dimethyltryptamine) is a prodrug dephosphorylated by hepatic first pass metabolism into the 5-HT2A, 5-HT1A, and 5-HT2C receptor agonist psilocin with subjective effects lasting between 4 and 6 hours (Passie et al., 2002).

Like other classic hallucinogens such as LSD and mescaline, psilocybin acts as a 5-HT2A and 5-HT2C post-synaptic agonists at receptors (Sanders-Bush & Mayer, 2006). Psilocybin's subjective effects are blocked by the 5-HT2A antagonist ketanserin as well as the 5-HT2A/D2 antagonist risperidone (Vollenweider et al., 1998). Ketanserin is similarly able to block the subjective effects of other 5-HT2A agonists such as LSD (Preller et al., 2019). Thus, it is likely that psilocybin’s subjective effects are largely mediated by 5-HT2A agonism. Studies using positron emission tomography (PET) showed that psilocybin increased frontal glucose metabolism in healthy participants, suggesting that the behavioral effects of psilocybin involve the frontal cortex (Gouzoulis-Mayfrank, Schreckenberger, et al., 1999; Vollenweider et al., 1997). Other PET studies have focused on the interaction between 5-HT2A and D2-dopamine receptors during acute psilocybin administration. Vollenweider and colleagues (1999) found that psilocybin increased dopamine release in the caudate nucleus and the putamen, suggesting that stimulation of 5-HT2A receptors by psilocybin modulates striatal dopamine, which in turn may underlie some of the behavioral and psychological effects of psilocybin. In healthy human participants psilocybin increased thyroid stimulating hormone, adrenocorticotropic hormone, and cortisol (Hasler et al., 2004).

*Psilocybin Toxicology:*

Animal data demonstrate exceedingly low toxicity. The LD50 in rats and mice is 75 mg/kg (compared to the proposed in this study which would be equivalent to approximately 0.57 mg/kg for a 70 kg person) (Usdin & Efron, 1972). Human data are similarly favorable. There have been no reported fatalities attributed to direct drug toxicity. In a 2002 review of human pharmacology of psilocybin, (Passie et al., 2002) concluded that psilocin, the active metabolite of psilocybin, exhibits low toxicity and is physiologically well-tolerated.

A 2011 review of psilocybin harm potential found that acute and chronic adverse reactions were rare and generally mild (van Amsterdam et al., 2011). Psilocybin and related hallucinogenic compounds were investigated in humans in numerous clinical research studies in the 1950s and 1960s. The incidence of adverse effects in these studies was low, especially when participants were carefully screened, prepared, supervised, and followed up (Strassman, 1984). Gable (1993) reviewed over 350 research reports on the non-medical use of 20 psychoactive drugs (including alcohol and nicotine) in humans to compare these drugs in terms of their dependence potential and acute toxicity as rated by 24 toxicologists who had published significant research in the area of abusable drugs. Results showed that the extremes were occupied by heroin (having the highest levels of acute toxicity and dependence potential) on the one hand and by psilocybin (having the lowest levels of both) on the other. In a follow up review and analysis of 3000 citations, (Gable, 2004) calculated safety ratios for 20 psychoactive compounds, comparing lethal doses to commonly used doses, and found heroin was associated with the greatest toxicity and psilocybin the least.

*Physiological Adverse Effects:*

Clinical data show psilocybin to have a safe physiological profile.

Minor adverse physiological effects that may be associated with psilocybin administration are dizziness, nausea, vomiting, incontinence, and muscle twitching. In addition, recent data indicate that psilocybin can cause transient headaches of mild to moderate severity usually starting about 7 hours after administration (Johnson et al., 2012; Studerus et al., 2011). Physiological effects of psilocybin also include moderately increased heart rate and blood pressure. In our 2006 study (Griffiths. et al., 2006), the mean increase in heart rate following administration of psilocybin 30 mg/70 kg was 19.8 beats per minute, the mean increase in systolic blood pressure was 31.4 mm Hg, and the mean increase in diastolic blood pressure was 17.9 mm Hg. In our dose-effect study (Griffiths et al., 2011), the mean difference in heart rate between placebo and the highest dose (30 mg/70 kg) was 8.2 beats per minute, the mean difference in systolic blood pressure was 20.5 mm Hg, and the mean difference in diastolic blood pressure was 11.3 mm Hg.

*Psychological Adverse Effects - Acute:*

The most likely potential adverse effect of psilocybin is anxiety, and possibly panic, during the period of acute drug action. This is mitigated by pre-session preparation and psychological support. Experiences of anxiety are generally transient and responsive to reassurance.

In our 2006 study (Griffiths. et al., 2006), 4 of the 36 volunteers reported that their entire high-dose (30 mg/70 kg) psilocybin session was dominated by anxiety and dysphoria. An additional 4 participants reported that a significant portion of their psilocybin session was characterized by anxiety or dysphoria. These effects were easily managed with reassurance and did not persist beyond the acute effects of the drug during the session. No volunteer reported the psilocybin session to have decreased her/his sense of well-being or life satisfaction. In the 2011 study (Griffiths et al., 2011), 7 of the 18 volunteers reported extreme fear and/or anxiety at some point during a moderately high (20 mg/70 kg) or high (30 mg/70 kg) dose session. As in the 2006 study, these effects were managed with reassurance, the effects did not persist beyond the acute effects of the drug during the session, and no volunteer reported the psilocybin session to have decreased her/his sense of well-being or life satisfaction. Indeed, ratings of fear and/or anxiety on the session day did not reliably impact subsequent ratings of personal meaning and spiritual significance. Moreover, 5 of these 7 participants had strong positive effects, including mystical-type effects. The psychological screening of participants for the study in combination with the preparation and close supportive supervision provided to participants will minimize both the probability of such transient effects and, should they occur, the risk of any harmful consequences.

*Psychological Adverse Effects - Prolonged:*

In addition to fear, panic, and paranoia during the drug session, there is the possibility of prolonged adverse psychological reactions, such as psychosis and depression. It is generally believed that in predisposed individuals, psychedelics may trigger mania or psychotic episodes (Lake et al., 1981; Abraham et al. 1996). Furthermore, the risk that, in vulnerable individuals, psilocybin could precipitate enduring psychiatric illness such as schizophrenia is very low but cannot be excluded completely (Abraham et al. 1996). For this reason, potential participants with personal or family histories of Schizophrenia, Psychotic Disorder, or Bipolar I or II disorder will be excluded from participation. Nevertheless, while we believe the risk to be minimal, it is possible that some participants may develop a brief psychotic reaction while under the influence of psilocybin. Such a reaction will be handled as described below under medical emergency procedures. In early experimental and clinical trials of classic hallucinogens such as LSD, the incidence of prolonged adverse psychological reactions was generally found to be low. Cohen (1960) surveyed investigators who had administered LSD or mescaline under supervised research or therapeutic conditions and found the rate of prolonged adverse reactions to be low: only 1 case of psychotic reaction lasting longer than 48 hours occurred in 1200 non-patient (experimental) participants. This single adverse event occurred with a participant who was an identical twin of a schizophrenic, and thus who would have been screened out of our present study. The adverse event, which involved anxiety and depersonalization, resolved within five days.

McGlothlin and Arnold (1971) conducted a follow-up survey of 247 individuals who had received LSD in either experimental or therapeutic trials and found only 1 case of a psychotic reaction lasting longer than 48 hours. That single adverse event occurred in a patient who received repeated LSD administrations in a psychotherapeutic context.

Consistent with our experience, psilocybin has a low rate of enduring psychological symptoms in laboratory studies according to an analysis of 110 psilocybin research participants (Studerus et al., 2011). In that report, 7 participants endorsed negative changes in psychological wellbeing, but only 1 participant (0.9%) reported a level of distress sufficient for him to contact the researchers. Those symptoms resolved after a few sessions with an experienced psychotherapist.

Consistent with the rare occurrence of prolonged adverse reactions to classic hallucinogens, a recent population level study found that the likelihood of experiencing psychological distress or suicidality was reduced for individuals who endorsed having used a classic hallucinogen in their lifetime (Hendricks et al., 2015).

Our laboratory has published an internet survey of hallucinogen users who reported having a challenging experience after taking psilocybin mushrooms (Carbonaro et al., 2016). The rates and severity of both acute and enduring problems shown in the survey are notably higher than those we and others have observed in laboratory research studies involving administration of high doses of psilocybin to carefully screened, well-prepared, and closely monitored volunteers (Griffiths. et al., 2006; Griffiths et al., 2011; Johnson et al., 2014) This observation appears to support the efficacy of our screening, preparation, monitoring, and follow-up procedures designed to minimize the possibility of any enduring problems.

In summary, although the risk of prolonged adverse psychological reactions to psilocybin and other classic hallucinogens (such as LSD, which is both more potent and longer-acting than psilocybin), is relatively low, care must be taken to minimize these risks (see Section 8b. Minimizing Risks). Our laboratory has published a paper detailing guidelines for safe practices in research with hallucinogens. This paper addresses the risks described here as well as methods for minimizing these risks (Johnson et al., 2008).

Non-Medical Use of Psilocybin: Varieties of mushrooms containing psilocybin as their primary active chemical are currently in use in religious rituals of native Americans (mainly in Mexico and Central and South America); this use is documented as early as the sixteenth century and probably reaches back into pre-Columbian times (Hoffmann, 1983). As reported in books, articles, and Internet reports, contemporary Western individuals and groups make use of psilocybin mushrooms with “spiritual” intent in settings and rituals inspired by indigenous use and in settings of contemporary design. However, along with other hallucinogens popular in contemporary American culture, psilocybin also continues to be a drug used for casual, unsupervised experimentation.

Although data reporting systems from emergency rooms and poison centers confirm that psilocybin is associated with seeking medical treatment, the incidence of psilocybin toxicity is extremely low relative to other drugs used non-medically (DAWN 2011; Mowry et al., 2014). For instance, in 2011, psilocybin alone is mentioned in only 0.13% of drug-related emergency department visits (DAWN 2011).

*Concern that Psilocybin Administration Will Increase Drug Abuse*

Johnson et al. (2018) provide a detailed review of abuse liability issues with psilocybin. Like many classes of psychoactive drugs, classic hallucinogens such as psilocybin are sometimes used in a manner that jeopardizes the safety or well-being of the individual or others (e.g., driving while impaired; a pattern of use that interferes with work, school, or relationships). Under such circumstances, hallucinogens are said to be abused. However, hallucinogens are not typically considered drugs of dependence in that they do not engender compulsive drug seeking, consistent with the observation that they are not reliably self-administered in nonhuman animals (Fantegrossi et al., 2004; Griffiths et al., 1980; Poling & Bryceland, 1979). Further, they are not associated with a known withdrawal syndrome (O'Brien, 2011). Therefore, there is little risk that exposing human volunteers to hallucinogens will leave participants physically or psychologically dependent on these compounds. In our previous (Griffiths et al., 2006; Griffiths et al., 2011) and ongoing studies with psilocybin, exposing individuals with either no history of hallucinogen use or a history of minimal use (e.g. less than 10 times total and not within the last 5 years) in the context of a supervised and controlled research setting has not resulted in reported instances of abusive recreational hallucinogen use.

In the meta-analysis conducted by Studerus and colleagues (2011), the large majority of participants (approximately 90%) reported “no change” in their psilocybin use following their laboratory sessions, as well as “no change” in their overall drug consumption habits (e.g., use of alcohol, nicotine, cannabis, MDMA). Those who did report changes often described decreased consumption (see Table 5, Studerus et al., 2011). Specifically, in terms of psilocybin use, more participants reported using it less often after their laboratory sessions (5.6% of all participants) than more often (3.3% of all participants).

Perceptual Effects: Another type of potential adverse effect that has been associated with LSD use is a phenomenon of long-lasting perceptual disturbances (i.e. flashbacks). Such effects are extremely rare and associated primarily with LSD use (Strassman 1984; Halpern and Pope 1999; Abraham et al., 2002; Espiard et al., 2005). However, participants will be monitored for persisting visual effects as potential adverse effects of psilocybin.

As described below in Section 8c (Steps taken to minimize risks), we will implement medical emergency procedures and cardiovascular monitoring procedures similar to those we have used successfully in our past studies with psilocybin (Griffiths et al., 2006; Griffiths et al., 2011), and that we continue to use in ongoing and completed protocols (IRB # NA_00001390 in cancer patients, NA_00016166 for smoking cessation, NA_00020760 in healthy volunteers initiating spiritual practices, NA_00047665 in advanced meditators, & IRB00036973 in religious professionals, IRB00209692 for depression and IRB00182516 for anorexia).

Other Risks: Finally, there may be some minor psychological risks from participation in the meetings with monitors, and questionnaire completion. These activities might evoke some psychological distress during personal reflection. We believe that these are minimal risks. Nevertheless, these risks will be acknowledged in the consent form and we have included procedures for minimizing these potential risks.

**Risks of buprenorphine and population**

Our study will recruit participants who have active OUD. Although not related to study participation, this population is at risk for adverse health outcomes associated with opioid use including overdose, infection and death.

Fortunately, buprenorphine maintenance, a component of this study, is one of the most evidence-based methods for reducing overdose risk (Wakeman et al., 2020). We will also dispense naloxone, an opioid antagonist that has been shown to reduce overdose deaths (Coffin & Sullivan, 2013). No part of this study is expected to increase participants’ risk of adverse OUD related outcomes beyond their baseline.

**Psilocybin co-administration with buprenorphine**

In this study, participants will receive psilocybin while taking buprenorphine. There are no pharmacodynamic or pharmacokinetic reasons to suspect problematic interactions between psilocybin and buprenorphine. Binding data show that neither psilocybin or psilocin (the active metabolite of psilocybin) have any biologically relevant affinity for the mu opioid receptor, the primary receptor mediating buprenorphine effects (for both compounds, K_i_ > 10,000 nM) (PDSP Ki Database https://pdsp.unc.edu/databases/kidb.php; Roth et al., 2000). Buprenorphine is hepatically metabolized by CYP 3A4, which is not affected by psilocybin (Kobayashi et al., 1998). There are a few instances in the scientific literature of administering psilocybin with other opioids. In our prior cancer study psilocybin was administered to 3 participants receiving long-acting opioids (Griffiths et al., 2016). While participants were instructed not to take any opioids within 8 hours before dosing, 3 participants did receive long acting opioids the evening before their sessions. One participant took 60 mg morphine sulfate sustained-release roughly 8 hours before their psilocybin dose. Another took 5 mg methadone nine hours before receiving the psilocybin dose. A final participant took methadone (dose undocumented) the evening before their dose. This participant’s prior regimen of 325 mg oxycodone total daily was converted to methadone by the participant’s physician for the purpose of providing a long-active opioid to be used before this session. There were no serious adverse effects among these participants. Given the extended half-lives of these drugs, and the participants’ consistent use of them, they would be present at significant concentrations during dosing. In an ongoing trial of psilocybin in individuals maintained on buprenorphine (NCT04161066), no serious adverse events were reported (personal communication).

Mean cardiovascular measures (collected several times per session) did not differ between participants on and not on opioids during psilocybin dosing (heart rate 80.7 vs 74.2 (p = .39); SBP 127.2 vs 137.4 (p = .23); DBP = 73.9 vs 77.8 (p = .22). There were no severe adverse events in the group receiving long acting opioids who were dosed with psilocybin.

There are no studies prior to the above in which psilocybin was administered with opioids. However, lysergic acid diethylamide (LSD) was co-administered with opioids in earlier studies. Grof et al (1973) safely administered high-dose LSD to 24 terminally ill cancer patients taking opioids (mean 26.6 mg morphine equivalent).

**Risk associated with opioid withdrawal**

It is expected that participants will experience some level of opioid withdrawal as part of this study. Symptoms of opioid withdrawal include nausea, diarrhea or stomach cramping, muscle aches and pains, yawning, sweating, pupil dilation, anxiety, minor increases in blood pressure, and runny nose/tearing eyes.

**Risks of opioid overdose**

Patients are at an increased risk of experiencing an opioid overdose whenever their tolerance to opioids has decreased. This includes completion of an opioid detoxification (or leaving prison/jail). The reason for this increased risk is related to patient knowledge of how their tolerance contributes to their opioid use, and patients who are not aware that their tolerance has decreased and relapse to opioids by using the same dose they were using before they entered treatment are most susceptible to an opioid-related overdose. All participants in this study will be maintained on buprenorphine, which has been demonstrated to reduce the risk of overdose among persons in OUD treatment, and thus will mitigate the risk of overdose in this study. Participants will also complete our overdose education intervention and receive intranasal naloxone prior to experimental sessions.

#### i. Steps taken to minimize the risks.

**Psilocybin administration:**

As in our previous psilocybin studies, this study proposes careful screening, preparation, supervision and follow up designed to minimize risks of the drug intervention. The procedures used to manage psilocybin and its after-effects are those that we have used successfully in our past and ongoing studies with psilocybin. Existing safety data indicate that research using psilocybin in a controlled setting with appropriate screening and preparation will expose participants to minimal risk. In this study, volunteers will be carefully screened medically and psychiatrically, will be monitored clinically throughout study participation, and will be carefully monitored throughout the psilocybin sessions.

We expect the risk of psychiatric adverse events during psilocybin sessions to be reduced further by the provisions made to help participants feel psychologically at ease and physically safe. In addition, we will implement medical emergency procedures and cardiovascular monitoring procedures that we have used successfully in our past and ongoing studies with psilocybin (Griffiths. et al., 2006; Griffiths et al., 2011; Johnson et al., 2014). These procedures are designed to minimize the potential physiological (e.g., hypertension) and psychological (e.g., anxiety) risks associated with administration of psilocybin. Below we describe in detail the methods for minimizing psychological and physiological risks during and after drug sessions.

**Study Staff Overseeing Conduct of Psilocybin Sessions:**

Psilocybin session monitoring: CPCR faculty and guide staff (Roland Griffiths, PhD, Frederick Barrett, PhD, Albert Garcia, PhD, and Mary Cosimano, MSW) have many combined decades of experience conducting clinical trials and monitoring drug administration sessions with psilocybin and other psychoactive drugs. Consistent with our approved protocols over the past several years (Griffiths et al., 2006; Griffiths et al., 2011; IRB # NA_00016166 for smoking cessation, IRB00101821 and IRB00209692 in patients with major depressive disorder, IRB00182516 in patients with anorexia nervosa, IRB00175915 in patients with mild cognitive impairment and early Alzheimer’s Disorder), monitors will have significant human relation skills. The lead monitor in the room must be a licensed healthcare provider with professional training and clinical experience in psychotherapy. The lead monitor must be licensed to practice independently. Acceptable professional credentials are limited to the following: clinical or counseling psychologist (PhD or PsyD), psychiatrist or other physician (MD or DO), masters of social work (MSW), masters Licensed Clinical Professional Counselor (LCPC), or licensed Psychiatric Nurse Practitioner (Psychiatric NP). The assistant monitor must have a bachelor’s degree and at least one year of clinical experience in a licensed mental health care setting.

Each primary session monitor and assistant monitor will be knowledgeable about the medical and psychological markers of potential adverse reactions to the drug session. Before each drug session, study personnel will interview the monitors and the participant. If the investigator believes that the session is contraindicated, the session will be canceled or postponed. During each drug session, one or more monitors will be present in the session room with the participant. The presence throughout the session of the one or more monitors, with whom the participant will have engaged in a period of trust-building, will provide reassurance.

There are several physicians on the study team who will be involved in screening, medical coverage during dosing, and available throughout for management and disposition of medical concerns that arise through the course of the trial. These include Eric Strain MD, Mary Yaden MD, Andrew Gaddis MD, Timur Suhail-Sindhu MD, David Wolinsky MD, Denis Antoine MD, and Sandeep Nayak MD.

##### Medical Emergency Procedures:

The physician will be on site within 5 minutes of the dosing room for at least 3 hours or until the peak effects of psilocybin have subsided, whichever is longer. We are confident that this duration of medical coverage is sufficient based on the known time-course of psilocybin and based on our previous studies of psilocybin (Griffiths et al. 2006, 2011, 2018). Acute anxiety, agitation or panic will be handled with reassurance. In the unlikely event that these symptoms do not respond to reassurance, or in the unlikely event that the volunteer experiences psychosis, clinical judgment will determine the most appropriate medical treatment. Oral benzodiazepine will be available for on-site treatment of acute anxiety if needed (e.g., oral diazepam). An oral anti-psychotic will be available for on-site treatment of psychosis (e.g., oral tablets or orally disintegrating tablets of risperidone). (Note: The use of emergency medications for acute anxiety or psychosis will be at the judgment of the treating physician; use of specific medications is not protocolized). In research with psilocybin (our ongoing studies; Strassman 1992; IND 39,258; Strassman personal communication), similar precautions were taken; however, there were no reactions requiring pharmacological or physician intervention.

In the unlikely event of a medical or psychiatric emergency that takes place after drug administration and that cannot be safely managed by staff with reassurance or pharmacological intervention, EMS will be contacted to facilitate transfer to the Bayview Medical Center Emergency facility, which is located roughly 500 meters from the BPRU. In the event of an acute coronary event, the study physician will begin Basic Life Support and EMS will be contacted to facilitate transfer to the BMC ED.

##### Cardiovascular Monitoring During Psilocybin Session:

Heart rate and blood pressure will be measured before drug administration, at 30, 60, 90, 120 minutes after drug administration, and then at least hourly until at least 6 hours after drug administration. Heart rate and blood pressure assessments will be obtained after the participant has been sitting or recumbent for at least 5 minutes.

Baseline blood pressure will be assessed before capsule administration (e.g., approximately 5-10 minutes before). If the initial assessment (the mean of at least two readings separated by at least 2 minutes) of baseline blood pressure exceeds either 140 systolic or 90 diastolic, periodic blood pressure readings will be obtained (e.g. at 5 minute intervals) to determine if the elevation may be temporary (e.g. due to anticipatory anxiety). If blood pressure decreases to (or below) 140 systolic and 90 diastolic, capsule administration will proceed. If baseline blood pressure continues to exceed either 140 systolic or 90 diastolic, periodic blood pressure readings will be continued and the study physician will be contacted. The study physician can authorize drug administration if the study physician believes that it is safe to proceed and if the last two blood pressure readings do not exceed 155 systolic or 95 diastolic.

###### SBP >170 or DBP > 100 during session

During an experimental session, if systolic pressure is >170, diastolic >100, vital signs will be checked every 5 minutes until systolic pressure is <170, and diastolic <100. Participants will be evaluated for signs of hypertensive emergency, including blurred vision, new onset chest pain, and severe headache. If participants are symptomatic, the study physician will be immediately contacted to evaluate the participant. Participants who have elevated blood pressure and any of these symptoms will be administered nifedipine PO 10 mg.

If blood pressure is 170–200 systolic or 100–110 diastolic for more than 30 minutes (i.e. after 7 consecutive elevated readings at 5 minute intervals) and the participant is not symptomatic, session monitors will contact the study physician to evaluate the participant. For these asymptomatic participants, the study physician may administer nifedipine PO 10 mg at the discretion of their clinical judgement.

If there is no evidence that blood pressure is trending upwards, the study physician can authorize changing the frequency of blood pressure assessments to 15-minute intervals. When blood pressure has decreased to (or below) 170 systolic and 100 diastolic, blood pressure assessments will resume at originally scheduled timepoints (e.g. at post-administration minutes 30, 60, 90, etc.). These criteria will be printed on the data collection form used by session monitors during sessions.

###### SBP >200 or DBP > 100 during session

Participants with systolic blood pressure > 200 or diastolic > 110 for 2 readings (5 minutes apart) will be treated with nifedipine PO 10mg by the study physician and continue serial 5 minute vital signs until blood pressure is < 170 systolic and < 100 diastolic whether or not they are symptomatic. The study physician may administer another dose of nifedipine PO 10 mg at 30 minutes following the first dose if BP remains > 200 systolic, > 110 diastolic, or with associated symptoms. If blood pressure remains >200 systolic or >110 diastolic, at the judgment of the treating physician, the participant will be treated with oral clonidine (e.g. 0.1 mg) and/or will be immediately transported to the Emergency Department. (Note: The use of emergency medications such as clonidine in this situation will be at the judgment of the treating physician; this is not protocolized).

As above, if blood pressure decreases and remains between 170-200 systolic and/or 100-110 diastolic and remains so for 15 minutes (3 serial measurements) with no indication of increasing, the study physician may authorize reducing the frequency of vital signs measurements to every 15 minutes.

###### Heart rate > 110 during session

If heart rate > 110, vital signs will be checked every 5 minutes. If heart rate > 110 for more than 30 minutes (i.e. after 7 consecutive elevated readings at 5 minute intervals) the study physician will be called to evaluate the participant. The study physician will appropriately evaluate the participant for irregular heart rate, shortness of breath, new onset chest pain and other hemodynamic instability. At any point, according to the clinical judgement of the study physician, EMS may be called to facilitate transfer to the BMC ED. If heart rate remains elevated between 110–120 after 15 minutes with no indication of increasing and no concerning associated symptoms according to the judgement of the study physician, the study physician may authorize reducing the frequency of vital signs measurements to every 15 minutes.

Heart rate > 120 will continued to be monitored every 5 minutes, and will be treated according to the clinical judgement of the physician, including transfer to the BMC ED if appropriate. As the most common cause for tachycardia during psilocybin sessions is anxiety, session monitors will attempt to reassure the patient verbally, and if necessary with an oral benzodiazepine (e.g. diazepam; note: The use of emergency medications for acute anxiety will be at the judgment of the treating physician; use of specific medications is not protocolized).

##### Exiting the Drug Session:

Participants will remain under observation at least 6 hours and until subjective and objective drug effects have subsided. Criteria include orientation to person, place, time and situation, ability to ambulate unassisted, clear and logical thought process (i.e. resolution of any formal thought disorder), and normotensive. Subtle perceptual changes may remain---such as increased luminescence, as well as physical effects such as headache and nausea. Both the study staff and medical personnel will be on call via telephone for 24 hours following the drug session in order to assist with any post-session adverse reactions.

**Post-session Headache:**

Psilocybin has been shown to cause a dose-dependent, transient headache starting about 7 hours after administration (Johnson et al., 2012). Participants will be allowed to bring oral analgesics (e.g., acetaminophen or ibuprofen) on their session day and, if needed, self-administer these medications at the end of a session (at least 6 hours after psilocybin administration).

**Risks of buprenorphine and Opioid Use Disorder**

By nature of the inclusion criteria, this study recruits participants who are at heightened risk of sequelae of disordered opioid use including infection and overdose. This is mitigated by the standard of care in the form of buprenorphine, which would mitigate the overdose risk in this population.

Buprenorphine can precipitate withdrawal in individuals dependent on opioids, particularly in those dependent on fentanyl. Waiting until individuals are in sufficient withdrawal as well as initiating buprenorphine doses in repeated low doses (Rosado et al., 2007) mitigates the risk of precipitated withdrawal.

In addition, all participants at the preparatory visit 1 will be provided with naloxone, an opioid antagonist which can reverse overdose and can be administered intramuscularly or intranasally and instructions on use following acceptance into the study. Naloxone distribution to individuals who use heroin is likely to reduce overdose deaths (Coffin & Sullivan, 2013).

j. **Plan for reporting unanticipated problems or study deviations.**

The investigators will report adverse events to the IRB according to the Johns Hopkins and federal guidelines.

k. **Legal risks such as the risks that would be associated with breach of confidentiality.**

While breach of confidentiality could be embarrassing and disturbing, study records involve no documentation of specific illegal acts.

l. **Financial risks to the participants.**

Participants will not bear any financial risk.

### 11. Benefits

a. Description of the probable benefits for the participant and for society.

Participation in this study may lead to improvement in OUD, including decreased opioid use. There is also preliminary evidence that psilocybin may improve mood (Carhart-Harris et al., 2016; Griffiths et al., 2016). Preliminary evidence from our group demonstrates that psilocybin administered in a supportive environment may reduce tobacco use, which is a secondary aim of this study (Johnson et al., 2014).

However, no particular benefit from the drug session can be promised to volunteers in this study. All volunteers may benefit from the general review of life values and direction that will occur in meetings with the study staff over a period of several months. Society will benefit from gaining a more detailed understanding of the effects of psilocybin on substance use cessation.

### 12. Payment and Remuneration

a. Detail compensation for participants including possible total compensation, proposed bonus, and any proposed reductions or penalties for not completing the protocol.

Funding for this compensation will be provided by the research study budget. Participants will receive $30 for completing the screening visit, $150 for the experimental drug administration session, $25 for each of 5 outpatient integration visits (1-week, 2-week, 3-week, 4-week, and 6-week), and $75 for each for the 2, 3, and 6 month visits. No penalties will be assessed for not completing the protocol. Volunteers will receive free parking vouchers for all scheduled study visits.

The study will offer reimbursement through the Greenphire ClinCard Program. The standard Greenphire information sheet will be used to explain the use of the ClinCard payment method to you.

### 13. Costs

a. **Detail costs of study procedure(s) or drug (s) or substance(s) to participants and identify who will pay for them.**

Other than travel to and from the study site, there are no costs to participants. All treatment counseling and pharmacotherapy will be provided at no cost to the participant. Furthermore, participants and family or friends who pick up participants after psilocybin sessions will be provided with free parking vouchers for all in-person meetings.
