## Supplementary material for "A Single High Dose of Psilocybin Increased Opioid Abstinence but Not Buprenorphine Adherence in Patients With Opioid Use Disorder: A Bayesian Sequential, Double-Blind Randomized Controlled Trial": Final Protocol

The study will recruit participants with OUD who have very recently (past 3 weeks) undergone standard of care outpatient buprenorphine induction, are interested in undergoing buprenorphine induction (either performed by a study physician or in the community), or are in buprenorphine treatment with ongoing use of other opioids and offer experimental psilocybin administration as utilized in several other studies at this center. Outpatient buprenorphine induction will be followed by a 4-week outpatient phase involving standard of care buprenorphine maintenance with participants referred to further buprenorphine treatment in the community and followed in long-term follow-up to 12 months. Patients who have undergone buprenorphine induction in the community may continue their care with their buprenorphine provider throughout the study if they wish. Once buprenorphine induction is complete, participants will undergo 2-4 preparatory sessions (described below), followed by an experimental drug administration session under supportive conditions, during which they will receive either a very low dose (1 mg) or a single high (30mg) oral dose of psilocybin under double-blind conditions. Participants will then complete a 4-week outpatient phase during which they will continue outpatient buprenorphine maintenance (either through their own provider or a study physician). Participants will undergo outpatient visits at 1, 2, and 4 weeks post-dosing session with CPCR staff for monitoring of AEs, clinical status, and treatment adherence. All buprenorphine procedures will be open label and will follow standard-of-care practices. All participants must abstain from using classic psychedelics during the study period.

Sample size will be adaptively assessed during the study. A Bayesian sequential design will be used to continuously gather evidence in the form of a Bayes factor (BF) to assess the hypothesis that high-dose psilocybin is superior to very low dose. If the BF is greater than 6, the evidence will meet the criteria for success. If the BF is less than 1/6, the evidence will meet the criteria for failure. This analysis will be performed at the minimal sample size of 20, and after every 10 additional participants until a maximum of 90 participants. Based on an expected absolute risk reduction (ARR) of 30%, approximately 50 completed participants will be needed for the study.

We anticipate consenting up to 500 participants (some of whom will not pass the in-person screenings), in order to achieve up to 90 individuals who complete study procedures through to the primary endpoint assessments (2-months post experimental session). Dropout during the initial stages of buprenorphine induction can be high. One study found 24% dropout after the first week of buprenorphine induction (Bell et al., 2009). In a buprenorphine induction study (Huhn et al., 2022; IRB00198426) involving both induction onto buprenorphine and taper off of buprenorphine, 92% completed the 4-day buprenorphine taper, but only 65% completed the following 4-day post-taper period. We anticipate less dropout compared to the above studies as participants will be maintained on buprenorphine rather than tapered off in addition to psilocybin procedures unique to this study.

Referring clinicians may identify potentially eligible patients in their clinic. After securing permission from the patient, referring physicians may contact the study team to indicate a potentially eligible patient, and study team members may meet with patients in the clinic to discuss the study, conduct pre-screening with the telephone screening questionnaire, and schedule a time for consent and further screening. All conversations in clinic space will occur in a private room. Participants may be directed to the study by advertisements from BuildClinical. These participants will be screened with the telephone screening questionnaire and schedule a time for future screening.

##### Example Timeline (visits explained in following sections):

- Prescreening, Consent, Completion of Screening*
- 1-2 weeks after screening: Buprenorphine induction*
- 1-4 weeks before experimental session: Preparatory sessions
- Experimental drug administration session
- Day after experimental drug session follow-up
- 1 week post-experimental drug session follow-up
- 2 week post-experimental drug session follow-up
- 4 week post-experimental drug session follow-up

Subjects will then be referred to a long-term outpatient buprenorphine provider (if not already engaged with one) and undergo short-term follow-up at 6 and 8 weeks post-experimental session:

- 6 week follow-up
- 8 week follow-up (primary outcome measurement)

Participants will undergo long-term follow-up at 3, 6, and 12 months post-experimental session:

- Month 3 follow-up
- Month 6 follow-up
- Month 12 follow-up

*If participants have either recently started or completed a buprenorphine induction with an outside provider, they will be prescreened and consented and proceed directly to the preparatory phase of the study, which will take place 1-3 weeks prior to the experimental drug session.

##### Screening Visits:

Volunteers who have either recently completed an outpatient buprenorphine induction (past 3 weeks), are interested in pursuing an outpatient buprenorphine induction with a study team clinician, or are in buprenorphine treatment with ongoing use of other opioids (evidenced by positive urine toxicology at the time of screening) will be screened via telephone and/or an online prescreening survey to determine whether they meet major inclusion/exclusion criteria, and thus whether they are eligible for an in-person screening session. Individuals will not sign the consent form before telephone screening. It would not be practical to mail individuals a consent form for the telephone screen because we believe that individuals could find this inconvenient and may not respond, and also some individuals might be unwilling to provide their mailing address.

Informed consent may be obtained via teleconsent methods, or at the beginning of an in-person screening visit with CPCR staff. DocuSign will be used to document written informed consent for those completing teleconsent. A copy of the IRB approved Informed Consent document and notice of HIPAA privacy practices will be provided to the participant prior to consent either via email, fax, or physical mail. Participants will be allowed to take as much time as necessary to decide whether or not to sign the consent form. Study staff will discuss the consent form with the participant after the participant has read the consent form. Study staff will ask questions to assess the individual’s understanding of the consent form. Participants may take the consent form home to review and return to sign consent if they wish. All data will be collected using unique identification codes assigned to each participant upon entry to the study. No individual identifiable information will be released without written authorization.

Following consent, participants will complete a medical screening for eligibility. Participants will provide a 30 cc blood sample that will be tested for medical eligibility (e.g., complete blood count and comprehensive metabolic panel) and provide a urine sample that will be tested for evidence of opioid and other drug use and pregnancy (when applicable). This medical screening evaluation (history, physical, ECG, and basic blood work) may be performed by the participants own care provider and subsequently evaluated by the study team. If participants are able to provide the above information from a recent medical visit (past 3 months), then these can suffice in lieu of collecting this at the CPCR. Participants will complete an appropriate medical release form in order to provide this information. Screening measures (blood draw, urinalysis, EKG) may be ordered by the study team and performed at an appropriate outside facility (e.g. Quest Laboratory) local to the participant. Alternatively, this medical screening evaluation may be performed by Patient First, an acute care center located on campus. In all cases, study staff will review this medical information to confirm completeness and eligibility.

In addition to medical history and physical exam, participants will also complete a personal and family medical history questionnaire, psychiatric/psychological assessments (e.g., the Mini-International Neuropsychiatric Interview).

As per standard CPCR screening procedures, in-person screening physical examination and ECGs will be performed by CPCR medical staff (nurse, mid-level provider, or physician). Nursing screening procedures (blood draw and ECG) may also be performed on the CRU by CRU staff. Normal ECGs will be reviewed by a licensed physician at the CPCR. Any abnormal ECG (identified as such either by automatic readout or by the CPCR physician) will be interpreted by a cardiologist credentialed to read and interpret ECG tracings. Under an MOU with GBMC, the cardiology group at GBMC, which is composed of Johns Hopkins University faculty and Johns Hopkins Clinical Associates, and who are also credentialed at JHH to read ECGs, will serve as the primary readers of the CPCR’s abnormal ECGs. Under this agreement, a reading of “sinus bradycardia” with a heart rate equal to or greater than 55 bpm, and no other indicated abnormality, will not necessitate a reading by the GBMC cardiologist. In the case of an abnormal ECG, we will place a copy of the formal read/interpretation of the ECG from the cardiologist in the study regulatory/participant binder, and, if applicable, we will provide a note in the research record for any participant that was counseled or referred for additional testing/treatment. Any counseling or referral subsequent to an abnormal reading will be performed by a physician who is a study team member.

Study team members will work to obtain all relevant clinical information related to outpatient buprenorphine induction in advance of the in-person screening visit, which will be reviewed and verified by a study team clinician in order to assess eligibility. Eligible participants who have not yet initiated a buprenorphine induction will meet with a study team clinician and undergo a standard of care buprenorphine induction performed in the outpatient setting that will take place over the course of 1-2 weeks. If participants prefer, they may also undergo this outpatient buprenorphine induction with their own outpatient provider.

###### *Overdose Education:*

Participants will also be shown a brief opioid overdose prevention educational video during a preparation session, and complete pre- and post- knowledge assessments. The video is developed and maintained by SAMHSA, and assessments are comprised of relevant items developed in a previous NIDA-funded study (R21DA035327) that has shown efficacy in improving overdose knowledge among persons using non-medical opioids and using opioids for pain management (Dunn et al., 2017; Huhn et al., 2018). All participants will also receive an intranasal naloxone kit (Narcan®), and participants will be instructed on its use. Any participant who leaves the study prematurely will still have received overdose education and naloxone.

###### Maintenance Phase (Weeks 1-8 after experimental drug administration)

Participants will complete weekly follow-up visits until 4-weeks post dosing session. During these visits, they will complete psychological questionnaires and cognitive tasks, provide a urine sample that will be tested for illicit substance use and pregnancy and report on adverse events (AEs). AEs can also be reported via phone at any point in the study. Urine samples may also be collected at laboratory local to the participant (e.g. Quest) or by study staff at a private location in the community, (e.g. participant's home).

Participants will continue to receive maintenance buprenorphine, either under the care of their own outpatient provider or a study physician. If participants choose to discontinue buprenorphine, they will be offered to be tapered off buprenorphine according to standard clinical practice under the care of a study physician or their own buprenorphine provider. Participants prescribed buprenorphine by the study team will be referred to further treatment in the community 4-weeks post dosing session.

###### Integration Sessions:

During the meetings with the session facilitators after the dosing session (Integration Sessions 1–4), participants will complete additional questionnaires. During Integration Session 1 (the visit immediately following a 30 mg psilocybin or 1 mg psilocybin session), the facilitators will also complete questionnaires retrospectively rating various behaviors and experiences observed on the session day and reported by the participant during the meeting, and participants will be asked to discuss the narrative description of their experimental drug administration session. Additional contact hours may be scheduled if it is judged that the participant would benefit from further meetings with study staff to discuss experiences from the session.

*Short Term Follow-up Phase*

Participants will complete short-term follow up visits at 6 and 8 weeks after the experimental drug administration session. Similarly to the maintenance phase, urine samples may also be collected at laboratory local to the participant (e.g. Quest) or by study staff at a private location in the community, (e.g. participant's home).Following the last 8-week primary outcome timepoint, participants will be transitioned to long term follow up.

###### Long Term Follow-up Phase

Participants will complete long term follow-up visits at 3, 6, and 12-months after the experimental drug administration session. As stated above, participants who decline referral to further outpatient buprenorphine treatment in the community entirely will be offered to be tapered off buprenorphine according to standard clinical practice under the care of a study physician or the outpatient provider who completed the buprenorphine induction.

**Session Facilitator Telephone Meetings:** In order to provide ongoing clinical support after the session experiences, telephone discussions may occur throughout study participation if it is judged that this additional support would be helpful.

**Video and audio recordings:** To permit objective assessment of participants and of facilitator-participant interactions, video and audio recordings may be taken during preparation, experimental drug administration sessions, integration, and follow-up sessions. These may be reviewed by investigators and these recordings may provide a rich source of additional data about subject comments and behavior during the session that may be useful in characterizing the effects of psilocybin. Video and audio recordings will be treated as confidential research materials and will be stored in locked offices and on password-protected, HIPAA compliant systems. Some sessions may occur via telephone or video conferencing (e.g. if a participant is unable to travel to our study site for an integration session or for a follow-up qualitative interview). Such sessions may be recorded using an encrypted video format (e.g. JH Zoom or Teams).

**Collection and storage of electronic information:** Study data are collected and stored in validated electronic data capture systems (REDCap and Qualtrics), which include controlled access, audit trails, and secure record management. SharePoint is used for operational visualization of study details (e.g., contact logs indicating study visit dates, operational reminders, contact information) but is not used for long-term data storage. All study files are backed up using a multilayered process. Files are backed up twice daily to a Johns Hopkins–managed, access-restricted computer located in Mason F. Lord, Room 319. This computer serves as a secure secondary repository under centralized IT administration. Additionally, daily backups are written to an encrypted external hard drive, ensuring protected offline redundancy.

Data sharing with Cleveland Clinic collaborators will occur via secure access to JHU REDCap. This study requires specialized clinical consultation from addiction psychiatrists at Cleveland Clinic who possess essential domain expertise in opioid use disorder treatment. These collaborators will provide critical interpretation of clinical notes to ensure accurate assessment of study outcomes and clinical variables related to addiction treatment. Cleveland Clinic will also perform data capture on Hopkins Qualtrics and use Hopkins SharePoint as described above. Full data sharing, including PHI, is described in the informed consent document.

**Covid-19 Precautions:**

All study procedures will adhere to current Covid-19 guidance as determined by the JHU School of Medicine.

All study meetings except experimental drug administration sessions will have the option to be completed remotely using a secure online, HIPAA-compliant platform such as JH Zoom or Teams.

Participants will be provided an information sheet about COVID-19 per JH SOM Research Visit Guidelines, as well as information about personal protective equipment (PPE) requirements for their upcoming visit. Participants will be encouraged to socially distance per national and regional guidelines. Written informed consent will be updated to reflect the measures described herein.

**Prior to in-person visits**

**Orienting participants**: Participants will be provided an information sheet about COVID-19 per JH SOM Research Visit Guidelines, as well as information about personal protective equipment (PPE) requirements for their upcoming visit.

**Screening**: Participants will complete a pre-visit COVID-19 symptom questionnaire within 24 hours of their visit, and/or be screened with a symptom questionnaire upon arrival at the Center for Psychedelic and Consciousness Research (CPCR). The screening questionnaire will assess for possible COVID-19 symptoms including:

d. **Justification of why participants will not receive routine care or will have current therapy stopped.**

Not applicable. Participants will be treated with standard of care, buprenorphine, throughout the study period. At the short-term follow-up phase, participants will continue buprenorphine treatment with their current outpatient provider or be referred to one in the community. If patients, at any point, wish to discontinue buprenorphine maintenance, they will be offered to be tapered off buprenorphine according to standard clinical practice under the care of a study physician or the outpatient provider who completed the buprenorphine induction, which is standard of care for patients with OUD.

**Multisite procedures**

This will be a multi-site study that will also take place at Cleveland Clinic. Both studies will occur under the same IND with Sandeep Nayak MD as the sponsor. Activities at Cleveland Clinic will be covered by their own IRB, though they will perform identical study procedures with Johns Hopkins serving as the coordinating center. Brian Barnett MD, a psychiatrist with experience in clinical trials of psilocybin, will serve as the site PI at Cleveland Clinic. Data between sites will be shared via a collaboration agreement and Cleveland Clinic will use Johns Hopkins data capture (Redcap and Qualtrics). No funding transfers will take place between Johns Hopkins and Cleveland Clinic. Sandeep Nayak MD will be responsible for data and safety monitoring of adverse events. Both sites will be in regular communication regarding adverse events and participant status.

This study requires specialized clinical consultation from addiction psychiatrists at Cleveland Clinic who possess essential domain expertise in opioid use disorder treatment. These collaborators will provide critical interpretation of clinical notes to ensure accurate assessment of study outcomes and clinical variables related to addiction treatment. Full data sharing, including PHI, is described in the informed consent document and will occur via secure access to JHU REDCap.

**Study monitoring and quality assurance**

The PI is responsible for internally monitoring the study. Data must be reviewed to assure the validity of data, as well as the safety of the subjects. The PI will also monitor the progress of the trial, review safety reports, and clinical trial efficacy endpoints.

Additionally, scheduled meetings will take place at least monthly and will include the protocol Principal Investigator, collaborators and co-investigators involved with the conduct of the protocol.

During these meetings the investigators will discuss matters related to: the safety of protocol participants, validity and integrity of the data, enrollment rate relative to expectation, characteristics of participants, retention of participants, adherence to protocol (potential or real protocol violations), data completeness, and progress of data for secondary objectives.

Internal monitoring and quality assurance will be conducted in accordance with CPCR SOP REG-002 and the study-specific Clinical Trial Monitoring Plan. The Senior Compliance Monitoring Specialist (SCMS) will lead routine monitoring activities approximately every six months at each site, including review of informed consent documentation, source document verification for critical data, eligibility verification, adverse event reporting, and regulatory binder completeness. Monitoring may also be triggered by safety concerns, protocol deviations, or data quality issues. Refer to the Clinical Trial Monitoring Plan for details.

**Coordinating site and participating site**

JHU will serve as the coordinating site.

The coordinating site must:

• Verify that each participating institution has a Federal Wide Assurance (FWA) number.

• Confirm that IRB approval has been obtained at each participating site prior to their first patient registration

• Maintain copies of IRB approvals from each site

• Implement central patient registration

• Prepare all submitted data for review by the study PI (Sandeep Nayak, MD)

• Establish procedures for documentation, reporting, and submitting of adverse events to the study PI (Sandeep Nayak MD) and all applicable parties

• Facilitate audits by securing selected source documents and research records from participating sites for audit, or by conducting audits at participating sites

Participating sites are responsible for performing the following tasks:

• Follow the protocol as written

• Collect and submit data according to the schedule specified by the protocol

• Sign informed consents promptly

• Provide sufficient experienced clinical and administrative staff, as well as adequate facilities and equipment to conduct a collaborative trial according to the protocol

• Maintain regulatory binders, and provide copies of all required documents

• Comply with auditing and monitoring requests

Please see Clinical Trial Monitoring Plan for complete information.

### 4. Inclusion/Exclusion Criteria

#### 5. Inclusion Criteria:

- Age 21-70 years
- Have given written informed consent
- Meet DSM-5 criteria for OUD
- Willing to undergo buprenorphine induction, has undergone buprenorphine induction in the past 3 weeks, or are in buprenorphine treatment with ongoing use of other opioids (evidenced by positive urine toxicology for buprenorphine and another opioid at time of screen)
- Has access to stable housing
- Can read, write, and speak English fluently
- Be judged by study team clinicians to be at low risk for suicidality
- Expresses a desire for sustained recovery from disordered opioid use.
- If not on buprenorphine already, deemed clinically appropriate for buprenorphine induction by study physician

#### 6. Exclusion Criteria:

**General medical exclusion criteria:**

- Women who are pregnant, nursing, or not practicing an effective means of birth control (e.g. implants, injectables, combined oral contraceptives, intrauterine device (IUD) or vasectomized partner)
- Cardiovascular conditions: hypertension with resting blood pressure systolic >160 or diastolic >100, angina, a clinically significant ECG abnormality (e.g., atrial fibrillation, QTc > 450 for males, QTc > 470 for females), TIA in the last 6 months stroke, peripheral or pulmonary vascular disease, cardiac valvulopathy
- Epilepsy
- Insulin-dependent diabetes; if taking oral hypoglycemic agent, then no history of hypoglycemia
- Currently taking antipsychotics, MAO inhibitors, or antidepressant medications other than SSRIs, SNRIs, or bupropion. Allowable bupropion doses for participants will be ≤300mg/day.
- Currently taking efavirenz, Acetaldehyde dehydrogenase inhibitors such as disulfiram (Antabuse), Alcohol dehydrogenase inhibitors, or UGT1A9 inhibitors or UGT1A10 inhibitors such as phenytoin, regorafenib, eltrombopag.
- Currently taking methadone or naltrexone
- Currently on longstanding buprenorphine maintenance (3+ weeks post-induction)
- Unable or unwilling to discontinue acid-reducing agents or major metabolizing enzyme inhibitors for 5-half lives prior to the experimental dosing session.
- Have a seizure disorder, multiple sclerosis, history of significant head trauma, CNS tumor, movement disorders or any neurodegenerative condition.
- Be judged by a study team clinician to be at risk for moderate or severe alcohol or benzodiazepine withdrawal.
- Allergic to buprenorphine
- For blood samples, the following lab values will be exclusionary: transaminases greater than x2 the upper limit of normal lab reference range, hemoglobin less than 11 g/d, and creatinine clearance < 40 ml/min using the Cockraft and Gault equation.
- Unable or unwilling to discontinue 5HT-2A antagonists at least 5 half-lives before the dosing session

*Buprenorphine*: Buprenorphine will be administered in the form of buprenorphine/naloxone SL filmstrips or buprenorphine HCl SL tablets, prescribed in the outpatient setting during induction, during maintenance and in long term follow-up (per a buprenorphine provider in the community). This is standard of care for the treatment of OUD and it will be used according to that indication and clinical judgment in this study. Participants may also receive buprenorphine in the form of long acting injectable buprenorphine prescribed during induction, maintenance, and in long term follow up by a provider in the community. The buprenorphine/naloxone maintenance phase will be open-label and is not experimental. Participants undergoing buprenorphine induction with a study team provider will be inducted onto buprenorphine with a target dose range of 8-32 mg over the course of 1-2 weeks. During the maintenance phase, buprenorphine will be continued, either by the participant’s own provider or a study physician. After eight weeks, participants will be referred a buprenorphine provider in the community if required.

b. **Justification and safety information if FDA approved drugs will be administered for non-FDA approved indications or if doses or routes of administration or participant populations are changed.**

Not applicable.

c. **Justification and safety information if non-FDA approved drugs without an IND will be administered.**

Not applicable. We have obtained a new IND for this study. Our group has successfully obtained INDs for psilocybin previously.

### 8. Study Statistics

#### a. Primary outcome variable.

The primary outcome variable will be non-buprenorphine opioid abstinence as verified by urine toxicology at each visit and Timeline Follow Back (TLFB). These will be assessed at the 8-week timepoint for the previous 3-weeks. Missing values will be presumed positive.

**Timeline Follow Back (TLFB) for Opioids and Other Drugs**: This is a self-report of drug use per day. The TLFB is a procedure frequently used in addiction research that asks participants to retrospectively quantitate their use of drugs.

**Urine toxicology:** Urine samples will be collected at each study visit and screened broadly for illicit drug use including opioids. Buprenorphine urine toxicology will also be collected following induction to gauge whether buprenorphine is being taken.

A co-primary outcome will be treatment retention at 8 weeks, as indicated by participants making all follow-up visits, indicating they are taking buprenorphine and with urine toxicology positive for buprenorphine. Further co-primary outcomes are number of days of illicit opioids used and number of negative urine toxicologies.

#### b. Secondary outcome variables.

*Secondary drug abstinence outcomes:* Secondary outcomes that are equivalent to the primary outcome will be investigated for other drugs including benzodiazepines, cocaine, etc. In addition point prevalence opioid abstinence at 8 weeks (evidenced by no past-week use of opioids on TLFB and negative urine toxicology), and proportion of patients meeting DSM-5 criteria for opioid and cocaine use disorders at the 8-week, 3-month, 6-month, and 12-month endpoint will be examined as a secondary outcomes.

*Delayed Discounting Questionnaire (DDQ):* The DDQ is a 27-item brief questionnaire used to establish delay/temporal discounting curves, which has been established to be reliable and useful in the study of substance use disorders, including opiate disorder (Kirby et al., 1999) . The items consist of two different dollar amounts, the second (and larger) of which would be given at a variable time interval in the future (rather than the first and smaller amount, which would be given immediately). Based on the responses provided, the rate at which participants discount reward over time is established. Steeper delay/temporal discounting is a common finding in substance use disorders and is thought to be a component underlying the disorder (Kirby et al., 1999)

### Table 1. A timeline summary of all measures.

|  | Initial In-Person Screening | Baseline / Initial Prep Assessments | Final Prep | Dosing Session | Integration 1 – Next day | Integration 2 – 1 week | Integration 3 – 2 week | Integration 4 – 4 week | 6 wk. Post Dose | 8 wk. Post Dose | 3 mo. Post Dose | 6 mo. Post Dose | 12 mo. Post Dose |
| --- | --- | --- | --- | --- | --- | --- | --- | --- | --- | --- | --- | --- | --- |
| Columbia Suicide Severity Rating Scale | **X** | **X** | **X** | **X** | **X** | **X** | **X** | **X** | **X** | **X** | **X** | **X** | **X** |
| MINI | **X** |  |  |  |  |  |  |  |  | **X** | **X** | **X** | **X** |
| Timeline Follow Back | **X** | **X** |  |  |  | **X** | **X** | **X** | **X** | **X** | **X** | **X** | **X** |
| Self-reported overdose |  |  |  |  |  | **X** | **X** | **X** | **X** | **X** | **X** | **X** | **X** |
| WHO-QoL-BREF |  | **X** |  |  |  | **X** | **X** | **X** | **X** | **X** | **X** | **X** | **X** |
| Urine toxicology | **X** | **X** |  | **X** | **X** | **X** | **X** | **X** | **X** | **X** | **X** | **X** | **X** |
| Blood laboratory tests | **X** |  |  |  |  |  |  |  |  |  |  |  |  |
| BDI-II |  | **X** | **X** |  | **X** |  | **X** | **X** | **X** | **X** | **X** | **X** | **X** |
| STAI |  |  | **X** |  |  |  | **X** | **X** | **X** | **X** | **X** | **X** | **X** |
| Brief Pain Inventory |  | **X** |  |  | **X** | **X** | **X** | **X** |  | **X** | **X** | **X** | **X** |
| Pittsburgh Sleep Quality Index |  |  | **X** |  |  |  |  | **X** | **X** | **X** | **X** | **X** | **X** |
| Carbon Monoxide reading |  | **X** |  |  |  | **X** | **X** | **X** | **X** | **X** | **X** | **X** | **X** |
| Fagerstrom Test for Nicotine Dependence |  | **X** |  |  |  | **X** | **X** | **X** | **X** | **X** | **X** | **X** | **X** |
| Opioid Craving Scale |  |  | **X** |  |  | **X** | **X** | **X** | **X** | **X** | **X** | **X** | **X** |
| Short Opioid Withdrawal Scale (SOWS) |  | **X** | **X** | **X** | **X** | **X** | **X** | **X** | **X** | **X** | **X** | **X** | **X** |
| Working Alliance Inventory |  |  | **X** |  |  |  |  |  |  | **X** |  |  |  |
| Patient Global Impression of Improvement (PGI-I) |  |  |  |  |  |  | **X** | **X** | **X** | **X** | **X** | **X** | **X** |
| Consciousness attribution questionnaire |  | **X** |  |  | **X** |  |  |  |  | **X** | **X** | **X** | **X** |
| Belief change questionnaires |  |  | **X** |  | **X** |  |  |  |  | **X** | **X** | **X** | **X** |
| Heart Rate / Blood Pressure | **X** |  |  | **X** |  |  |  |  |  |  |  |  |  |
| Mystical Experience Questionnaire |  |  |  | **X** |  |  |  |  |  |  |  |  |  |
| 5-Dimensional Altered State of Consciousness Rating Scale (5DASC) |  |  |  | **X** |  |  |  |  |  |  |  |  |  |
| Challenging Experience Questionnaire |  |  |  | **X** |  |  |  |  |  |  |  |  |  |
| Psychological Insight Questionnaire |  |  |  | **X** |  |  |  |  |  |  |  |  |  |
| Visual Effects Questionnaire |  |  |  |  |  |  |  | **X** |  | **X** | **X** | **X** | **X** |
| Opioid Purchasing Task |  | **X** |  |  |  | **X** | **X** |  |  |  | **X** | **X** | **X** |
| Reversal learning task |  |  | **X** |  | **X** |  |  | **X** |  | **X** |  |  |  |
| Blind assessment |  |  |  | **X** |  |  |  |  |  |  |  |  |  |
| Experiences in Close Relationships Scale (ECR-S) |  | **X** |  |  |  |  | **X** |  |  | **X** | **X** |  |  |
| Watts Connectedness Scale |  | **X** |  |  |  |  |  | **X** |  | **X** | **X** | **X** |  |
| The Mentalization Scale (MentS) |  | **X** |  |  |  |  | **X** |  |  |  | **X** |  |  |
| Credibility and Expectancy Questionnaire derived items |  | **X** |  |  | **X** |  |  |  |  |  |  |  |  |
| Delayed Discounting Questionnaire |  | **X** |  |  | **X** |  |  |  |  | **X** |  | **X** |  |
| MINI Opioid and Cocaine Use Disorder Section |  |  |  |  |  |  |  |  |  | **X** | **X** | **X** | **X** |

All study procedures at the Cleveland Clinic will be the same as those conducted at the Johns Hopkins site and receiving drug product supply for Usona

c. **Statistical plan including sample size justification and interim data analysis.**

This is a randomized controlled study of the efficacy of 30 mg psilocybin versus 1 mg (effectively a placebo). The primary outcome variables will be a between group comparison of percent of participants with opioid use (via self-report and urine toxicological verification) at the 1 month follow up. Randomization will be stratified by the duration of buprenorphine treatment at the time of consent, with one category for new or recently treated subjects and another for those undergoing long-term treatment.

The results of a Bayesian power analysis are shown in the table below with 10,000 simulated studies each for a range of true effect sizes (as absolute risk reductions).

| **True ARR** | **mean (SD)**  **sample size** | **% trials positive**  **(BF >= 6)** | **% trials indeterminate**  **(1/6 < BF < 6)** | **% trials negative**  **(BF <= 1/6)** |
| --- | --- | --- | --- | --- |
| 40% | 35.9 (19.2) | 97.54 | 2.45 | 0.01 |
| 30% | 50.8 (26.8) | 82.73 | 17.9 | 0.08 |
| 20% | 67.9 (27.1) | 50.31 | 48.54 | 1.15 |
| 10% | 78.7 (22.1) | 20.44 | 72.66 | 6.9 |
| 0% | 78.1 (19.4) | 2.47 | 61.46 | 36.07 |

Thus, this design affords 98% power to detect a true ARR of 40%, 83% power to detect a true ARR of 30%, and 50% power to detect a true ARR of 20%. For an expected ARR of 30%, this Bayesian sequential design will require on average 51 participants. Due to resource constraints, we will set a maximum sample size of 90. If the study results are indeterminate after 90 participants, this will be evident via an indeterminate Bayes factor, and these results will nonetheless provide useful preliminary data indicating whether follow up investigation in this area is warranted. On average, Bayesian sequential trials allow smaller sample sizes than typical frequentist fixed sample size designs, while maintaining comparable error rates (Schönbrodt et al., 2017; Schönbrodt & Wagenmakers, 2018).

Below are prior predictive simulations demonstrating the justification for the choice of prior.

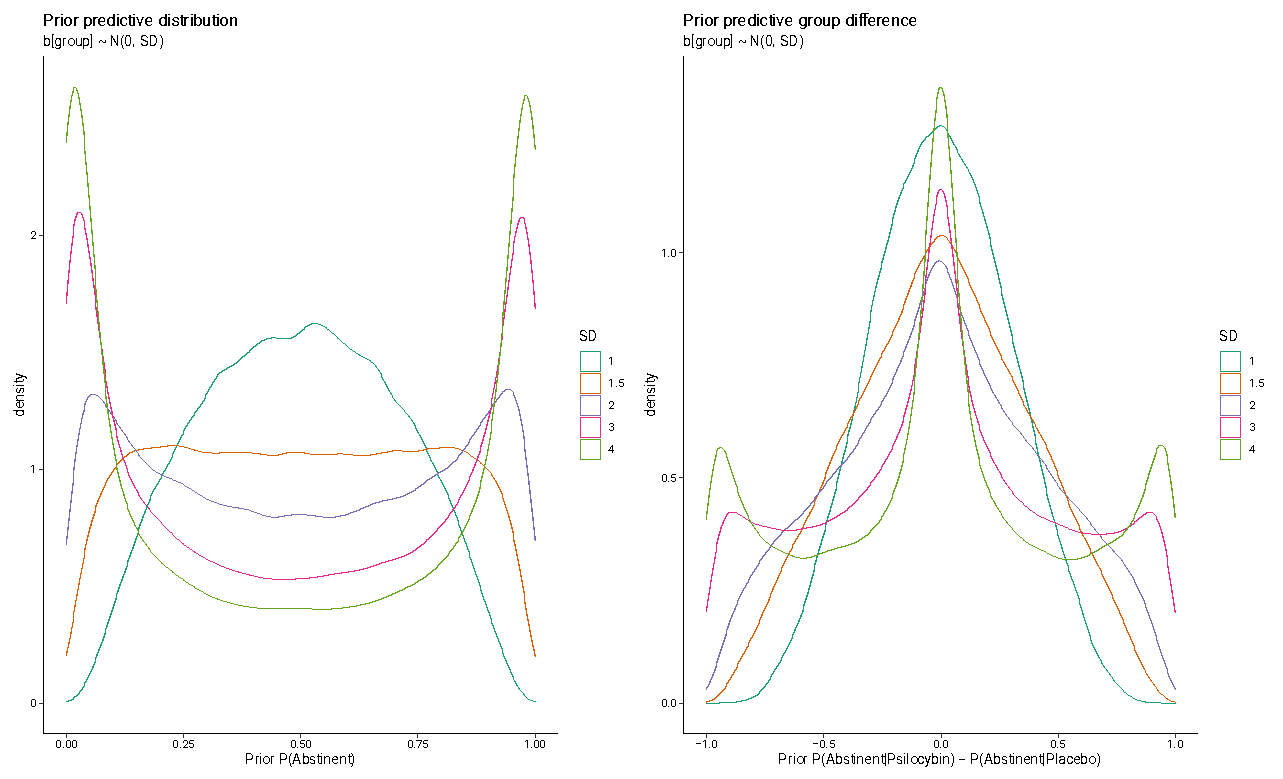

Similar secondary analyses will be performed for continuous abstinence and past week abstinence of other drugs (e.g. cocaine, alcohol, benzodiazepines). Between groups comparisons of other secondary measures will examine differences between active and control groups across treatment conditions on variables such as use of other drugs, smoking, pain and sleep using Bayesian linear regressions. In addition, a regression analysis of intensity of subjective effects on body weight will be performed to gain further understanding of fixed-dose regimens.

Each primary session monitor and assistant monitor will be knowledgeable about the medical and psychological markers of potential adverse reactions to the drug session. Before each drug session, study personnel will interview the monitors and the participant. If the investigator believes that the session is contraindicated, the session will be canceled or postponed. During each drug session, at least one monitor will be present in the session room with the participant at all times. A second monitor will provide continuous monitoring via live, real-time video, with the capacity to intervene if necessary, at all times during the session. The presence throughout the session of the one or more monitors, with whom the participant will have engaged in a period of trust-building, will provide reassurance.

There are several physicians on the study team who will be involved in screening, medical coverage during dosing, and available throughout for management and disposition of medical concerns that arise through the course of the trial. These include Eric Strain MD, Mary Yaden MD, Azin Bekhrad MD, Timur Suhail-Sindhu MD, David Wolinsky MD, Denis Antoine MD, Mazen Atiq MD, Idris Leppla MD, and Sandeep Nayak MD.

##### Medical Emergency Procedures:

The physician will be on site within 5 minutes of the dosing room for at least 3 hours or until the peak effects of psilocybin have subsided, whichever is longer. We are confident that this duration of medical coverage is sufficient based on the known time-course of psilocybin and based on our previous studies of psilocybin (Griffiths et al. 2006, 2011, 2018). Acute anxiety, agitation or panic will be handled with reassurance. In the unlikely event that these symptoms do not respond to reassurance, or in the unlikely event that the volunteer experiences psychosis, clinical judgment will determine the most appropriate medical treatment. Oral benzodiazepine will be available for on-site treatment of acute anxiety if needed (e.g., oral diazepam). An oral anti-psychotic will be available for on-site treatment of psychosis (e.g., oral tablets or orally disintegrating tablets of risperidone). (Note: The use of emergency medications for acute anxiety or psychosis will be at the judgment of the treating physician; use of specific medications is not protocolized). In research with psilocybin (our ongoing studies; Strassman 1992; IND 39,258; Strassman personal communication), similar precautions were taken; however, there were no reactions requiring pharmacological or physician intervention.

For participants enrolled with systolic blood pressure >139 or diastolic blood pressure >89, an ACLS-certified provider (MD, RN, NP, or PA) will additionally be present on the Behavioral Pharmacology Research Unit at all times during medical monitoring of the psilocybin session.

In the unlikely event of a medical or psychiatric emergency that takes place after drug administration and that cannot be safely managed by staff with reassurance or pharmacological intervention, EMS will be contacted to facilitate transfer to the Bayview Medical Center Emergency facility, which is located roughly 500 meters from the CPCR. In the event of an acute coronary event, the study physician will begin Basic Life Support and EMS will be contacted to facilitate transfer to the BMC ED.

All study procedures at the Cleveland Clinic will be the same as those conducted at the Johns Hopkins site and receiving drug product supply for Usona

##### Cardiovascular Monitoring During Psilocybin Session:

Heart rate and blood pressure will be measured before drug administration, at 30, 60, 90, 120 minutes after drug administration, and then at least hourly until at least 6 hours after drug administration. Heart rate and blood pressure assessments will be obtained after the participant has been sitting or recumbent for at least 5 minutes.

Baseline blood pressure will be assessed before capsule administration (e.g., approximately 5-10 minutes before). If the initial assessment (the mean of at least two readings separated by at least 2 minutes) of baseline blood pressure exceeds either 160 systolic or 100 diastolic, periodic blood pressure readings will be obtained (e.g. at 5-minute intervals) to determine if the elevation may be temporary (e.g. due to anticipatory anxiety). If blood pressure decreases to (or below) 160 systolic and 100 diastolic, capsule administration will proceed. If baseline blood pressure continues to exceed either 160 systolic or 100 diastolic, periodic blood pressure readings will be continued and the study physician will be contacted. The study physician can authorize drug administration if the study physician believes that it is safe to proceed and if the last two blood pressure readings do not exceed 170 systolic or 105 diastolic.

###### SBP >180 or DBP >110 during session

During an experimental session, if systolic pressure is >180, diastolic >110, the study physician will be notified and vital signs will be checked every 10 minutes until systolic pressure is <180, and diastolic <110. Participants will be evaluated for signs of hypertensive emergency, including blurred vision, new onset chest pain, and severe headache. If participants are symptomatic, the study physician will be immediately contacted to evaluate the participant. Participants who have elevated blood pressure and any of these symptoms will be administered captopril 25mg at the discretion of the study team physician.

If blood pressure is 181–200 systolic and/or 111–120 diastolic for more than 30 minutes and the participant is not symptomatic, session monitors will contact the study physician to evaluate the participant. For these asymptomatic participants, the study physician may administer captopril 25mg at the discretion of their clinical judgment.

If there is no evidence that blood pressure is trending upwards at the second serial follow up reading after the initial elevated reading (with readings obtained 10 minutes apart), the study physician can authorize changing the frequency of blood pressure assessments to 30-minute intervals. When blood pressure has decreased to (or below) 180 systolic and 110 diastolic, blood pressure assessments will resume at originally scheduled timepoints (e.g. at post-administration minutes 30, 60, 90, etc.). These criteria are listed on the data collection form used by session monitors.

###### SBP >200 or DBP >12 0 during session

Participants with systolic blood pressure > 200 and/or diastolic > 120 may be treated with captopril 25mg at the discretion of the study physician and continue serial 10-minute vital signs until blood pressure is < 180 systolic and < 110 diastolic whether or not they are symptomatic. The study physician may administer another dose of captopril 25mg at their discretion at 30 minutes following the first dose if BP remains > 200 systolic, > 120 diastolic, or with associated symptoms. If blood pressure remains >200 systolic or >120 diastolic, at the judgment of the treating physician, the participant may be treated with oral clonidine (e.g. 0.1 mg) and/or may be immediately transported to the Emergency Department. (Note: The use of emergency medications such as clonidine in this situation will be at the judgment of the treating physician; this is not protocolized).

As above, if blood pressure decreases and remains between 180-200 systolic and/or 110-120 diastolic and remains so for 30 minutes (3 serial measurements) with no indication of increasing, the study physician may authorize reducing the frequency of vital signs measurements to every 30 minutes.

##### Nicotine Withdrawal

To minimize the risk of discomfort or adverse effects related to nicotine withdrawal, participants who are identified by a study physician as potentially at risk will be offered a 14 mg nicotine patch at the beginning of their dosing session. This precaution is intended to ensure participant comfort during the session, particularly for those with a history of regular nicotine use. Participants will have the opportunity to discuss any concerns or preferences with the study physician prior to patch application.

##### Exiting the Drug Session:

Participants will remain under observation at least 6 hours and until subjective and objective drug effects have subsided. Criteria include orientation to person, place, time and situation, ability to ambulate unassisted, clear and logical thought process (i.e. resolution of any formal thought disorder), vital signs are stable on two readings at least 15–30 minutes apart, blood pressure does not exceed the pre-session dosing threshold or does not exceed the participant's pre-session baseline by more than 20 mmHg systolic or 10 mmHg diastolic.. Subtle perceptual changes may remain such as increased luminescence, as well as physical effects such as headache and nausea. In the unlikely event that participants require further monitoring on site (e.g. persisting drug effects or unanticipated stressors at home) they may stay at the CRU overnight with nursing supervision. Both the study staff and medical personnel will be on call via telephone for 24 hours following the drug session in order to assist with any post-session adverse reactions. Prior to discharge, a study physician will assess for serotonin syndrome and document using Hunter’s criteria for individuals who are taking a serotonin reuptake inhibitor.

Upon discharge, participants will be sent home accompanied by a trusted friend or family member identified in advance of the dosing session; study staff will not serve in this role. Participants who do not have a trusted friend or family member available at the time of discharge will remain overnight at the CRU for nursing supervision, consistent with the overnight monitoring provision above.

**Post-session Headache:**

Psilocybin has been shown to cause a dose-dependent, transient headache starting about 7 hours after administration (Johnson et al., 2012). Participants will be allowed to bring oral analgesics (e.g., acetaminophen or ibuprofen) on their session day and, if needed, self-administer these medications at the end of a session (at least 6 hours after psilocybin administration).

**Risks of buprenorphine and Opioid Use Disorder**

By nature of the inclusion criteria, this study recruits participants who are at heightened risk of sequelae of disordered opioid use including infection and overdose. This is mitigated by the standard of care in the form of buprenorphine, which would mitigate the overdose risk in this population.

Buprenorphine can precipitate withdrawal in individuals dependent on opioids, particularly in those dependent on fentanyl. Waiting until individuals are in sufficient withdrawal as well as initiating buprenorphine doses in repeated low doses (Rosado et al., 2007) mitigates the risk of precipitated withdrawal.

In addition, all participants at the preparatory visit 1 will be provided with naloxone, an opioid antagonist which can reverse overdose and can be administered intramuscularly or intranasally and instructions on use following acceptance into the study. Naloxone distribution to individuals who use heroin is likely to reduce overdose deaths (Coffin & Sullivan, 2013).

**Minimizing risks associated with suicide**

If a participant develops suicidal ideation with some intent to act (based on clinical judgment of a study team physician or the Columbia Suicide Severity Rating Scale) a study physician will further assess suicide risk.

For in-person assessments, if the study physician deems that the participant is at high acute risk of suicide, 911 will be contacted to escort the participant to the Bayview Medical Center (BMC) Emergency Department (ED). Study staff will coordinate arrival of the first responders at the CPCR, and will notify BMC Building G (the location of the CPCR) security of the situation. An approved licensed person (e.g. M.D., LCPC, LCSW-C) will complete an Emergency Petition for the participant with imminent suicide risk who refuses to be evaluated for further care. If an approved licensed person is not available, study staff will contact Baltimore City police who also can complete an emergency petition. If this occurs, the study PI (Dr. Nayak) must be involved in the process.

For telephone assessments, if the study physician deems that the participant is at high acute risk of suicide, one or more of the following actions will be taken: 1. Instruct participant to come to the Bayview Medical Center Emergency Department for further evaluation, if s/he is able and willing to do so. Study staff will confirm participant’s arrival to the ED and provide collateral to ED evaluators; 2. If available, contact a mobile crisis response team where the participant is located to have the participant evaluated in the community; 3. Call 911 or law enforcement local to the volunteer to have patient transported to an emergency room by either emergency medical personnel or police. The study clinician will also decide if this participant will be removed from the study or if they can continue in non-experimental sessions after stabilization.

If the study physician determines that level of risk is elevated by does not warrant emergency evaluation and treatment, the study physician may increase frequency of assessments (via telephone or in-person) of the participant’s depressive symptoms and suicide risk. The study physician will assist in identifying resources for outpatient care, or provide referrals if the participant is local.

j. **Plan for reporting unanticipated problems or study deviations.**

The investigators will report adverse events to the IRB according to the Johns Hopkins and federal guidelines.

k. **Legal risks such as the risks that would be associated with breach of confidentiality.**

While breach of confidentiality could be embarrassing and disturbing, study records involve no documentation of specific illegal acts.

l. **Financial risks to the participants.**

Participants will not bear any financial risk.

### 10. Benefits

a. Description of the probable benefits for the participant and for society.

Participation in this study may lead to improvement in OUD, including decreased opioid use. There is also preliminary evidence that psilocybin may improve mood (Carhart-Harris et al., 2016; Griffiths et al., 2016). Preliminary evidence from our group demonstrates that psilocybin administered in a supportive environment may reduce tobacco use, which is a secondary aim of this study (Johnson et al., 2014).

However, no particular benefit from the drug session can be promised to volunteers in this study. All volunteers may benefit from the general review of life values and direction that will occur in meetings with the study staff over a period of several months. Society will benefit from gaining a more detailed understanding of the effects of psilocybin on substance use cessation.

### 11. Payment and Remuneration

a. Detail compensation for participants including possible total compensation, proposed bonus, and any proposed reductions or penalties for not completing the protocol.

Funding for this compensation will be provided by the research study budget. Participants will receive $30 for completing the screening visit, $30 for the baseline visit, and $150 for the experimental drug administration session. In weeks 1-4, participants will receive $25 for the first urine sample provided, $30 for the second, $35 for the third and $40 for the fourth. In weeks 6 and 8 participants will be compensated $100 for each urine sample. They will also receive $75 at 3, 6, and 12 month follow up visits. Participants may be paid up to $765 in this study. No penalties will be assessed for not completing the protocol. Volunteers will receive free parking vouchers for all scheduled study visits.

Enrolled participants will be compensated $50 for each eligible individual they refer to the study who are screened and successfully enrolled in the study.

The study will offer reimbursement through the Greenphire ClinCard Program. The standard Greenphire information sheet will be used to explain the use of the ClinCard payment method to you.

### 12. Costs

a. **Detail costs of study procedure(s) or drug (s) or substance(s) to participants and identify who will pay for them.**

Other than travel to and from the study site, there are no additional costs to participants. All treatment counseling and pharmacotherapy will be provided at no additional cost to the participant. Furthermore, participants and family or friends who pick up participants after psilocybin sessions will be provided with free parking vouchers for all in-person meetings.
