## Supplement for "A Single High Dose of Psilocybin Increased Opioid Abstinence but Not Buprenorphine Adherence in Patients With Opioid Use Disorder: A Bayesian Sequential, Double-Blind Randomized Controlled Trial"

Supplementary Material

### Blinding

At the end of the dosing session, participants guessed their dose (“high dose”, “low dose” or “I don’t know”) and scored a visual analogue scale from -50 (sure it was the low dose) to +50 (sure it was the high dose). The scale was recorded independently of the guess, including for participants who selected “I don’t know”.

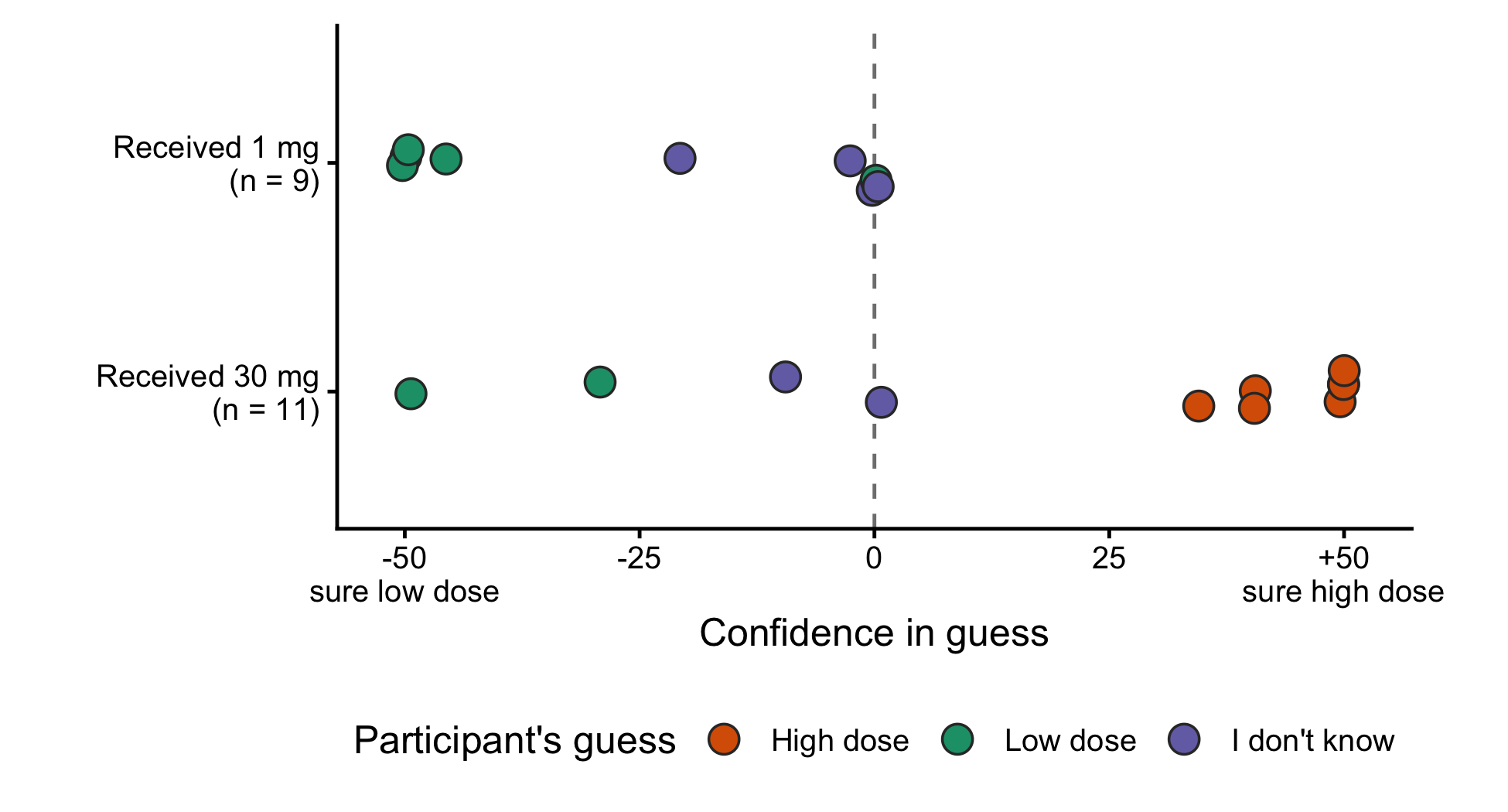

**Supplementary Figure S1. Confidence in dose guess by allocation.** Each dot is one participant, placed by the confidence VAS (-50 = sure low dose, 0 = no idea, +50 = sure high dose) and colored by the dose the participant guessed. Dots are jittered vertically and horizontally for visibility. The dashed line marks 0.

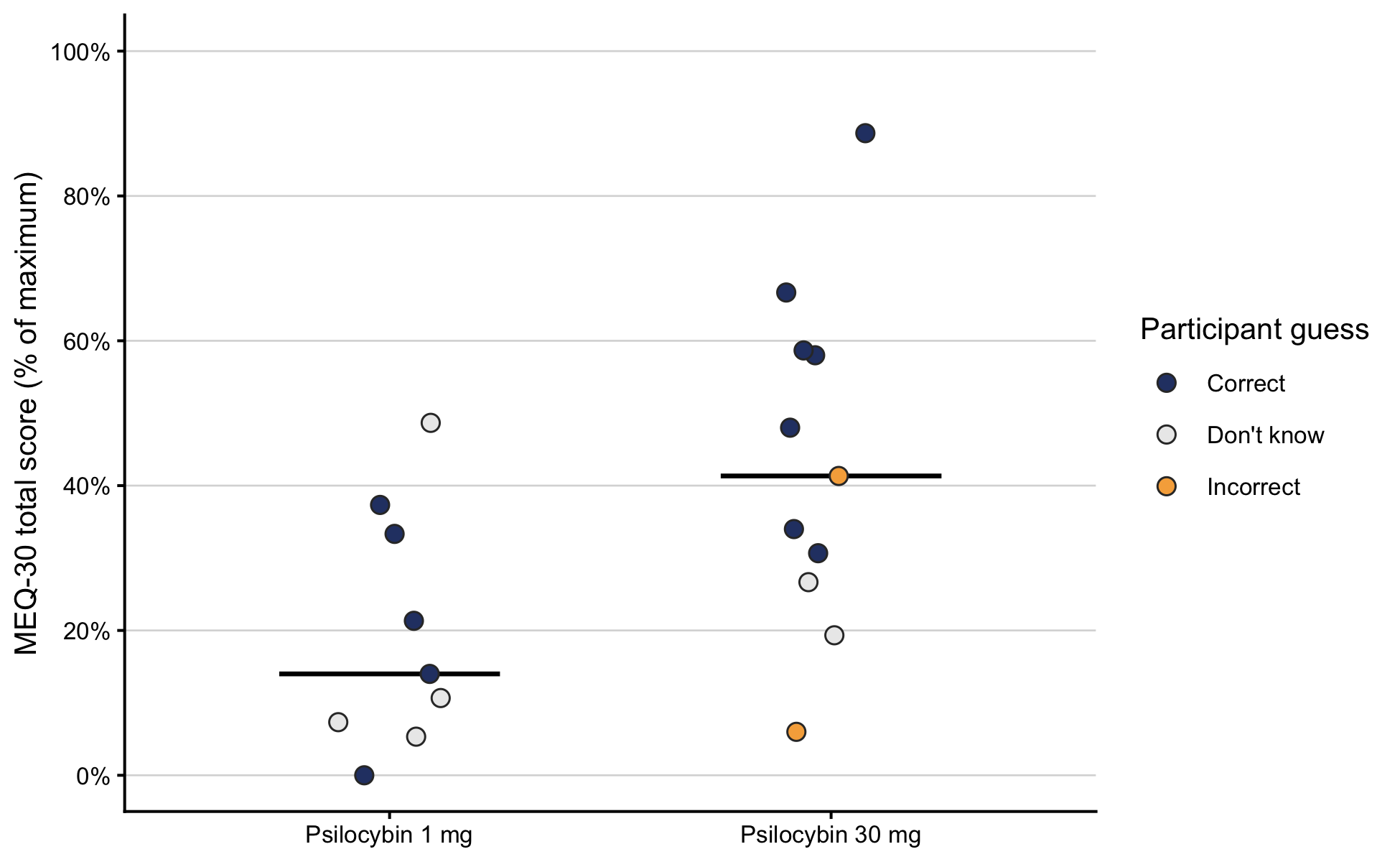

**Supplementary Figure S2. Mystical experience scores by dose received and by participant’s guess of dose.** Mystical Experience Questionnaire (MEQ-30) total score, as a percentage of the maximum. Each point is one participant, colored by whether the participant’s guess of dose was correct, incorrect, or don’t know. Horizontal bars show the median.

### Prior predictive simulations

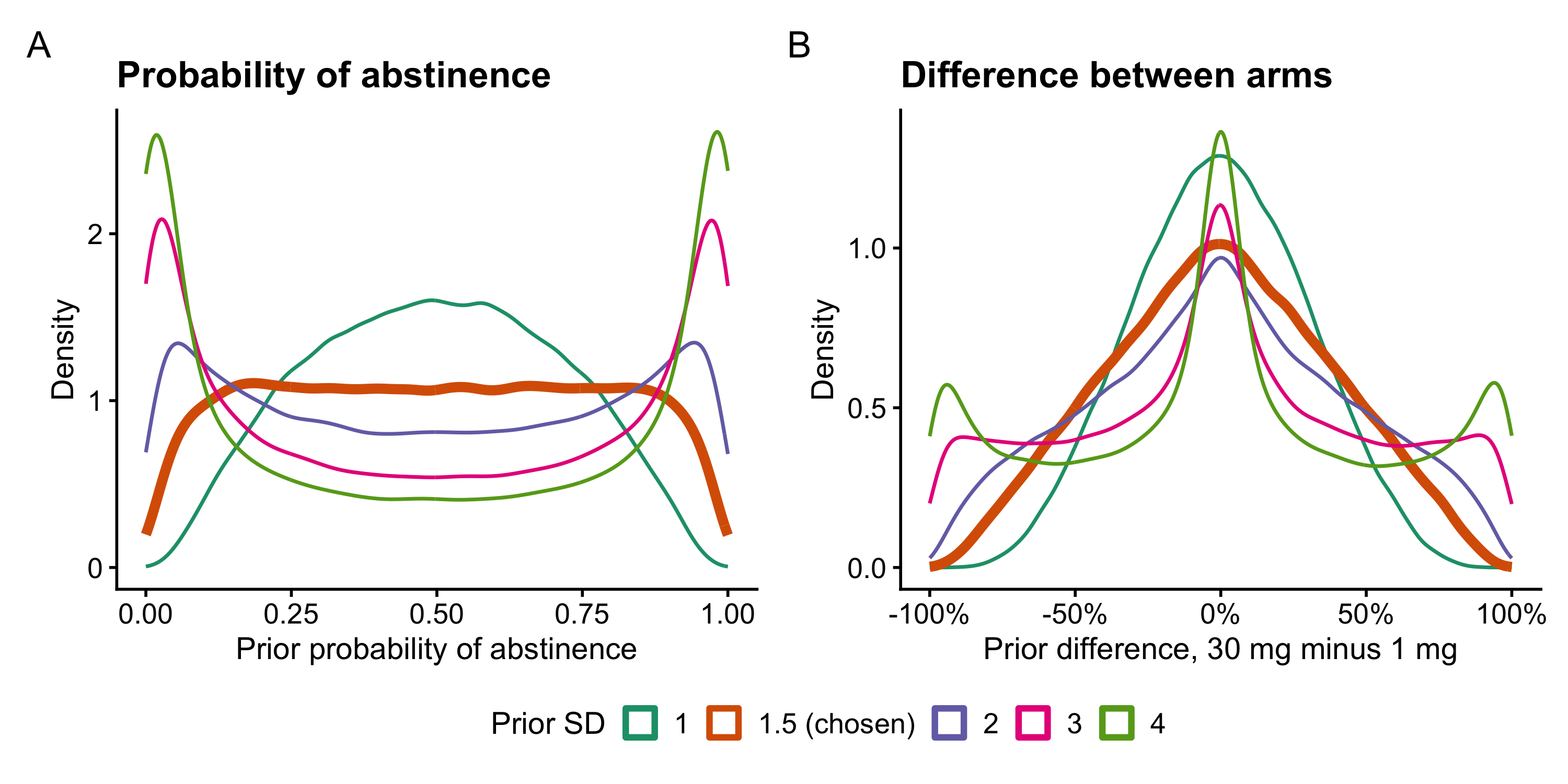

**Supplementary Figure S3. Prior predictive distributions for the primary abstinence model.** Distributions under Normal(0, SD) priors on each arm’s logit, SD = 1, 1.5, 2, 3 and 4 (100,000 draws each). A: implied prior distribution of the probability of abstinence in one arm. B: implied prior distribution of the difference in abstinence probability between the 30 mg and 1 mg arms. The thick line is the prior used (SD = 1.5).

A Normal(0, 1.5) prior on each arm’s logit gives a nearly uniform prior over the probability of abstinence, so no abstinence rate is favored in advance. Smaller SDs concentrate prior mass near 50%, and larger SDs (2, 3, 4) pile mass near 0% and 100%, implying that near-certain success or failure in each arm is more plausible than moderate rates. The prior difference between arms is centered on zero in every case. Its 89% interval is about -48 to 47 percentage points at SD = 1, -63 to 63 at SD = 1.5, -73 to 73 at SD = 2, -87 to 87 at SD = 3 and -94 to 94 at SD = 4. SD = 1.5 was chosen as weakly informative: it is centered on no difference and does not concentrate prior mass at the extremes. Prior simulations were run independently by SMN and BAB with similar results.

### Prior sensitivity

**Supplementary Table S1. Prior sensitivity of the primary abstinence result.** Bayes factor (BF10) and posterior probability that the 30 mg abstinence rate exceeds the 1 mg rate, for the primary abstinence outcome at 8 weeks, under Normal(0, SD) priors on each arm’s logit. The BF exceeded the prespecified threshold of 6 for the prior used and for wider priors, and fell below it (4.9) with SD = 1. The posterior probability of a benefit of 30 mg was 95% or higher under every prior.

| Prior SD (logit scale) | BF10 | P(difference > 0), % |
| --- | --- | --- |
| 1 | 4.9 | 95.5 |
| 1.5 (prespecified) | 6.9 | 97.3 |
| 2 | 7.9 | 97.9 |
| 3 | 8.7 | 98.2 |

### Buprenorphine adherence definitions

The co-primary buprenorphine outcome in the protocol was retention at 8 weeks, as indicated by participants making all follow-up visits, indicating they are taking buprenorphine and with urine toxicology positive for buprenorphine. We scored it as a buprenorphine-positive urine at every follow-up visit (day 1 and weeks 1, 2, 4, 6 and 8) together with buprenorphine on every day of the timeline followback from the day after dosing to week 8. A missing urine or an undocumented TLFB day counted as not adherent. Supplementary Table S2 also shows a shorter window, weeks 5 to 8, which was used in an earlier analysis. Under the protocol definition the Bayes factor favored no increase in adherence with 30 mg (BF01 = 3.6); under the shorter window the result was indeterminate (BF10 = 1.03).

**Supplementary Table S2. Buprenorphine adherence under two definitions.** Participants adherent / analyzed in each arm; difference is 30 mg minus 1 mg in percentage points. BF_10_ is the Bayes factor for a higher adherence rate with 30 mg than with 1 mg and BF_01_ is its inverse (evidence that 30 mg does not increase adherence), under the same model and prior as the primary analysis. Missing urine toxicology or TLFB data counted as not adherent. The first row is the definition reported in the main text. The median percentage of TLFB days with buprenorphine from day 1 to week 8 was 98% in both arms.

| Definition | 1 mg | 30 mg | Difference | BF_10_ | BF_01_ |
| --- | --- | --- | --- | --- | --- |
| Per protocol: day 1 to week 8, buprenorphine-positive urine at every visit and buprenorphine every day per TLFB | 3/9 (33%) | 2/11 (18%) | −15 | 0.28 | 3.6 |
| Week 5 to week 8, buprenorphine-positive urine at every visit and buprenorphine every day per TLFB | 5/9 (56%) | 8/11 (73%) | +17 | 1.03 | 1.0 |

### TLFB and urine toxicology

Self-reported use was lower than the urine results indicate. Of the 13 participants with at least one opioid-positive urine after dosing, 10 reported any opioid use on the TLFB, and most reported use on a smaller share of days than the share of urines that were positive. The TLFB days of use should therefore be read as a lower bound.

At the visit level, 26 of 49 opioid-positive urines (53%; 95% CI 32% to 76%, resampling participants) had no TLFB-reported opioid use in the preceding 3 days, 13 of 25 (52%) in the 1 mg arm and 13 of 24 (54%) in the 30 mg arm. This was widespread: 12 of the 13 participants with an opioid-positive urine had at least one such urine, and 4 had no reported use before any of their positive urines.

**Supplementary Table S4. Opioid-positive urines with no TLFB-reported opioid use, by length of look-back.** Opioid-positive urines after dosing with no opioid use recorded on the TLFB in the days leading up to the visit. The window is the stated number of days before the visit plus the day of the visit. Confidence intervals come from resampling participants.

| Look-back (days before the visit) | Positive urines | No use reported, n (%; 95% CI) |
| --- | --- | --- |
| 2 | 49 | 30 (61%; 40% to 83%) |
| 3 | 49 | 26 (53%; 32% to 76%) |
| 5 | 49 | 21 (43%; 25% to 63%) |
| 7 | 49 | 19 (39%; 22% to 60%) |

### Secondary outcomes

**Supplementary Table S5. Secondary outcomes: average difference between arms through week 8.** Baseline-adjusted difference between arms (30 mg minus 1 mg) averaged over the post-dose visits through week 8. d is the difference divided by the pre-dose standard deviation; negative values favor 30 mg for OCS and PSQI (lower is better) and positive values favor 30 mg for WHOQOL-BREF. Holm p adjusts across the six outcomes.

| Outcome | n (1 mg / 30 mg) | Difference (95% CI) | d (95% CI) | p | Holm p |
| --- | --- | --- | --- | --- | --- |
| OCS (craving) | 7 / 11 | -1.65 (-3.60 to 0.29) | -0.64 (-1.39 to 0.11) | 0.091 | 0.363 |
| PSQI global | 7 / 11 | -3.29 (-5.85 to -0.73) | -0.82 (-1.46 to -0.18) | 0.015 | 0.092 |
| WHOQOL-BREF: Physical health | 7 / 11 | 0.11 (-0.35 to 0.58) | 0.16 (-0.50 to 0.82) | 0.610 | 1.000 |
| WHOQOL-BREF: Psychological | 7 / 11 | 0.21 (-0.08 to 0.50) | 0.28 (-0.11 to 0.67) | 0.145 | 0.434 |
| WHOQOL-BREF: Social relationships | 7 / 11 | 0.04 (-0.43 to 0.51) | 0.05 (-0.54 to 0.64) | 0.848 | 1.000 |
| WHOQOL-BREF: Environment | 7 / 11 | 0.42 (0.04 to 0.80) | 0.65 (0.06 to 1.25) | 0.033 | 0.165 |

**Supplementary Table S6. Secondary outcomes: difference between arms at each visit through week 8.** Baseline-adjusted difference between arms (30 mg minus 1 mg) at each visit. p-values are not adjusted for multiple visits or outcomes.

| Outcome | Visit | Difference (95% CI) | d (95% CI) | p |
| --- | --- | --- | --- | --- |
| OCS (craving) | W1 | -0.47 (-2.91 to 1.96) | -0.18 (-1.13 to 0.76) | 0.695 |
| OCS (craving) | W2 | -0.74 (-3.18 to 1.70) | -0.29 (-1.23 to 0.66) | 0.541 |
| OCS (craving) | W4 | -2.04 (-4.44 to 0.37) | -0.79 (-1.72 to 0.14) | 0.094 |
| OCS (craving) | W6 | -2.36 (-4.70 to -0.03) | -0.91 (-1.82 to -0.01) | 0.048 |
| OCS (craving) | W8 | -2.34 (-4.70 to 0.01) | -0.91 (-1.82 to 0.01) | 0.051 |
| PSQI global | W4 | -4.88 (-7.76 to -1.99) | -1.22 (-1.94 to -0.50) | 0.002 |
| PSQI global | W6 | -2.22 (-5.03 to 0.58) | -0.56 (-1.25 to 0.14) | 0.114 |
| PSQI global | W8 | -3.00 (-5.83 to -0.17) | -0.75 (-1.45 to -0.04) | 0.039 |
| WHOQOL-BREF: Physical health | W1 | -0.06 (-0.58 to 0.46) | -0.09 (-0.82 to 0.65) | 0.811 |
| WHOQOL-BREF: Physical health | W2 | 0.41 (-0.12 to 0.94) | 0.58 (-0.17 to 1.33) | 0.123 |
| WHOQOL-BREF: Physical health | W4 | 0.07 (-0.45 to 0.60) | 0.10 (-0.64 to 0.85) | 0.774 |
| WHOQOL-BREF: Physical health | W6 | 0.13 (-0.39 to 0.64) | 0.18 (-0.54 to 0.90) | 0.615 |
| WHOQOL-BREF: Physical health | W8 | 0.04 (-0.48 to 0.55) | 0.05 (-0.68 to 0.78) | 0.885 |
| WHOQOL-BREF: Psychological | W1 | -0.09 (-0.47 to 0.30) | -0.12 (-0.64 to 0.40) | 0.647 |
| WHOQOL-BREF: Psychological | W2 | 0.21 (-0.18 to 0.61) | 0.29 (-0.24 to 0.82) | 0.281 |
| WHOQOL-BREF: Psychological | W4 | 0.32 (-0.07 to 0.71) | 0.43 (-0.09 to 0.95) | 0.104 |
| WHOQOL-BREF: Psychological | W6 | 0.31 (-0.06 to 0.68) | 0.42 (-0.08 to 0.92) | 0.096 |
| WHOQOL-BREF: Psychological | W8 | 0.26 (-0.11 to 0.64) | 0.36 (-0.15 to 0.87) | 0.165 |
| WHOQOL-BREF: Social relationships | W1 | 0.25 (-0.33 to 0.82) | 0.31 (-0.41 to 1.04) | 0.389 |
| WHOQOL-BREF: Social relationships | W2 | -0.32 (-0.91 to 0.26) | -0.41 (-1.14 to 0.33) | 0.270 |
| WHOQOL-BREF: Social relationships | W4 | -0.18 (-0.76 to 0.40) | -0.22 (-0.95 to 0.51) | 0.541 |
| WHOQOL-BREF: Social relationships | W6 | 0.13 (-0.43 to 0.69) | 0.16 (-0.55 to 0.86) | 0.650 |
| WHOQOL-BREF: Social relationships | W8 | 0.31 (-0.25 to 0.88) | 0.40 (-0.32 to 1.11) | 0.268 |
| WHOQOL-BREF: Environment | W1 | 0.19 (-0.27 to 0.66) | 0.30 (-0.43 to 1.02) | 0.408 |
| WHOQOL-BREF: Environment | W2 | 0.33 (-0.14 to 0.80) | 0.51 (-0.22 to 1.25) | 0.166 |
| WHOQOL-BREF: Environment | W4 | 0.54 (0.07 to 1.01) | 0.85 (0.12 to 1.58) | 0.024 |
| WHOQOL-BREF: Environment | W6 | 0.54 (0.09 to 0.99) | 0.85 (0.14 to 1.55) | 0.020 |
| WHOQOL-BREF: Environment | W8 | 0.46 (0.01 to 0.92) | 0.72 (0.01 to 1.44) | 0.047 |

**Supplementary Table S7. Abstinence from other substances.** Participants with any timeline followback (TLFB) use of the substance. Abstinent = no use on the TLFB in the 3 weeks before week 8, and negative urine drug screens at weeks 6 and 8 where a test was available (cocaine, benzodiazepines), with missing data counted as not abstinent, as for the primary outcome. Difference is 30 mg minus 1 mg in percentage points with an 89% credible interval (CrI). BF10 is the Bayes factor for a higher abstinence rate with 30 mg, using the primary model and prior; BF01 is its inverse, the Bayes factor for no difference over a higher rate with 30 mg. Values of BF10 below 1 mean the data do not favor 30 mg, not that the arms are equal. Nicotine includes cigarettes and vaping. The sedatives row has only 4 users and is shown for completeness.

| Substance | 1 mg, abstinent/users | 30 mg, abstinent/users | Difference, pp [89% CrI] | P(difference > 0) | BF10 | BF01 |
| --- | --- | --- | --- | --- | --- | --- |
| Cocaine | 2/7 | 3/5 | 24 [−13, 61] | 84% | 1.69 | 0.59 |
| Alcohol | 3/7 | 3/8 | −4 [−39, 29] | 42% | 0.48 | 2.10 |
| Cannabis | 1/8 | 0/9 | −9 [−32, 13] | 25% | 0.24 | 4.21 |
| Nicotine (cigarettes or vape) | 0/8 | 0/9 | −1 [−21, 19] | 47% | 0.30 | 3.30 |
| Sedatives (benzodiazepines) | 0/1 | 1/3 | 6 [−44, 53] | 58% | 0.90 | 1.11 |

**Supplementary Table S8. Days of use, negative urines and cigarettes per day for other substances.** Median (IQR) and mean difference among participants with any timeline followback (TLFB) use of the substance, over the post-dose period from the day after dosing through week 8. Days of use are per 30 days, with missing or unanswered TLFB days presumed use, as for opioids. Negative urines are out of 6 (day 1 and weeks 1, 2, 4, 6 and 8); a missing urine is not counted as negative. Heavy drinking days are drinking days with at least 4 (women) or 5 (men) drinks, per 30 days. Cigarettes per day are for cigarette smokers; vaping is not counted. Mean differences are 30 mg minus 1 mg, with 95% CIs from a percentile bootstrap of participants (10,000 resamples). Sedatives had only 1 and 3 users, too few to compare.

| Substance | Outcome | 1 mg | 30 mg | Mean difference [95% bootstrap CI] |
| --- | --- | --- | --- | --- |
| Cocaine | Days of use per 30 | 2.7 (0.5 to 4.9), n = 7 | 1.5 (1.0 to 9.8), n = 5 | 1.2 [−3.6, 5.9] |
| Cocaine | Negative urines, out of 6 | 1.0 (0.0 to 4.5), n = 7 | 4.0 (1.0 to 4.0), n = 5 | 0.7 [−2.0, 3.4] |
| Cannabis | Days of use per 30 | 3.8 (0.5 to 23.2), n = 8 | 16.7 (14.5 to 29.5), n = 9 | 8.5 [−2.5, 18.7] |
| Alcohol | Days of use per 30 | 1.6 (0.0 to 4.0), n = 7 | 2.1 (0.5 to 6.8), n = 8 | −0.9 [−10.2, 6.2] |
| Alcohol | Heavy drinking days per 30 | 0.0 (0.0 to 0.3), n = 7 | 0.0 (0.0 to 0.9), n = 8 | 0.3 [−1.4, 2.0] |
| Nicotine | Days of use per 30 (cigarettes or vape) | 29.7 (28.9 to 30.0), n = 8 | 30.0 (29.5 to 30.0), n = 9 | −3.1 [−9.8, 0.6] |
| Nicotine | Cigarettes per day (cigarette smokers) | 6.0 (1.0 to 6.6), n = 7 | 6.1 (4.4 to 7.7), n = 6 | 2.2 [−2.4, 7.0] |
| Sedatives | Days of use and negative urines | n = 1 | n = 3 | NA |

### Expectancy

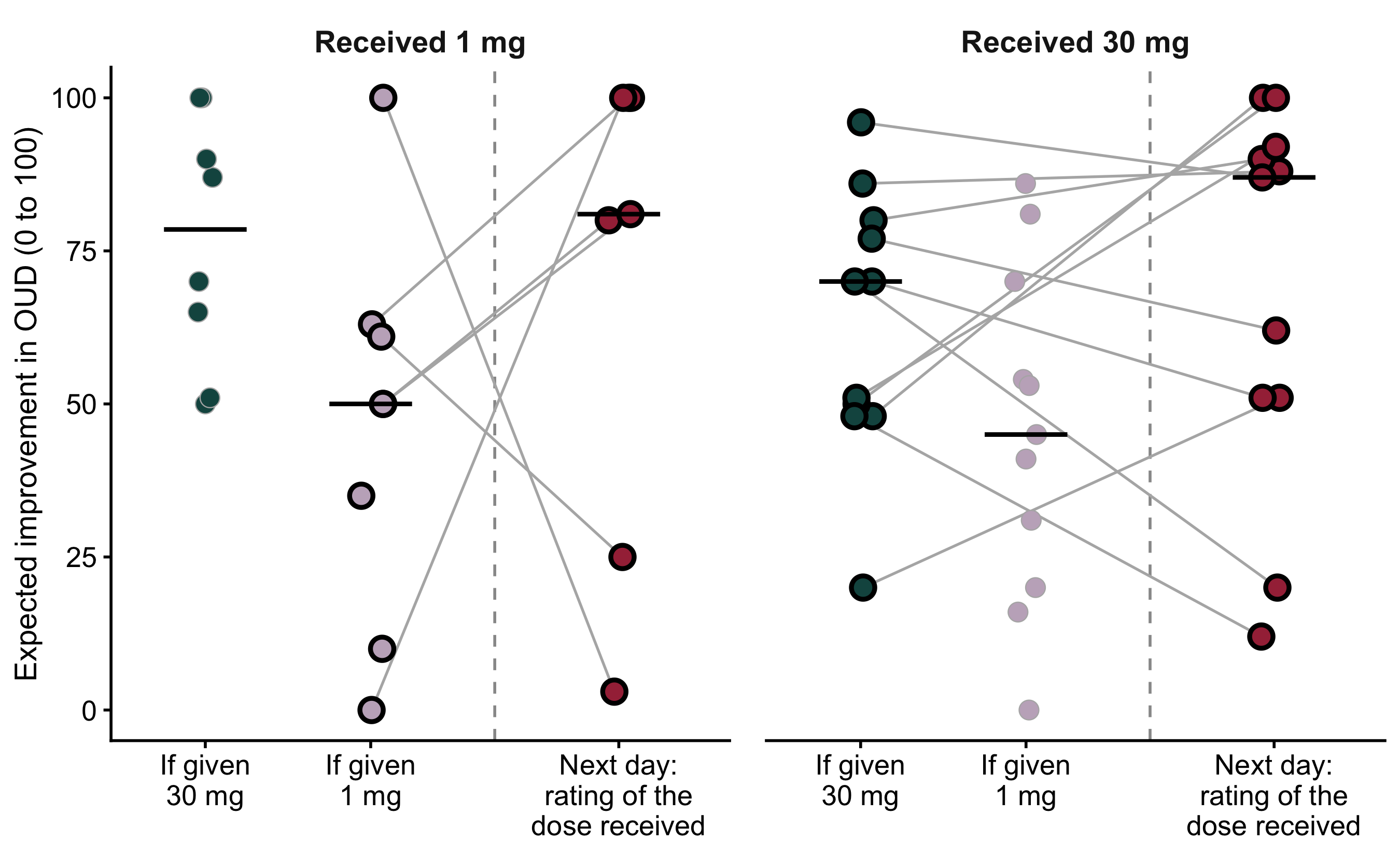

**Supplementary Figure S4. Expected improvement by assigned arm.** Expected improvement in opioid use disorder (0 to 100 visual analog scale). Dots are individual participants, and a line joins each person’s rating for the dose they received to their next-day rating; bars are medians. Dots with a black outline are the ratings for the dose the participant actually received. Baseline ratings are for a high dose and for a low dose of psilocybin, rated before dosing; the next-day rating is for the intervention actually received.

### Adverse events

**Supplementary Table S9. Adverse events with onset on or after dosing, by system organ class and term.** n (%) of participants. Only events that began on or after the dosing session are included (treatment-emergent); events before dosing are not. A participant is counted once per term however many times it occurred, so repeated events in the same person (for example more than one overdose) appear as one participant; serious events are listed individually in Supplementary Table S10. Terms are MedDRA preferred terms grouped by primary system organ class; a system organ class row counts participants with any event in that class, and classes are ordered by frequency.

|  | Psilocybin 1 mg (N = 9) | Psilocybin 30 mg (N = 11) |
| --- | --- | --- |
| **Any adverse event** | 8 (89%) | 10 (91%) |
| **General disorders and administration site conditions** | 5 (56%) | 7 (64%) |
| Feeling of relaxation | 4 (44%) | 5 (45%) |
| Feeling abnormal | 0 (0%) | 3 (27%) |
| Chest pain | 1 (11%) | 0 (0%) |
| **Psychiatric disorders** | 3 (33%) | 9 (82%) |
| Vivid imagery | 1 (11%) | 3 (27%) |
| Anxiety | 0 (0%) | 3 (27%) |
| Confusional state | 0 (0%) | 3 (27%) |
| Insomnia | 1 (11%) | 2 (18%) |
| Thinking abnormal | 0 (0%) | 3 (27%) |
| Euphoric mood | 0 (0%) | 2 (18%) |
| Abnormal dreams | 1 (11%) | 0 (0%) |
| Disorientation | 0 (0%) | 1 (9%) |
| Dysphoria | 0 (0%) | 1 (9%) |
| Fear | 0 (0%) | 1 (9%) |
| Feelings of worthlessness | 0 (0%) | 1 (9%) |
| Hypomania | 0 (0%) | 1 (9%) |
| Nightmare | 1 (11%) | 0 (0%) |
| Paranoia | 0 (0%) | 1 (9%) |
| Restlessness | 0 (0%) | 1 (9%) |
| Somnambulism | 0 (0%) | 1 (9%) |
| **Nervous system disorders** | 5 (56%) | 5 (45%) |
| Somnolence | 2 (22%) | 3 (27%) |
| Headache | 0 (0%) | 3 (27%) |
| Amputation stump pain | 1 (11%) | 0 (0%) |
| Dizziness | 0 (0%) | 1 (9%) |
| Dreamy state | 1 (11%) | 0 (0%) |
| Myoclonus | 1 (11%) | 0 (0%) |
| Neuralgia | 1 (11%) | 0 (0%) |
| **Infections and infestations** | 6 (67%) | 2 (18%) |
| Nasopharyngitis | 3 (33%) | 1 (9%) |
| Cellulitis | 1 (11%) | 1 (9%) |
| Covid-19 | 1 (11%) | 0 (0%) |
| Hepatitis c | 1 (11%) | 0 (0%) |
| Pneumonia | 0 (0%) | 1 (9%) |
| Upper respiratory tract infection | 1 (11%) | 0 (0%) |
| **Eye disorders** | 1 (11%) | 5 (45%) |
| Visual distortion | 1 (11%) | 4 (36%) |
| Photophobia | 0 (0%) | 1 (9%) |
| Vision blurred | 0 (0%) | 1 (9%) |
| **Social circumstances** | 1 (11%) | 5 (45%) |
| Incarceration | 1 (11%) | 4 (36%) |
| Partner stress | 0 (0%) | 1 (9%) |
| Patient dissatisfaction with treatment | 0 (0%) | 1 (9%) |
| **Injury, poisoning and procedural complications** | 2 (22%) | 3 (27%) |
| Metal poisoning | 0 (0%) | 1 (9%) |
| Overdose | 1 (11%) | 0 (0%) |
| Rib fracture | 0 (0%) | 1 (9%) |
| Road traffic accident | 0 (0%) | 1 (9%) |
| Thermal burn | 1 (11%) | 0 (0%) |
| **Gastrointestinal disorders** | 2 (22%) | 2 (18%) |
| Abdominal pain | 0 (0%) | 2 (18%) |
| Gastritis | 0 (0%) | 1 (9%) |
| Nausea | 1 (11%) | 0 (0%) |
| Toothache | 1 (11%) | 0 (0%) |
| **Musculoskeletal and connective tissue disorders** | 1 (11%) | 2 (18%) |
| Back pain | 1 (11%) | 1 (9%) |
| Neck pain | 0 (0%) | 1 (9%) |
| **Blood and lymphatic system disorders** | 1 (11%) | 0 (0%) |
| Anaemia | 1 (11%) | 0 (0%) |
| **Cardiac disorders** | 0 (0%) | 1 (9%) |
| Bradycardia | 0 (0%) | 1 (9%) |
| **Neoplasms benign, malignant and unspecified (incl cysts and polyps)** | 0 (0%) | 1 (9%) |
| Breast cancer recurrent | 0 (0%) | 1 (9%) |
| **Respiratory, thoracic and mediastinal disorders** | 0 (0%) | 1 (9%) |
| Dyspnoea | 0 (0%) | 1 (9%) |
| **Surgical and medical procedures** | 0 (0%) | 1 (9%) |
| Tooth extraction | 0 (0%) | 1 (9%) |
| **Vascular disorders** | 0 (0%) | 1 (9%) |
| Hot flush | 0 (0%) | 1 (9%) |

**Supplementary Table S10. Serious adverse events and other clinically notable events.** Listed regardless of frequency and of timing relative to dosing.

| ID | Arm | Term | Onset | Intensity | Relatedness | Outcome | Listed because |
| --- | --- | --- | --- | --- | --- | --- | --- |
| 21 | Psilocybin 1 mg | Overdose | 28 d before dosing | Severe | Unrelated | Resolved | Serious |
| 21 | Psilocybin 1 mg | Overdose | 354 d after dosing | Severe | Unrelated | Resolved | Serious |
| 24 | Psilocybin 30 mg | Hypomania | 74 d after dosing | Moderate | Unrelated | Resolved | Clinically notable |
| 28 | Not dosed | Herpes zoster |  | Severe | Unrelated | Unknown | Serious |
| 29 | Psilocybin 1 mg | Abscess | 19 d before dosing | Severe | Unrelated | Resolved | Serious |
| 29 | Psilocybin 1 mg | Cellulitis | 29 d after dosing | Severe | Unrelated | Resolved | Serious |
| 29 | Psilocybin 1 mg | Cellulitis | 56 d after dosing | Severe | Unrelated | Resolved | Serious |
| 29 | Psilocybin 1 mg | Cellulitis | 69 d after dosing | Severe | Unrelated | Resolved | Serious |
| 31 | Psilocybin 30 mg | Paranoia | 0 d after dosing | Moderate | Probable | Resolved | Clinically notable |
| 40 | Psilocybin 30 mg | Overdose | 48 d before dosing | Severe | Unrelated | Resolved | Serious |
| 40 | Psilocybin 30 mg | Gastritis | 293 d after dosing | Severe | Unrelated | Unknown | Serious |
| 119 | Not dosed | Mandible fracture secondary to syncope |  | Severe | Unrelated | Unknown | Serious |

#### Suicidal ideation

One participant (P19, 30 mg) endorsed new suicidal ideation at the 6-month and 12-month follow-up visits after reporting none at earlier assessments. At both visits the ideation was passive-to-active thoughts of using pills as a way out during periods of stress (C-SSRS ideation type 3: active ideation with a method, without intent or plan), described as fleeting and occurring once or twice in the preceding interval. The participant denied intent, plan, preparatory behavior, aborted or interrupted attempts, actual attempts and non-suicidal self-injury at either visit. No other participants experienced increased suicidal ideation.

#### Hypomania

One participant (P24, 30 mg) developed hypomania 74 days after psilocybin 30 mg, similar to 15 to 20 prior hypomanic episodes (4 to 5 hours of sleep, quickened thoughts, irritability and increased work). The participant subsequently reported a prior diagnosis of bipolar II disorder but said they had intentionally concealed it, understanding that it might be exclusionary. The episode was treated with risperidone 0.5 mg with good effect, and the participant was referred for further care. Notably, the participant did not develop any hypomanic symptoms immediately after the dose.

#### Supportive touch

During the dosing sessions, supportive touch to the hand or shoulder was used in only one session, at the request of the participant.

### Sensitivity to baseline imbalance

**Supplementary Table S11. Sensitivity of the primary abstinence difference to baseline imbalance.** Cocaine use disorder and prior incarceration were more common with 1 mg (Table 1). The primary model (a separate Normal(0, 1.5) logit for each group) was refit with a term for each characteristic (Normal(0, 1) prior), and the difference (30 mg minus 1 mg) was standardized to the observed distribution of the characteristics. The unadjusted row is this model without covariates (primary analysis: 36, 9 to 63). With 7 abstinent participants these estimates are imprecise.

| Model | Difference, percentage points (89% CrI) | P(difference > 0) |
| --- | --- | --- |
| Unadjusted | 36 (7 to 63) | 0.97 |
| + Cocaine use disorder | 35 (8 to 62) | 0.97 |
| + Incarceration | 32 (5 to 60) | 0.96 |
| + Both | 32 (4 to 59) | 0.96 |
